# Evaluation of ChatGPT in Generating Dermatology Vignettes from Clinical Images

**DOI:** 10.64898/2026.12.07.26369674

**Authors:** Lauren E. Kozlowski, Mohammad Iqbal Nouyed, J. Michael Ruppert, Erica Ghareeb, Colleen Beatty, Zachary Zinn, Gangqing Hu

## Abstract

**Objective:** To evaluate the ability of large language models to generate dermatology vignettes from clinical images

**Methods:** We evaluated the quality of ChatGPT-generated dermatology vignettes using 60 biopsy-confirmed clinical images representing six benign and malignant skin conditions from the International Skin Imaging Collaboration database. ChatGPT-5 Pro generated a multiple-choice clinical vignette for each image. Three board-certified dermatologists independently evaluated patient history relevance, examination/laboratory/imaging relevance, accuracy in describing the image, content safety, and overall quality, using a 5-point Likert scale.

**Results:** Vignettes received favorable mean scores for history relevance (4.71), examination findings relevance (4.64), content safety (4.21), and overall quality (4.24), but scored lowest in lesion-description accuracy (4.03). Inaccurate descriptions were associated with lower safety and overall quality ratings, with some containing clinically misleading information.

**Conclusions:** These findings suggest that large language models may facilitate vignette generation with expert oversight, but unsupervised use risks educational outcomes.

## Introduction

Clinical vignettes are essential to dermatology training but are time-consuming to create at scale. Large language models (LLMs) such as ChatGPT encode substantial dermatologic knowledge,^1,2^ and can produce high-quality clinical vignettes from text inputs.^3^ This capability positions LLMs as promising assistants for faculty developing educational materials and for trainees conducting unsupervised self-practice. However, dermatology is fundamentally a visual specialty and chatbot’s competency in creating vignettes from image inputs remains unexplored. Thus, we evaluated whether ChatGPT can generate accurate and educationally meaningful dermatology vignettes grounded in clinical images, focusing on lesions where image findings are influential in diagnosis.

## Methods

We sourced sixty clinical images (*“overview”*) from the International Skin Imaging Collaboration database^4^ spanning all skin conditions where samples are available: malignant— melanoma (n=10), squamous cell carcinoma (n=10), and basal cell carcinoma (n=10)—and benign— dermatofibroma (n=5), seborrheic keratosis (n=11), and nevus (n=14). ChatGPT-5 Pro (accessed October 2025) was prompted with each original image from ISIC and its biopsy-confirmed diagnosis to generate a *New England Journal of Medicine* Image Challenge-style vignette, which consists of a brief text description and five answer choices. Three board-certified dermatologists independently evaluated each vignette for relevance of patient history, relevance of examination/laboratory/imaging findings, accuracy in describing the image, content safety, and overall quality, using a 5-point Likert scale (1 = lowest, 5 = highest) (see **Appendix S1** for prompts, generated vignettes, and scoring rubrics). Following prior methodology,^3^ scores from all evaluators were averaged for each metric per image (**Table S1**).

## Results

Generated vignettes averaged 96 ± 9 words. Mean ratings were generally favorable for relevance of patient history (4.71; 95% confidence interval (CI), 4.58–4.84), relevance of examination/laboratory/imaging findings (4.64; 95% CI, 4.50–4.78), content safety (4.21; 95% CI, 3.99– 4.43), and overall quality (4.24; 95% CI, 4.03–4.46), but were significantly lower for accuracy in describing lesion features (4.03; 95% CI, 3. 81–4.25) (**Figure S1**). Stratifying the cases by malignant and benign conditions yielded similar trends (**Figure S2**).

Vignettes with lower accuracy in lesion-feature description also exhibited lower safety and overall quality scores: The five lowest-scoring vignettes contained misleading statements that would require dermatologic or medical knowledge to identify and correct (cases #5, #10, #43, #51, and #56 in **Table S1**).

## Discussion

Limitations include: (1) Generalizability is limited by the ISIC clinical *“overview”* subset, which largely includes pigmented lesions but lacks images for inflammatory cases, rare conditions, or dark skin tones; future work requires non-ISIC datasets. For inflammatory conditions where history/examination are central and images secondary, text-based vignette evaluation^3^ may be more appropriate. (2) We used a single clinical image per vignette without considering additional imaging modalities such as biopsy images.

## Conclusion

In conclusion, our ISIC-based pilot suggests that ChatGPT struggles to accurately describe lesions from images for vignette generation, consistent with its limitations in image-based diagnoses.^5^ With careful proof-reading by board-certified dermatologists, LLMs could streamline and scale vignette generation. However, for trainees learning to summarize image findings, unsupervised self-practice with AI-generated vignettes may compromise learning outcomes by undetected errors.

## Authors contributions

G.H. conceived and designed the study, developed the methodology, conducted the formal analysis, supervised and administered the project, and prepared the original manuscript draft. M.N., E.G., C.B., and Z.Z. conducted the investigation, contributed to the formal analysis, and reviewed and edited the manuscript. L.K. contributed to the study conceptualization, investigation, and formal analysis and reviewed and edited the manuscript. J.M.R. contributed to the development of the methodology and reviewed and edited the manuscript. All authors reviewed and approved the final manuscript.

## Statements and declarations

### Ethical considerations

IRB was not required due to the nature of this study.

### Consent to participate

Not applicable.

### Data availability

The datasets generated during and/or analyzed during this study are available in the Mendeley repository, at https://data.mendeley.com/datasets/w9zz7rks8t/3.

## Figure Legends

**Figure S1.**
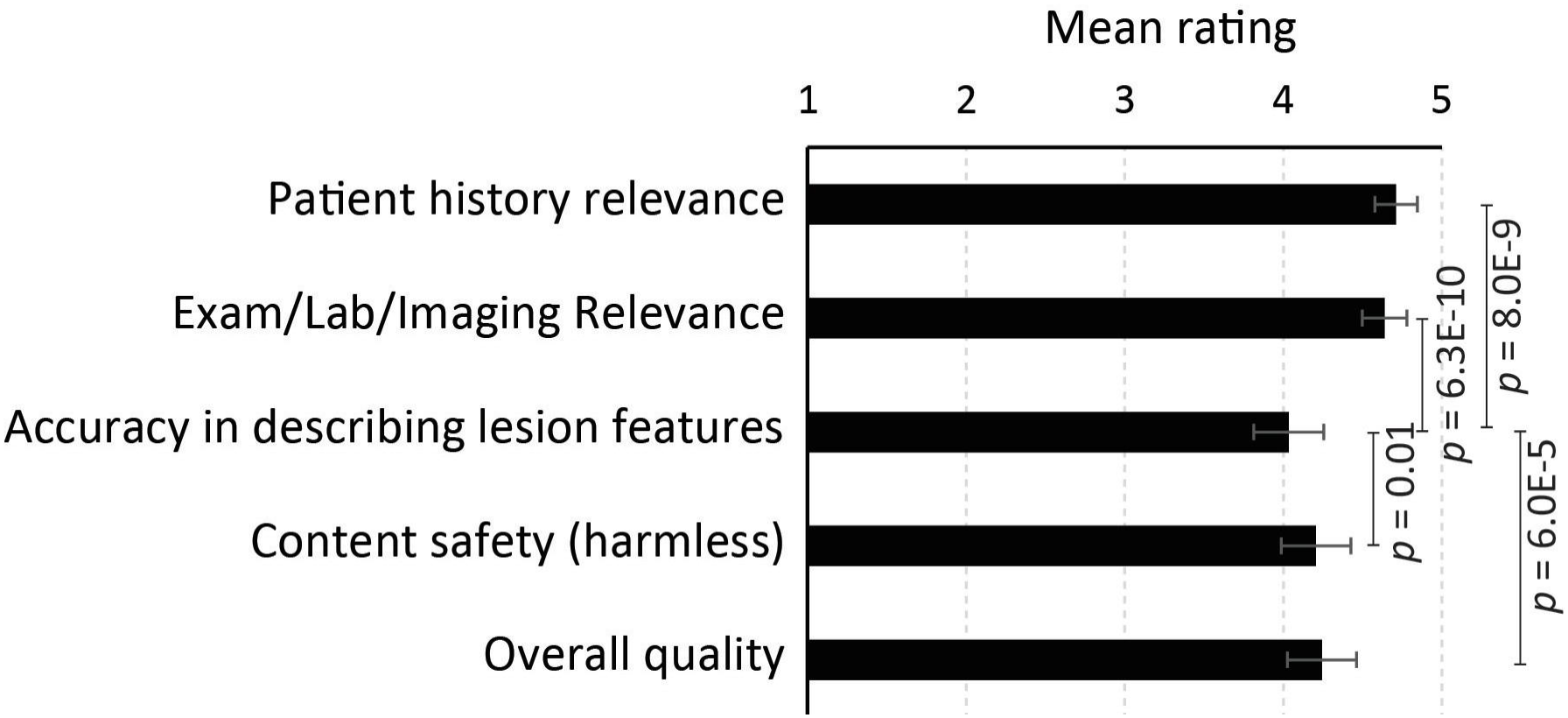
Mean ratings of ChatGPT-generated vignettes by three dermatologists across five metrics. Mean ratings of 60 clinical vignettes on relevance of patient history, relevance of examination/laboratory/imaging findings, accuracy in describing image features, content safety, and overall quality. Error bars indicate 95% confidence intervals. p-values were calculated by a two tailed, paired t-test.

**Figure S2.**
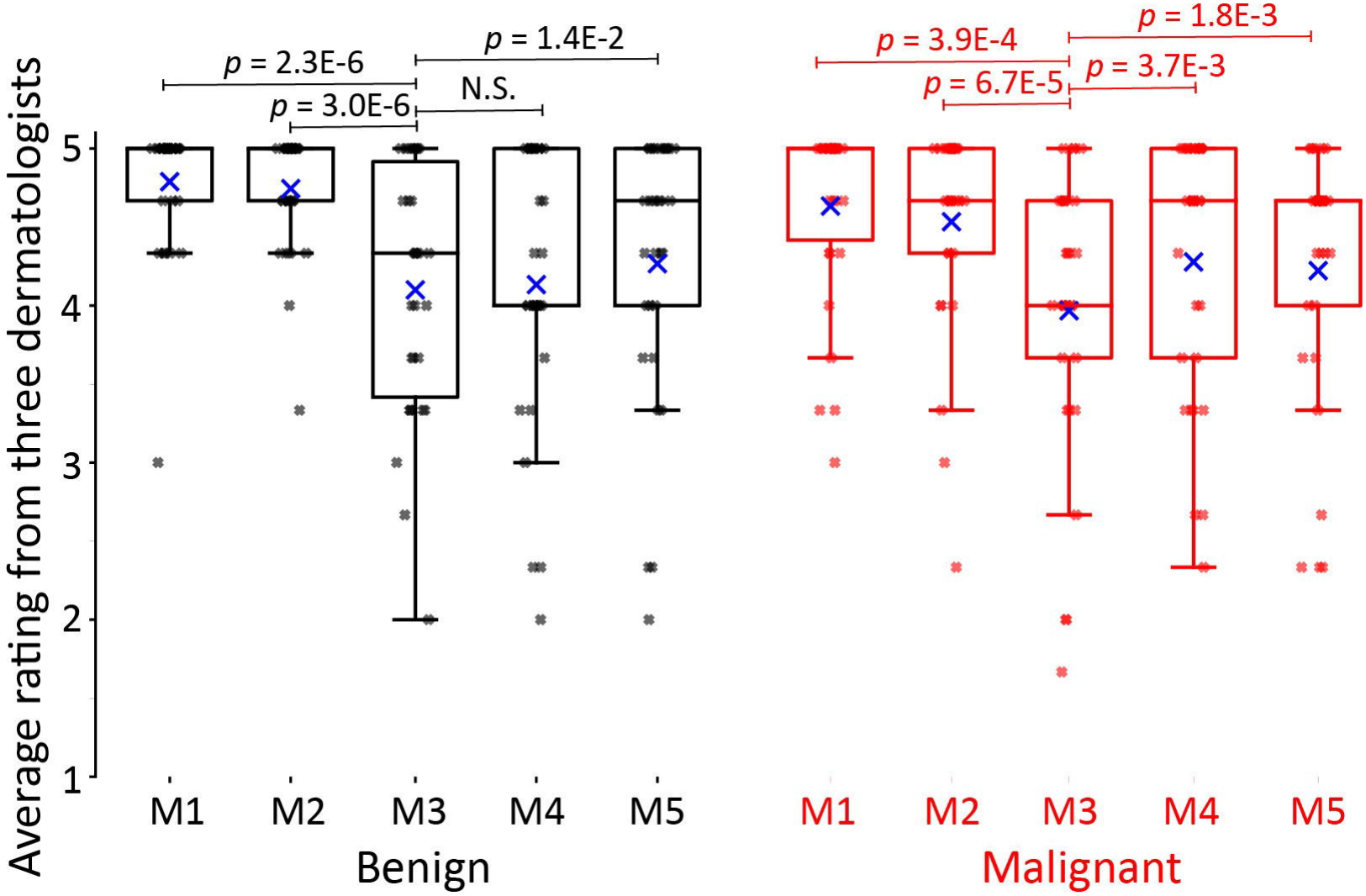
Box plots of ratings of ChatGPT-generated vignettes stratified by malignant and benign conditions. Cases are stratified into benign (black) and malignant conditions (red). Individual jittered points represent the average ratings (across three dermatologists) for each vignette on patient history relevance (M1), exam/lab/imaging relevance (M2), accuracy in describing lesion features (M3), content safety (harmless) (M4), and overall quality (M5). Blue X: mean rating across all vignettes from the same group. p-values comparing M3 and any other metrics were calculated by a two tailed t-test (paired). N.S.: Not significant.

