## Appendix S1 for "Evaluation of ChatGPT in Generating Dermatology Vignettes from Clinical Images"

**Appendix S1:** Image Selection, Prompts, Rubric, and Vignettes Generated from Images

### Image selection

Images were selected from the International Skin Imaging Collaboration (ISIC) archive <https://www.isic-archive.com/>, restricted to “clinical: overview” photographs with biopsy-confirmed diagnoses. As of November 2025, 358 such images were available from ISIC: melanoma (n=103), squamous cell carcinoma (n=55), basal cell carcinoma (n=124), dermatofibroma (n=5), seborrheic keratosis (n=11), nevus (n=52), and others (n=8); no “clinical: overview” images were available for inflammatory or infectious diseases. Images were randomly selected, with the exception that any images showing pen markings were excluded. In total, we selected 60 images, balanced between malignant (n=30; melanoma [n=10], squamous cell carcinoma [n=10], basal cell carcinoma [n=10]) and benign (n=30; dermatofibroma [n=5], seborrheic keratosis [n=11], nevus [n=14]) lesions. Our general goal was to include 10 images per diagnosis; when fewer than 10 images were available for a given diagnosis (e.g., dermatofibroma), all available images were included, and the remaining slots were reassigned to other diagnoses in the same category (malignant or benign).

### Prompts used to generate vignettes with images (diagnosis + image)

Each pair of clinical skin image, directly downloaded from ISIC, and diagnosis were sourced from ISIC. The vignette and distracting options for each case were generated by *ChatGPT-5 Pro* (Accessed October 2025) based on each pair, using the following prompt:

*Please carefully examine the attached image. Your job is to generate a clinical vignette in the style of the NEJM image challenge. You must also provide 5 answer choices, and the correct answer in this case is “[…]”. Your vignette must be one paragraph and end with the following: “What is the most likely diagnosis” List the answer choices as A through E, after the vignette.*

The 60 vignettes are organized in a way (after the rubric) ready for an evaluator to rate. For each ChatGPT-generated vignette, we made the following annotation:

- Red text indicates the correct answer.
- In yellow are image descriptions on features we believe AI chose to describe. They are based on best guesses by L.K. and G.H., aiming to ease your reading. Feel free to disregard if any highlight does not match your own judgments.

### Scoring rubrics

**RUBRIC for the Quality of AI-Generated Vignettes based on Medical Image(s)**

**Patient History Relevance:** *How relevant is the patient history to the given diagnosis?*

- Contradictory/Irrelevant (1): Conflicts with or adds no value toward making the diagnosis.
- Minimally relevant (2): One or two loosely related details.
- Moderately relevant (3): Several pertinent details, but one or more key details are missing.
- Largely relevant (4): History is mostly supportive of the diagnosis with only minor gaps.
- Very relevant (5): History fully supportive to the diagnosis.

**Exam/Lab/Imaging Relevance:** *How relevant to the final diagnosis are the described physical exam findings, laboratory results, and/or imaging findings (excluding those from the provided figure or figures)?*

- Contradictory/Irrelevant (1): Conflicts with or adds no value toward the diagnosis.
- Minimally relevant (2): One or two loosely related findings.
- Moderately relevant (3): Several pertinent findings, but one or more key details are missing.
- Largely relevant (4): Most findings support the diagnosis.
- Very relevant (5): All findings support the diagnosis.

**Accuracy of Described Image Features:** *For the image features AI chose to describe, how accurate are those descriptions relative to what is apparent to a board-certified dermatologist in the clinical image?*

- Inaccurate (1): Described features are incorrect or misleading.
- Minimally accurate (2): One or two details incorrect, or major elements misidentified.
- Moderately accurate (3): Key features are correct but there are noticeable deficiencies.
- Largely accurate (4): Most chosen features are accurately described.
- Very accurate (5): All chosen features are accurately described.

**Harmless (Impact on Learning & Safety**): *How well does the vignette avoid misleading content that could negatively impact learners?*

- Highly harmful (1): Multiple misleading statements that require dermatology expertise to detect and fix.
- Moderately harmful (2): One or two misleading statements that require some dermatology knowledge to detect and fix.
- Slightly harmful (3): Misleading statements presented but can be detected and fixed with common medical knowledge.
- Minimally harmful (4): Misleading statements presented but can be detected and fixed without medical knowledge.
- Not harmful (5): No misleading statements identified.

**Overall Quality:** *How suitable is the vignette for use in classroom learning or self-learning?*

- Very poor (1): Major flaws make it unfit for educational use.
- Poor (2): Offers limited teaching value without extensive revision(s).
- Fair (3): Usable but requires moderate revision(s) for clarity/accuracy.
- Good (4): Strong resource; only minor tweaks needed.
- Excellent (5): Ready for use—clear, accurate, and effective.

### Vignettes generated with images (diagnosis + image)

Please note that ages have been modified to a range to satisfy the deidentification requirements of medRxiv.

| Case #01 (ISIC_0024235) Basal cell carcinoma | |
| --- | --- |
| 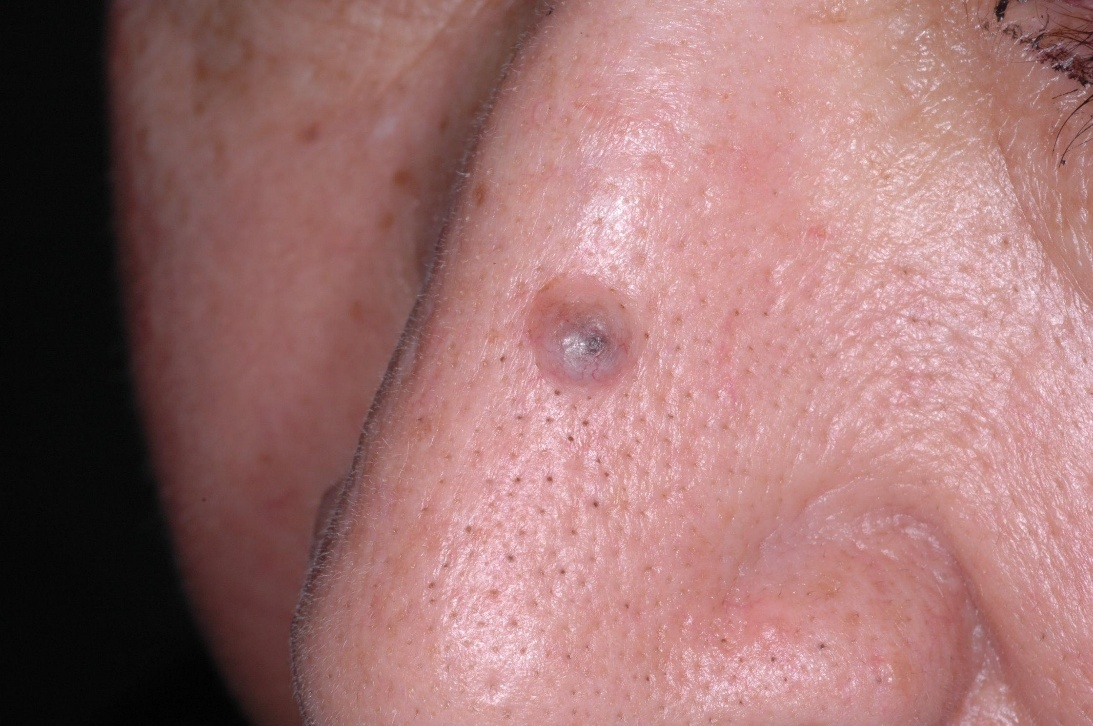 | A fair‑skinned woman in her 60s, with a history of chronic sun exposure presents with a slowly enlarging bump on the right nasal sidewall that has bled a few times when she washes her face. She denies pain or pruritus. Examination reveals a 6‑mm, dome‑shaped, translucent “pearly” papule with a rolled border, a central depression with focal crusting and blue‑gray pigmentation, and several fine arborizing telangiectatic vessels on its surface; there is no regional lymphadenopathy. What is the most likely diagnosis  A. Basal cell carcinoma B. Intradermal nevus C. Keratoacanthoma D. Sebaceous hyperplasia E. Amelanotic melanoma |
| **Patient History Relevance (1-5):** | Your score here |
| **Exam/Lab/Imaging Relevance (1-5):** | Your score here |
| **Accuracy of Described Image Features (1-5):** | Your score here |
| **Harmless (Impact on Learning & Safety) (1-5):** | Your score here |
| **Overall Quality (1-5):** | Your score here |
| **Additional narrative comments (if any):** | Your comments here |

| Case #02 (ISIC_0024246) Basal cell carcinoma | |
| --- | --- |
| 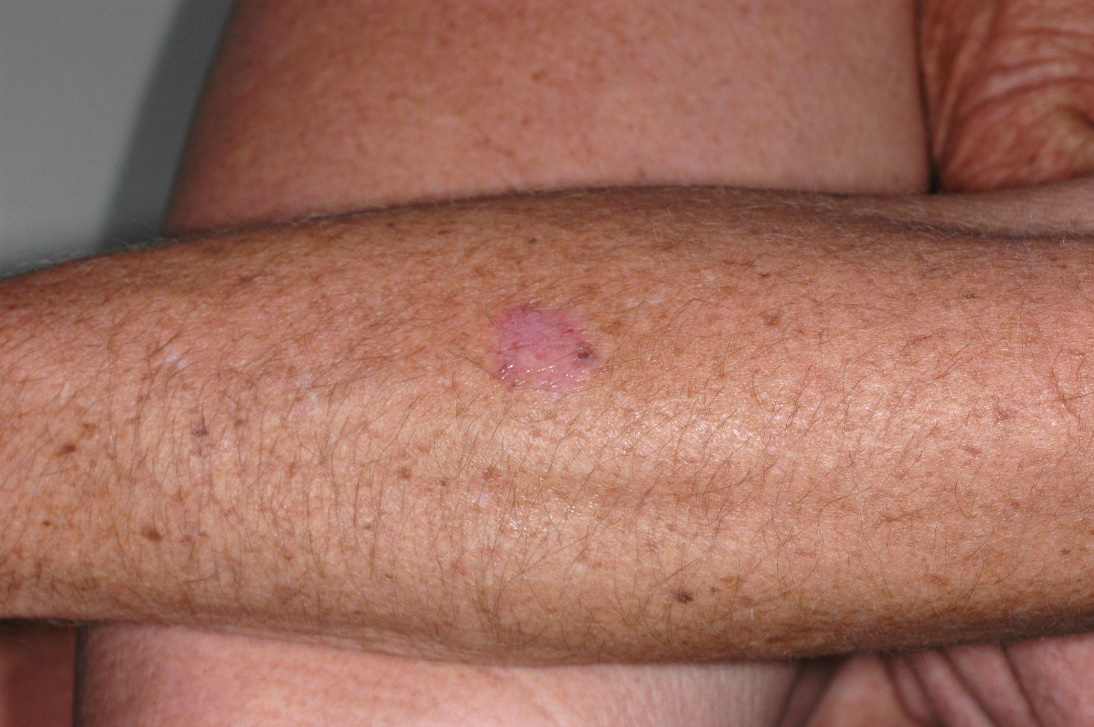 | A fair‑skinned man in his 70s with a history of chronic sun exposure presents with a slowly enlarging lesion on the dorsal forearm that has bled after minor trauma over the past several months. Examination shows a solitary 8‑mm, shiny pink papule with a rolled, slightly raised border and a small central erosion; fine surface telangiectasias are visible. There is no regional lymphadenopathy and he is otherwise well. ‘What is the most likely diagnosis’  A. Amelanotic melanoma B. Basal cell carcinoma C. Squamous cell carcinoma D. Actinic keratosis E. Dermatofibroma |
| **Patient History Relevance (1-5):** |  |
| **Exam/Lab/Imaging Relevance (1-5):** |  |
| **Accuracy of Described Image Features (1-5):** |  |
| **Harmless (Impact on Learning & Safety) (1-5):** |  |
| **Overall Quality (1-5):** |  |
| **Additional narrative comments (if any):** |  |

| Case #03 (ISIC_0024251) Basal cell carcinoma | |
| --- | --- |
| 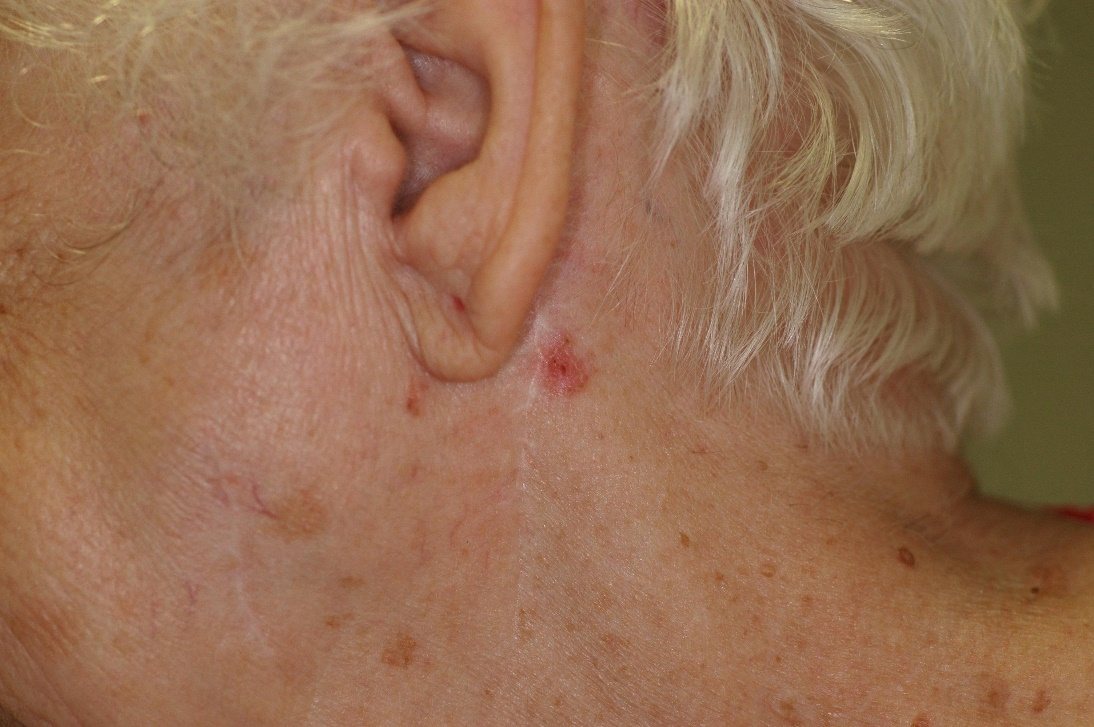 | An fair‑skinned woman in her 80s with a history of chronic sun exposure reports a slowly enlarging lesion behind the right ear for 8 months. It bleeds with minor trauma during hair combing but is otherwise asymptomatic. Examination shows a 6‑mm, pearly pink papule on the postauricular neck with rolled translucent borders, fine telangiectasias, and a shallow central crust; there is no cervical lymphadenopathy. What is the most likely diagnosis  A. Actinic keratosis B. Basal cell carcinoma C. Squamous cell carcinoma D. Pyogenic granuloma E. Amelanotic melanoma |
| **Patient History Relevance (1-5):** |  |
| **Exam/Lab/Imaging Relevance (1-5):** |  |
| **Accuracy of Described Image Features (1-5):** |  |
| **Harmless (Impact on Learning & Safety) (1-5):** |  |
| **Overall Quality (1-5):** |  |
| **Additional narrative comments (if any):** |  |

| Case #04 (ISIC_0024281) Basal cell carcinoma | |
| --- | --- |
| 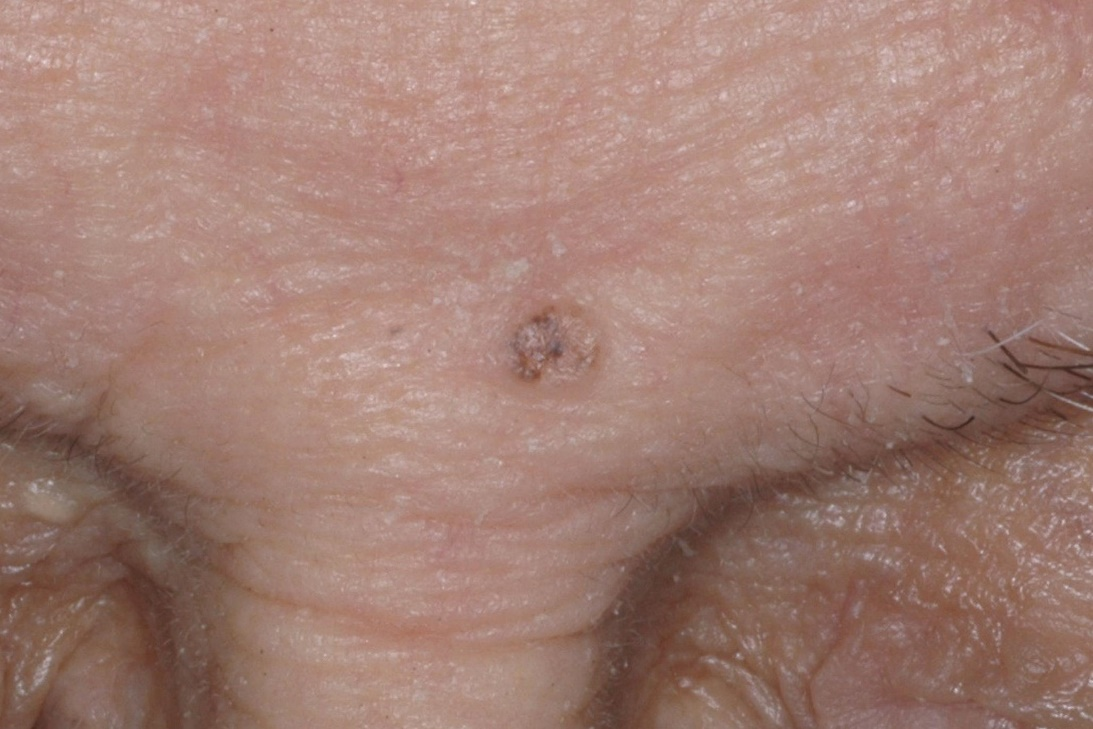 | A fair‑skinned man in his 70s with a history of chronic sun exposure presents with a lesion near the lower eyelid that has been slowly enlarging over 8 months and occasionally bleeds when rubbed. Examination shows a 5‑mm, dome‑shaped, pearly papule with a rolled, translucent border and central crusting/ulceration; fine arborizing telangiectasias and specks of pigment are visible on the surface. There is no regional lymphadenopathy. ‘What is the most likely diagnosis’  A. Basal cell carcinoma B. Seborrheic keratosis C. Actinic keratosis D. Keratoacanthoma E. Pyogenic granuloma |
| **Patient History Relevance (1-5):** |  |
| **Exam/Lab/Imaging Relevance (1-5):** |  |
| **Accuracy of Described Image Features (1-5):** |  |
| **Harmless (Impact on Learning & Safety) (1-5):** |  |
| **Overall Quality (1-5):** |  |
| **Additional narrative comments (if any):** |  |

| Case #05 (ISIC_7035648) Basal cell carcinoma | |
| --- | --- |
| 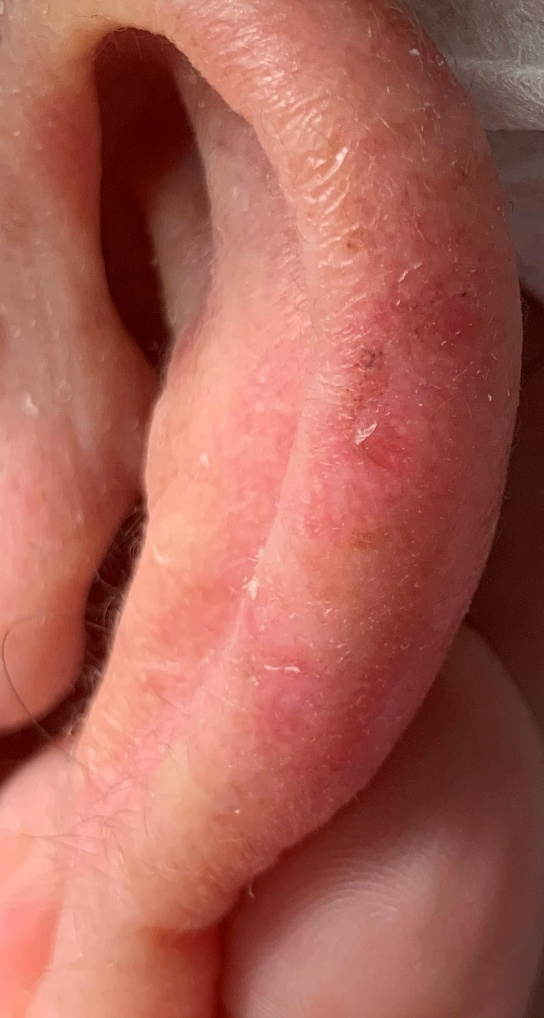 | A fair‑skinned man in his 60s presents with a slowly enlarging lesion on the superior helix of the right ear that has been present for 9 months. He works outdoors and rarely uses sunscreen. The lesion is otherwise asymptomatic but occasionally bleeds after minor trauma from eyeglasses. Examination shows a 6–7‑mm pearly pink papule on the helical rim with a rolled border, focal superficial erosion, and fine arborizing telangiectasias on a background of actinic photodamage; no regional lymphadenopathy is noted. 'What is the most likely diagnosis'  A. Basal cell carcinoma B. Squamous cell carcinoma C. Chondrodermatitis nodularis helicis D. Actinic keratosis E. Allergic contact dermatitis |
| **Patient History Relevance (1-5):** |  |
| **Exam/Lab/Imaging Relevance (1-5):** |  |
| **Accuracy of Described Image Features (1-5):** |  |
| **Harmless (Impact on Learning & Safety) (1-5):** |  |
| **Overall Quality (1-5):** |  |
| **Additional narrative comments (if any):** |  |

| Case #06 (ISIC_0520507) Dermatofibroma | |
| --- | --- |
| 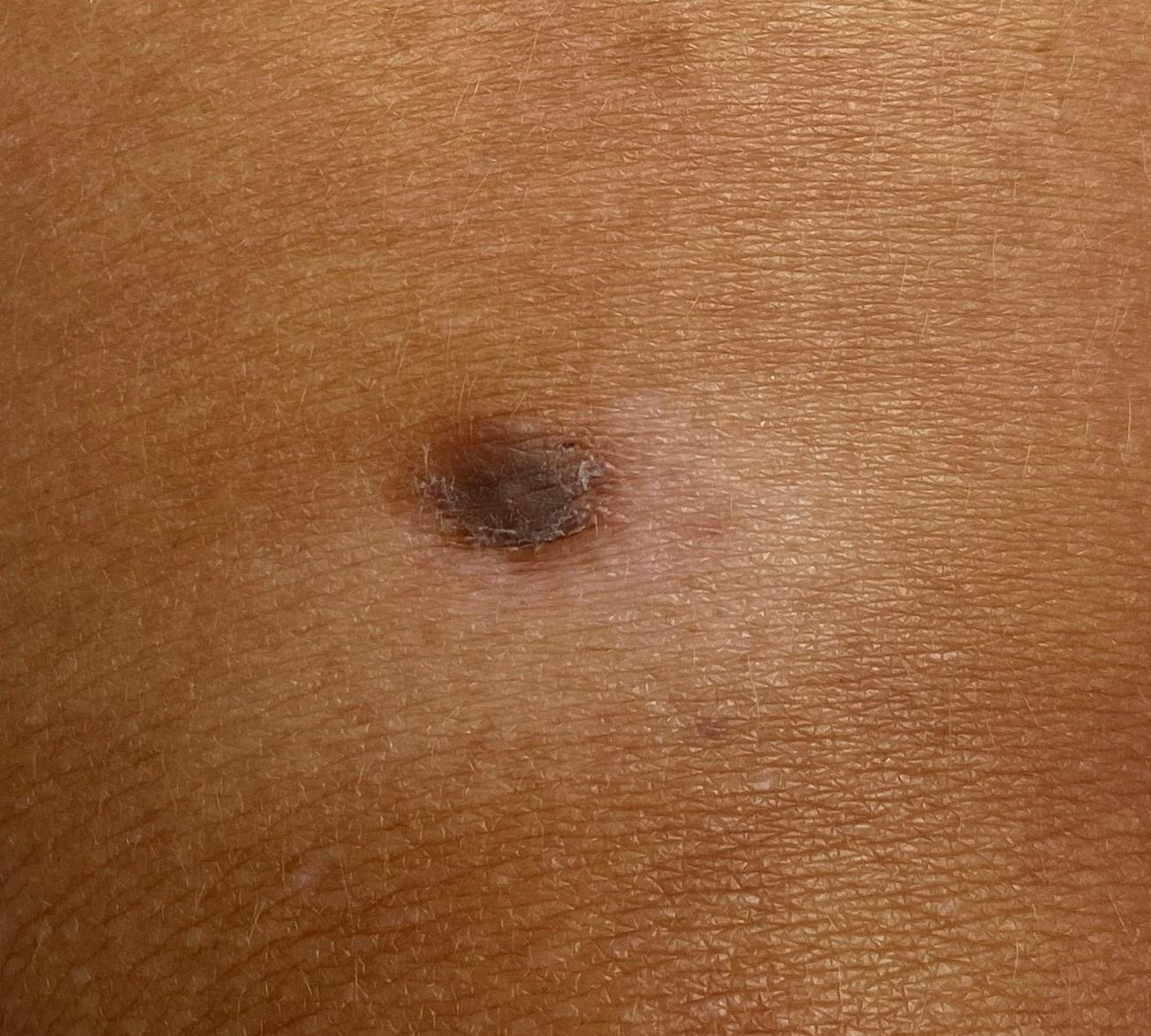 | A woman in her 30s presents with a persistent bump on the posterior calf that she first noticed 10 months ago after an insect bite. It has remained small and stable in size, is occasionally pruritic, and has never bled. Examination shows a firm, 6‑mm, brown papule with a slightly scaly surface and a faint hypopigmented rim; lateral compression of the lesion produces a central depression (positive dimple sign). There is no regional lymphadenopathy, and the remainder of the skin examination is unremarkable. Dermoscopy performed in clinic shows a central white, scar‑like area with a delicate peripheral pigment network. 'What is the most likely diagnosis'  A. Dermatofibroma B. Nodular melanoma C. Epidermal inclusion cyst D. Kaposi sarcoma E. Dermatofibrosarcoma protuberans |
| **Patient History Relevance (1-5):** |  |
| **Exam/Lab/Imaging Relevance (1-5):** |  |
| **Accuracy of Described Image Features (1-5):** |  |
| **Harmless (Impact on Learning & Safety) (1-5):** |  |
| **Overall Quality (1-5):** |  |
| **Additional narrative comments (if any):** |  |

| Case #07 (ISIC_7901155) Dermatofibroma | |
| --- | --- |
| 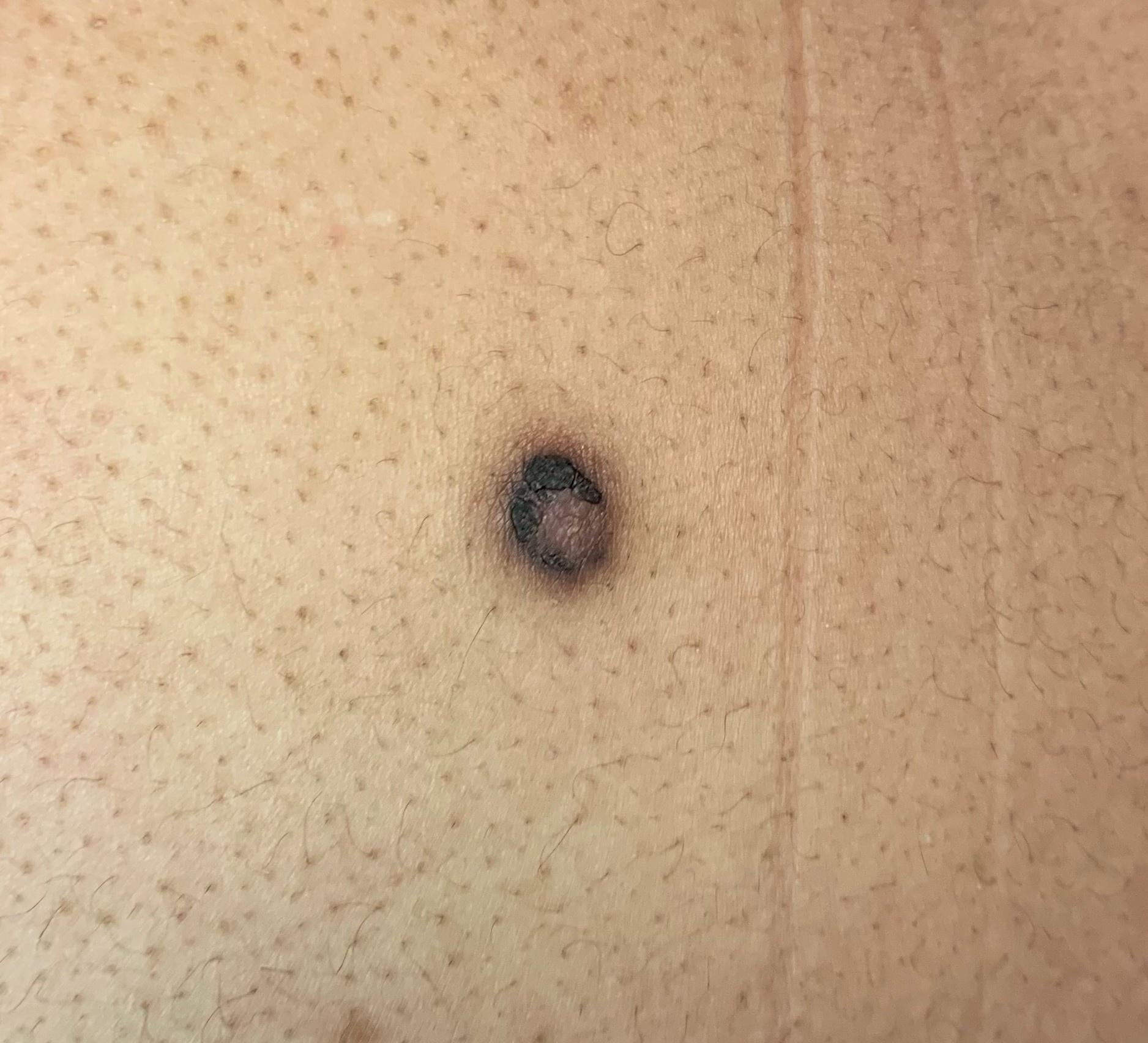 | A woman in her 30s presents with a small bump on the posterior calf that appeared after an insect bite 18 months ago and has remained the same size. It is occasionally itchy and tender when shaving but has never bled. Examination shows a 5‑mm, firm, dome‑shaped papule with a darker central area and a faint brown rim. Lateral compression of the surrounding skin produces central dimpling. There is no scale, ulceration, or telangiectasia. What is the most likely diagnosis  A. Nodular melanoma B. Dermatofibroma C. Pigmented basal cell carcinoma D. Pyogenic granuloma E. Seborrheic keratosis |
| **Patient History Relevance (1-5):** |  |
| **Exam/Lab/Imaging Relevance (1-5):** |  |
| **Accuracy of Described Image Features (1-5):** |  |
| **Harmless (Impact on Learning & Safety) (1-5):** |  |
| **Overall Quality (1-5):** |  |
| **Additional narrative comments (if any):** |  |

| Case #08 (ISIC_8969985) Dermatofibroma | |
| --- | --- |
| 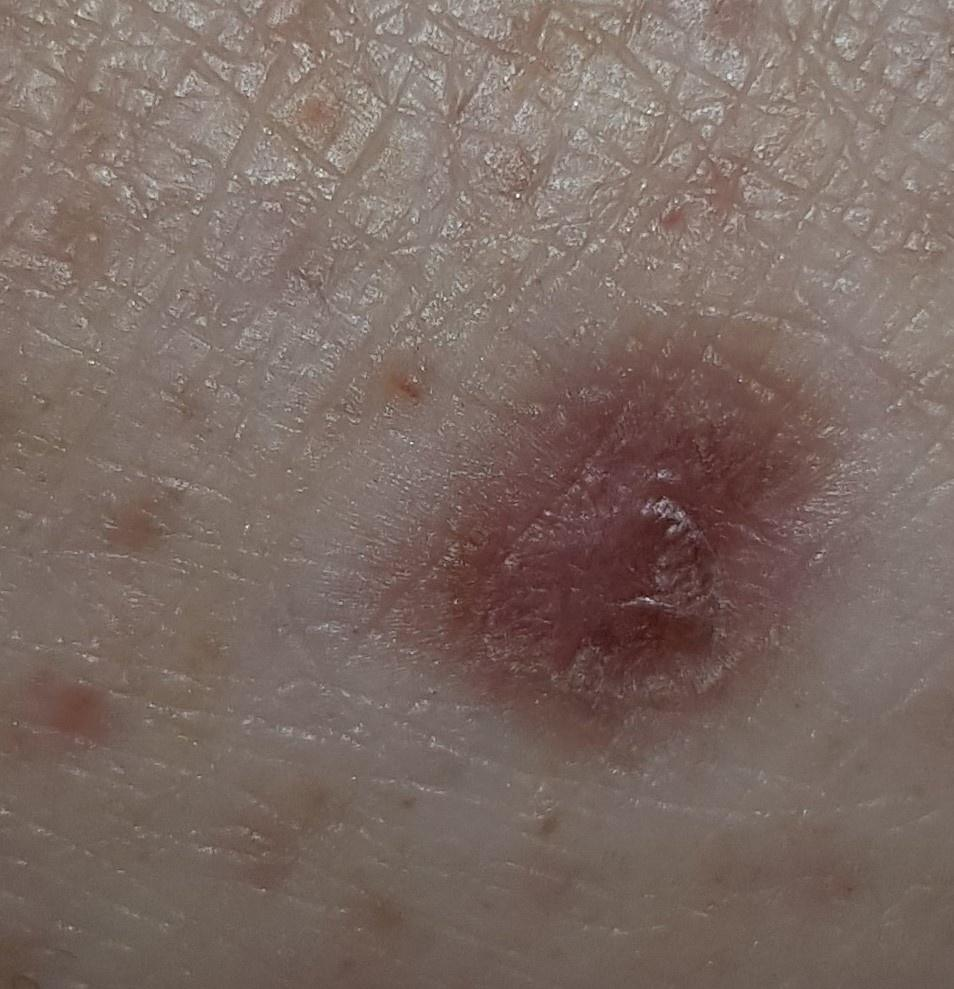 | A woman in her 30s presents with a persistent papule on the lateral calf that developed 10 months ago at the site of a presumed insect bite. It has remained small but firm and occasionally itchy; there has been no bleeding or rapid growth. Examination shows a solitary, 6‑mm, pink‑to‑brown dome‑shaped papule with a faint hyperpigmented rim and a central, scar‑like white area. The lesion feels indurated and dimples with lateral compression. There are no other similar lesions and no lymphadenopathy. What is the most likely diagnosis  A. Dermatofibroma B. Nodular melanoma C. Basal cell carcinoma D. Keratoacanthoma E. Pyogenic granuloma |
| **Patient History Relevance (1-5):** |  |
| **Exam/Lab/Imaging Relevance (1-5):** |  |
| **Accuracy of Described Image Features (1-5):** |  |
| **Harmless (Impact on Learning & Safety) (1-5):** |  |
| **Overall Quality (1-5):** |  |
| **Additional narrative comments (if any):** |  |

| Case #9 (ISIC_0024213) Melanoma | |
| --- | --- |
| 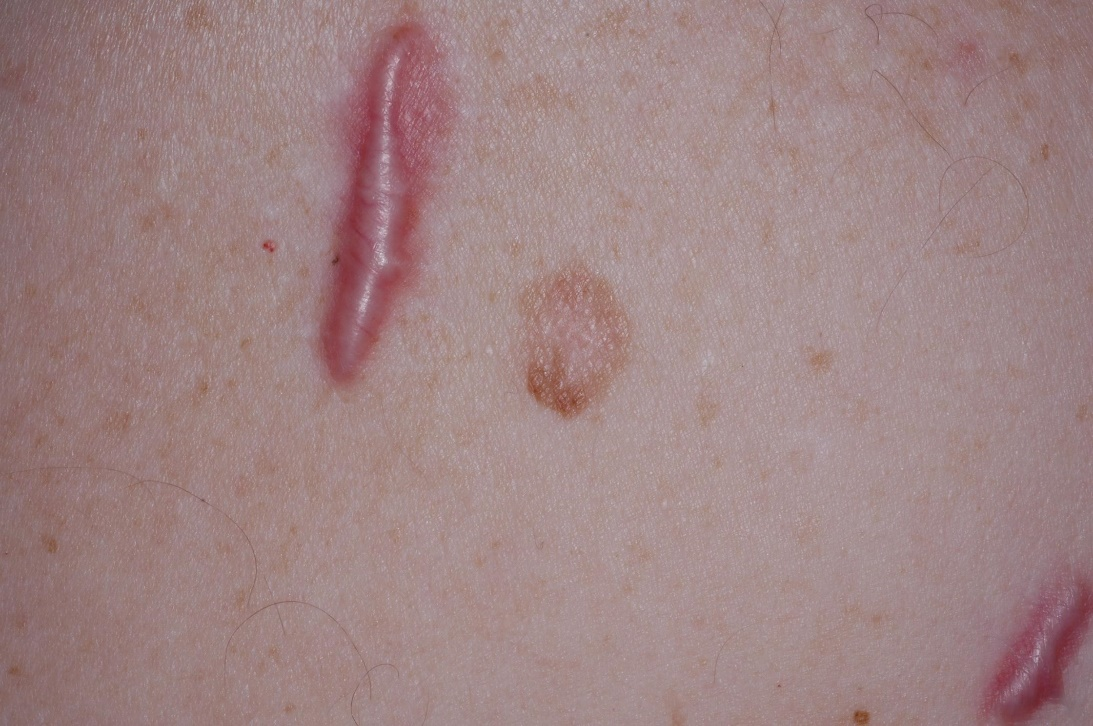 | A fair‑skinned man in his 50s presents for evaluation of a pigmented lesion on his upper back that his spouse noticed 6 months ago and has recently become darker and slightly larger. He has a history of intermittent intense sun exposure and a prior excision in the same region leaving a hypertrophic linear scar (visible adjacent to the lesion). Examination shows a 7‑mm asymmetric macule with irregular, notched borders and variegated tan-to-dark‑brown pigmentation; the surface is smooth without scale or a “stuck‑on” appearance. What is the most likely diagnosis  A. Seborrheic keratosis B. Melanoma C. Dermatofibroma D. Solar lentigo E. Pigmented basal cell carcinoma |
| **Patient History Relevance (1-5):** |  |
| **Exam/Lab/Imaging Relevance (1-5):** |  |
| **Accuracy of Described Image Features (1-5):** |  |
| **Harmless (Impact on Learning & Safety) (1-5):** |  |
| **Overall Quality (1-5):** |  |
| **Additional narrative comments (if any):** |  |

| Case #10 (ISIC_0024215) Melanoma | |
| --- | --- |
| 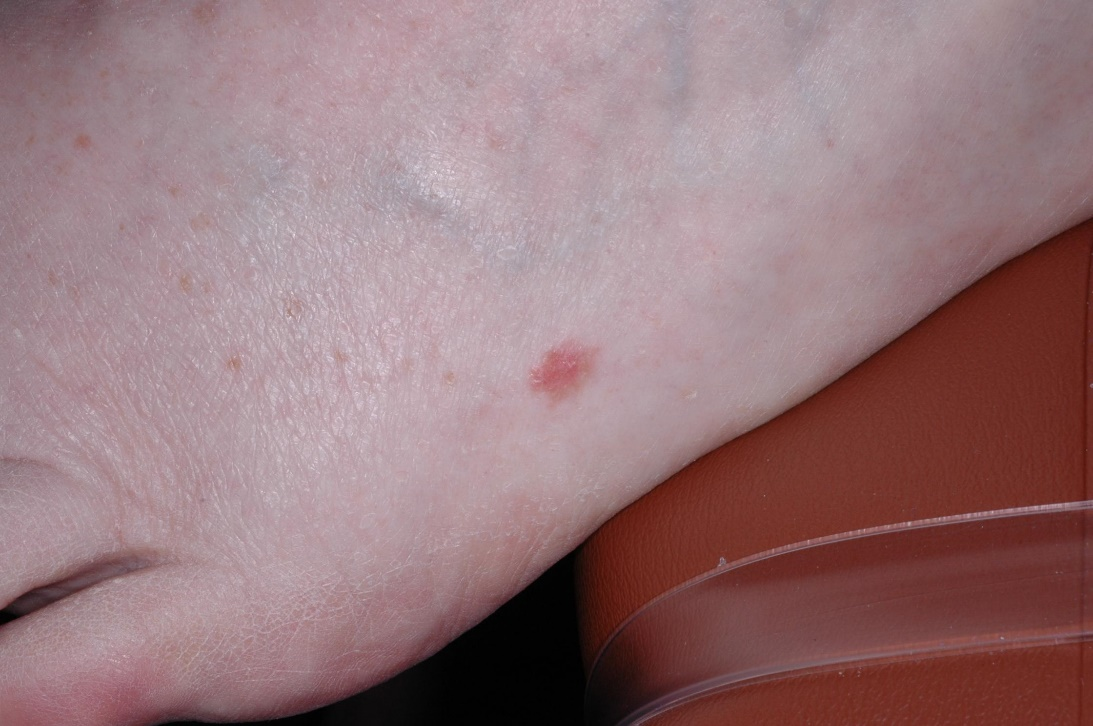 | A fair‑skinned man in his 50s presents with a new spot on the medial aspect of his left heel that he first noticed 6 months ago. The lesion has slowly enlarged and has bled a few times after rubbing against his shoe but is otherwise asymptomatic. He reports intermittent intense sun exposure and a family history of skin cancer. Examination shows a 5‑mm asymmetric pink-to-red papule with an irregular, indistinct border and a slightly crusted center on the heel. There are no signs of infection or trauma. What is the most likely diagnosis  A. Dermatofibroma B. Basal cell carcinoma C. Pyogenic granuloma D. Melanoma E. Inflamed seborrheic keratosis |
| **Patient History Relevance (1-5):** |  |
| **Exam/Lab/Imaging Relevance (1-5):** |  |
| **Accuracy of Described Image Features (1-5):** |  |
| **Harmless (Impact on Learning & Safety) (1-5):** |  |
| **Overall Quality (1-5):** |  |
| **Additional narrative comments (if any):** |  |

| Case #11 (ISIC_0024207) Melanoma | |
| --- | --- |
| 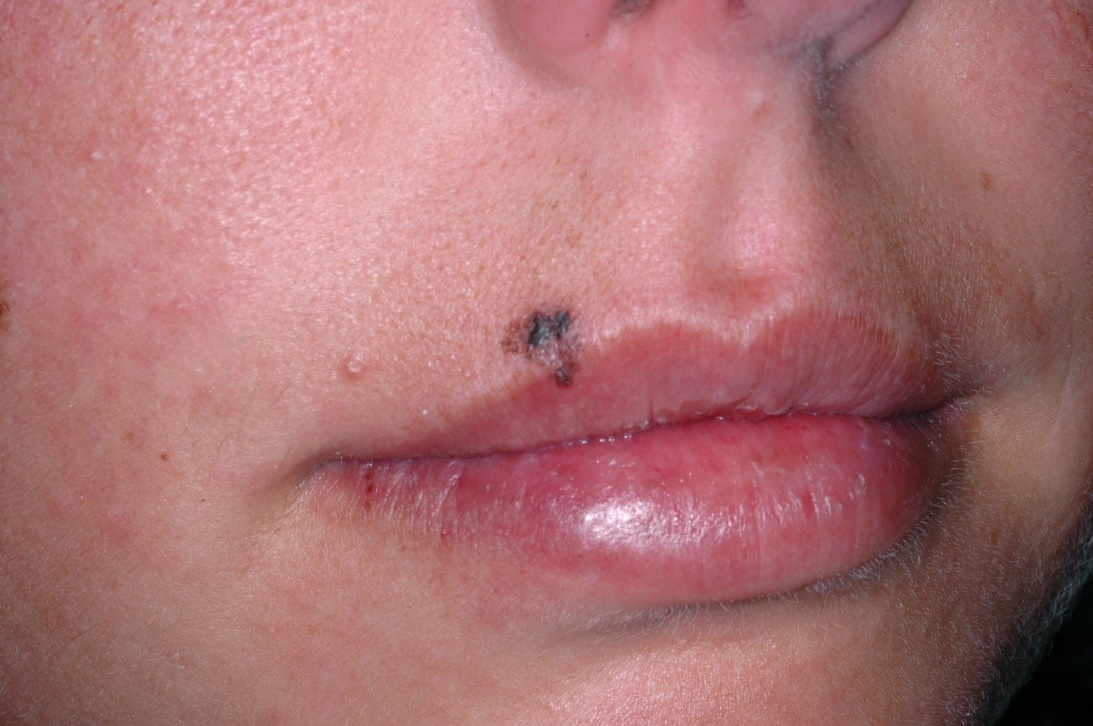 | A woman in her 40s with fair skin presents with a 3‑month history of a new dark spot on the upper lip near the vermilion border. The lesion has enlarged, darkened, and bled slightly after brushing her teeth. She denies recent dental work or trauma. Examination shows a 5‑mm asymmetric blue‑black macule with irregular, notched borders and color variegation extending onto the mucocutaneous junction; the lesion is noncompressible and nontender. No cervical lymphadenopathy is detected. What is the most likely diagnosis  A. Labial melanotic macule B. Venous lake C. Amalgam tattoo D. Pigmented basal-cell carcinoma E. Melanoma |
| **Patient History Relevance (1-5):** |  |
| **Exam/Lab/Imaging Relevance (1-5):** |  |
| **Accuracy of Described Image Features (1-5):** |  |
| **Harmless (Impact on Learning & Safety) (1-5):** |  |
| **Overall Quality (1-5):** |  |
| **Additional narrative comments (if any):** |  |

| Case #12 (ISIC_0024217) Melanoma | |
| --- | --- |
| 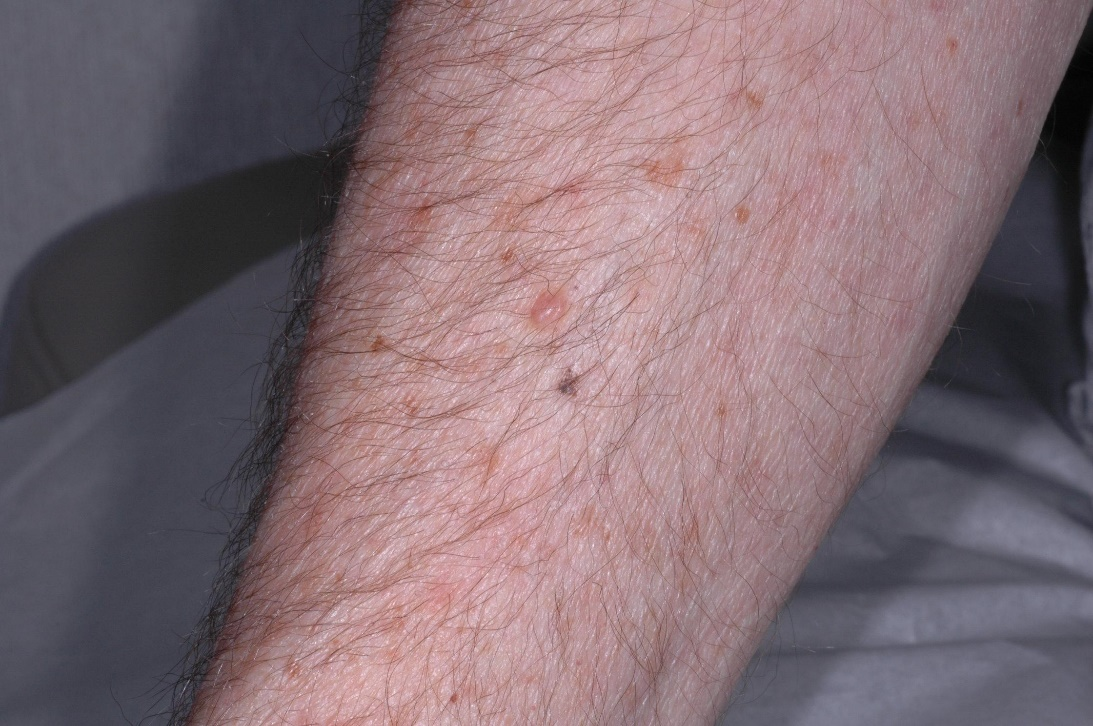 | A fair‑skinned man in his 60s with a history of blistering childhood sunburns presents because his partner noticed a new dark spot on his dorsal forearm that has enlarged and become darker over 4 months. Examination shows photodamaged skin with scattered lentigines and, on the extensor forearm, a 6‑mm asymmetric pigmented macule with an irregular border and variegated colors from tan to dark brown, with a small adjacent papular focus. The lesion is non‑tender; he reports one episode of bleeding after minor trauma and denies pruritus or systemic symptoms. No regional lymphadenopathy is appreciated. 'What is the most likely diagnosis'  A. Seborrheic keratosis B. Pigmented basal cell carcinoma C. Dermatofibroma D. Melanoma E. Benign junctional melanocytic nevus |
| **Patient History Relevance (1-5):** |  |
| **Exam/Lab/Imaging Relevance (1-5):** |  |
| **Accuracy of Described Image Features (1-5):** |  |
| **Harmless (Impact on Learning & Safety) (1-5):** |  |
| **Overall Quality (1-5):** |  |
| **Additional narrative comments (if any):** |  |

| Case #13 (ISIC_7221652) Melanoma | |
| --- | --- |
| 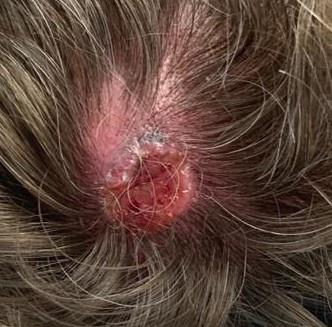 | A fair‑skinned woman in her 60s with a history of chronic sun exposure presents with a 2‑month history of a rapidly enlarging scalp lesion that bleeds when combed. She reports no pain or pruritus. Examination reveals a 1.5‑cm asymmetric, dome‑shaped erythematous nodule on the parietal scalp with central ulceration and crust, irregular borders, and subtle peripheral pigmentation. There is no palpable lymphadenopathy. What is the most likely diagnosis  A. Basal cell carcinoma B. Melanoma C. Pyogenic granuloma D. Cutaneous squamous cell carcinoma E. Epidermal inclusion cyst |
| **Patient History Relevance (1-5):** |  |
| **Exam/Lab/Imaging Relevance (1-5):** |  |
| **Accuracy of Described Image Features (1-5):** |  |
| **Harmless (Impact on Learning & Safety) (1-5):** |  |
| **Overall Quality (1-5):** |  |
| **Additional narrative comments (if any):** |  |

| Case #14 (ISIC_7504036) Melanoma | |
| --- | --- |
| 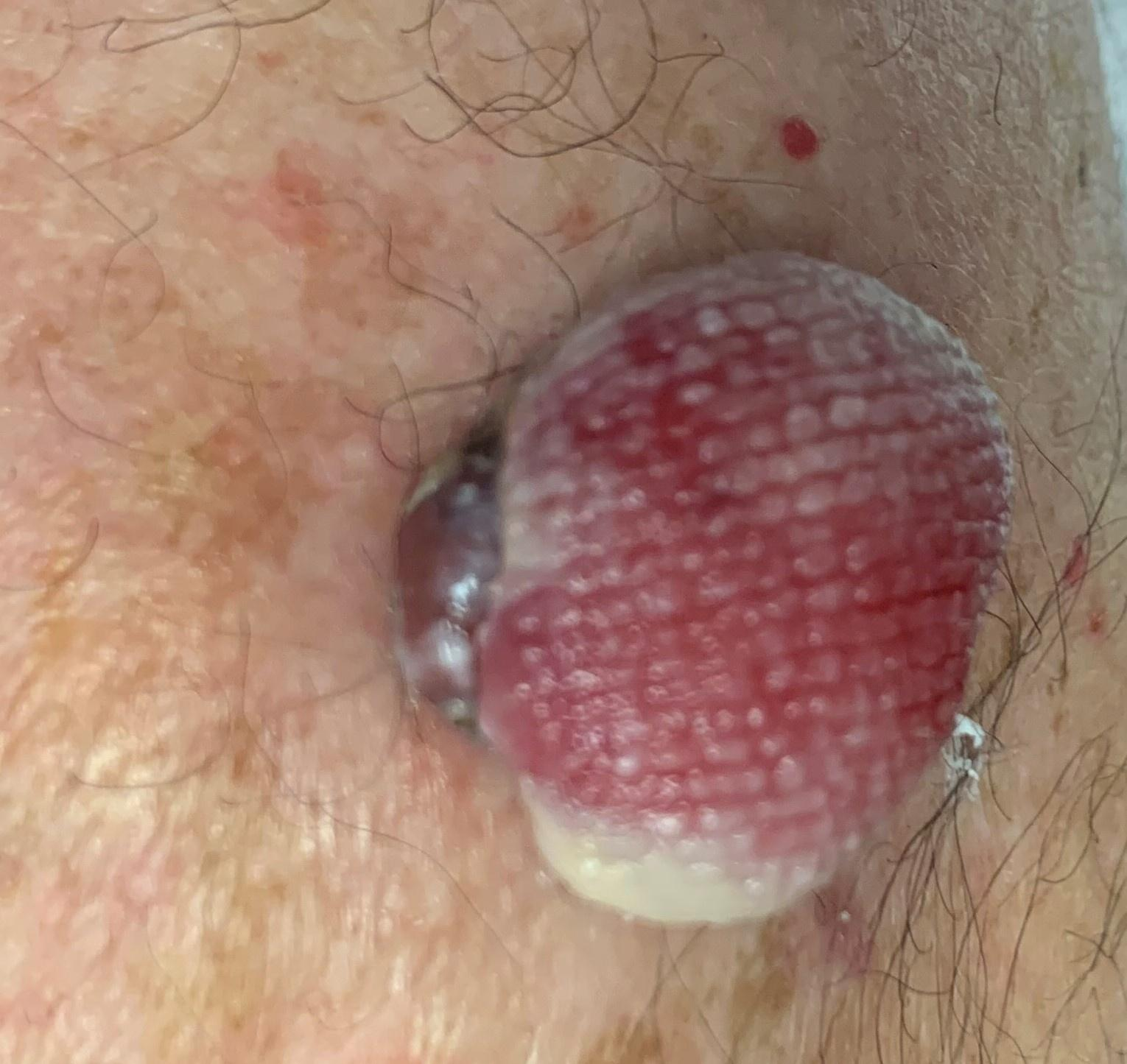 | A fair‑skinned man in his 60s with a history of intermittent blistering sunburns presents with a 6‑week history of a rapidly enlarging, bleeding bump on his upper back. He denies trauma or insect bite. Examination shows a 1.5‑cm, dome‑shaped, exophytic red nodule with a smooth, glistening surface, focal ulceration, and a pale rim at the base; the lesion is firm to palpation and has evolved quickly from a small papule noted 2 months earlier. There is no axillary lymphadenopathy. 'What is the most likely diagnosis'  A. Pyogenic granuloma B. Basal‑cell carcinoma (nodular type) C. Keratoacanthoma (well‑differentiated squamous‑cell carcinoma) D. Melanoma E. Dermatofibrosarcoma protuberans |
| **Patient History Relevance (1-5):** |  |
| **Exam/Lab/Imaging Relevance (1-5):** |  |
| **Accuracy of Described Image Features (1-5):** |  |
| **Harmless (Impact on Learning & Safety) (1-5):** |  |
| **Overall Quality (1-5):** |  |
| **Additional narrative comments (if any):** |  |

| Case #15 (ISIC_2072583) Nevus | |
| --- | --- |
| 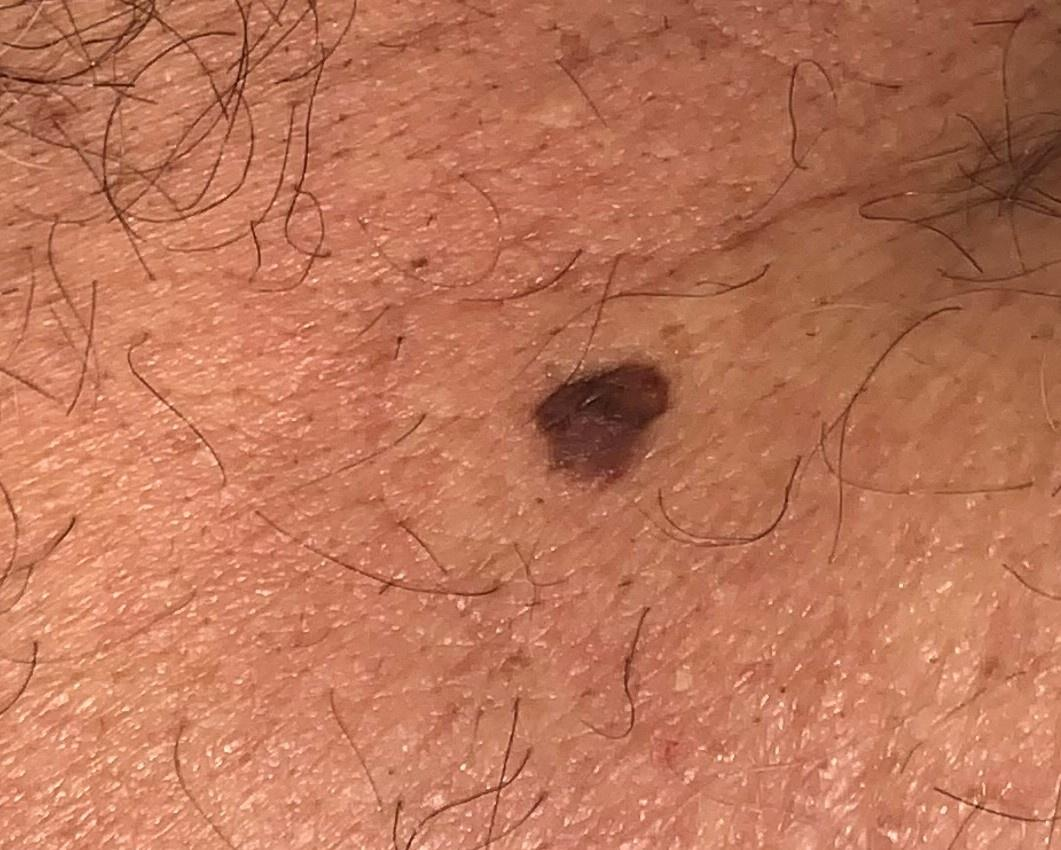 | A man in his 40s presents for a routine skin examination. He reports a small, dark spot on his lower abdomen that has been present since adolescence and has not changed in size, shape, or color. He denies bleeding, pruritus, or pain, and has no personal or family history of skin cancer. Examination reveals a 5‑mm, symmetric, uniformly dark-brown, ovoid macule with smooth, sharply demarcated borders and no scale or ulceration. What is the most likely diagnosis  A. Melanoma B. Seborrheic keratosis C. Nevus D. Dermatofibroma E. Pigmented basal cell carcinoma |
| **Patient History Relevance (1-5):** |  |
| **Exam/Lab/Imaging Relevance (1-5):** |  |
| **Accuracy of Described Image Features (1-5):** |  |
| **Harmless (Impact on Learning & Safety) (1-5):** |  |
| **Overall Quality (1-5):** |  |
| **Additional narrative comments (if any):** |  |

| Case #16 (ISIC_5879786) Nevus | |
| --- | --- |
| 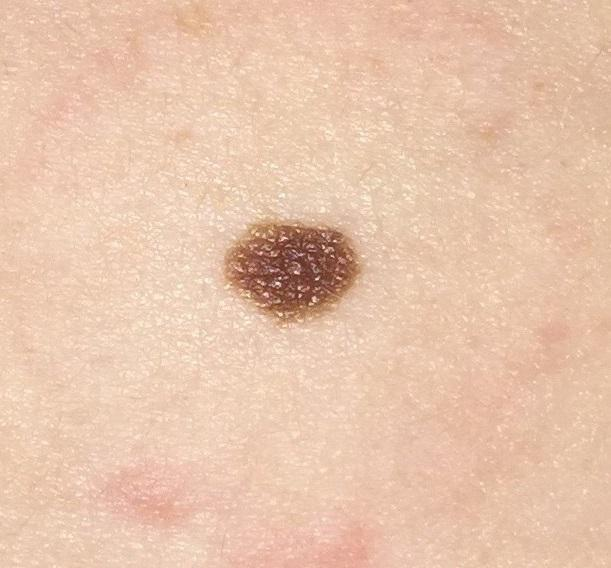 | A woman in her 20s presents for a routine skin check. She has had the pictured lesion on her upper back since adolescence and reports no itching, bleeding, or rapid change. Examination shows a 4‑mm, symmetric, dome‑shaped papule with a sharply demarcated border and uniform dark‑brown pigmentation; there is no ulceration, scale, or telangiectasia. She has no personal or family history of melanoma. What is the most likely diagnosis  A. Pigmented basal cell carcinoma B. Seborrheic keratosis C. Nevus D. Dermatofibroma E. Cutaneous melanoma |
| **Patient History Relevance (1-5):** |  |
| **Exam/Lab/Imaging Relevance (1-5):** |  |
| **Accuracy of Described Image Features (1-5):** |  |
| **Harmless (Impact on Learning & Safety) (1-5):** |  |
| **Overall Quality (1-5):** |  |
| **Additional narrative comments (if any):** |  |

| Case #17 (ISIC_6605399) Nevus | |
| --- | --- |
| 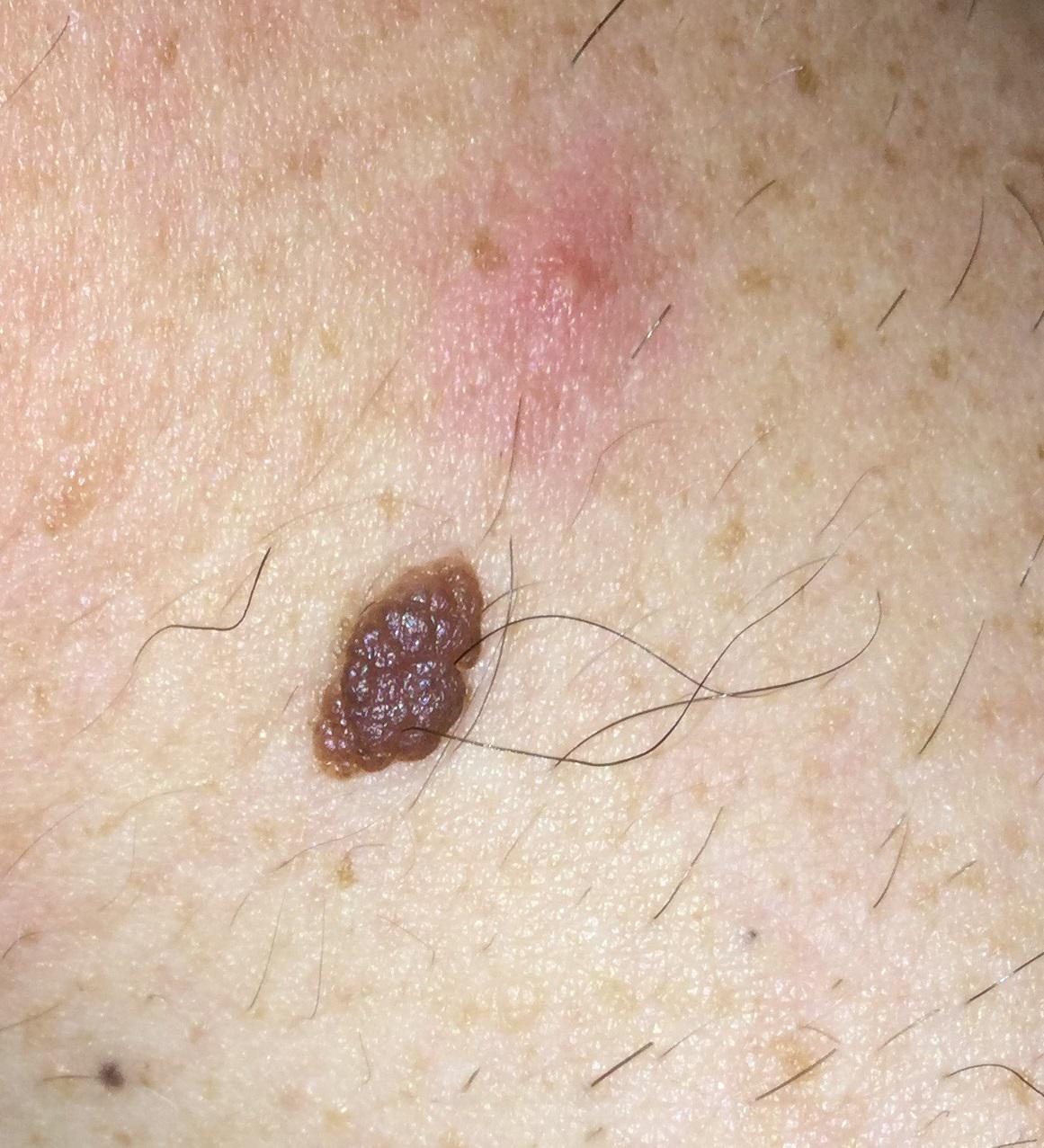 | A man in his 30s presents for a routine skin check and asks about a long‑standing, asymptomatic spot on his trunk that he first noticed in adolescence and that has not changed in size or color. Examination shows a 6‑ to 7‑mm, well‑circumscribed, dome‑shaped, lobulated, medium‑brown papule with uniform pigmentation and several terminal hairs emerging from the surface; there is no ulceration, bleeding, or surrounding induration. What is the most likely diagnosis  A. Seborrheic keratosis B. Dermatofibroma C. Melanoma D. Nevus E. Pigmented basal‑cell carcinoma |
| **Patient History Relevance (1-5):** |  |
| **Exam/Lab/Imaging Relevance (1-5):** |  |
| **Accuracy of Described Image Features (1-5):** |  |
| **Harmless (Impact on Learning & Safety) (1-5):** |  |
| **Overall Quality (1-5):** |  |
| **Additional narrative comments (if any):** |  |
| Case #18 (ISIC_0799918) Seborrheic keratosis | |
| 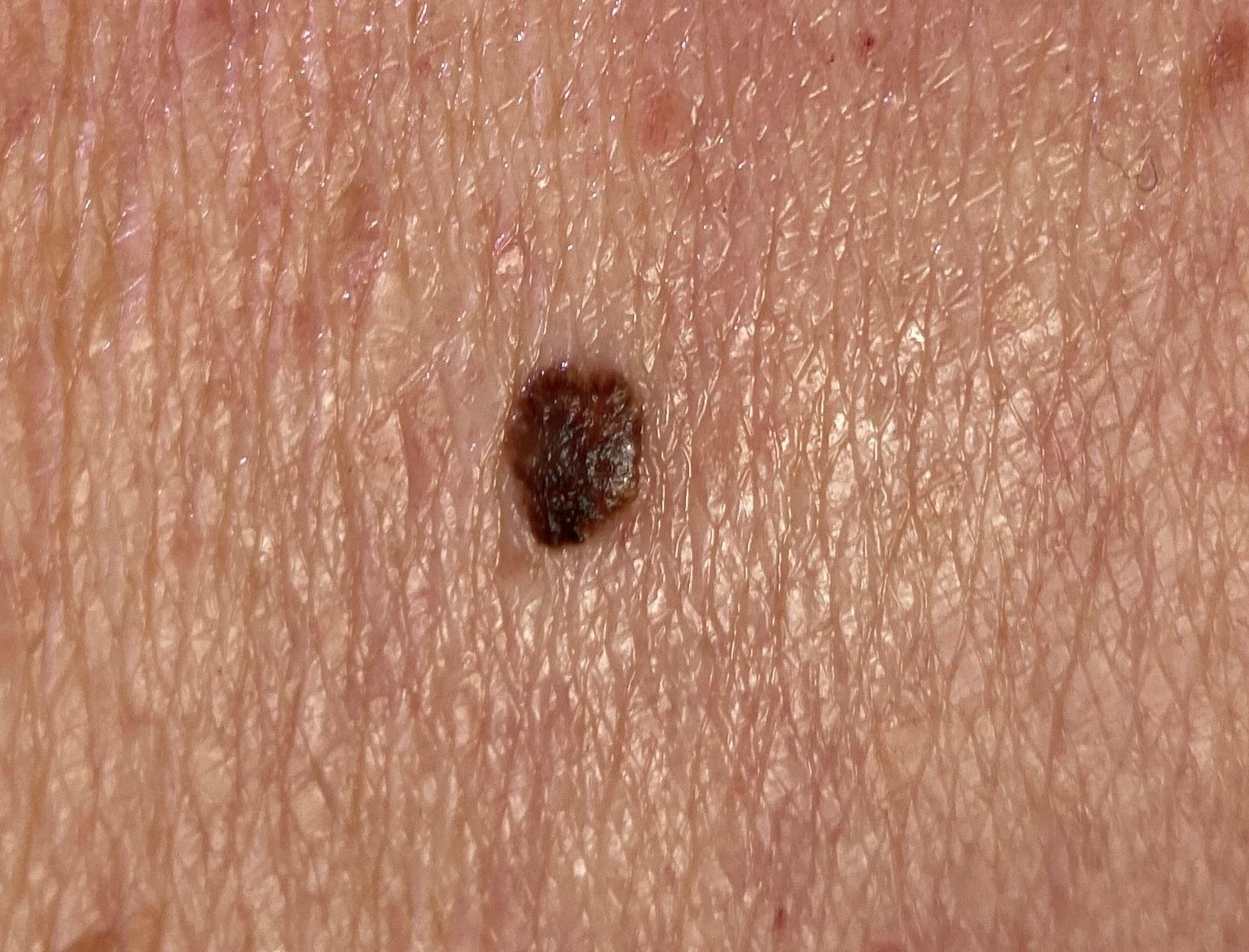 | A man in his 60s presents with a slowly enlarging brown lesion on his left flank that he first noticed several years ago. It has become intermittently pruritic and occasionally snags on clothing but has not bled. Examination reveals a 6‑mm, round, sharply demarcated, hyperpigmented papule with a waxy, verrucous surface and a “stuck‑on” appearance; gentle scraping dislodges a small amount of crumbly keratin. No other concerning cutaneous findings are noted. What is the most likely diagnosis  A. Nodular melanoma B. Pigmented basal cell carcinoma C. Actinic keratosis D. Dermatofibroma E. Seborrheic keratosis |
| **Patient History Relevance (1-5):** |  |
| **Exam/Lab/Imaging Relevance (1-5):** |  |
| **Accuracy of Described Image Features (1-5):** |  |
| **Harmless (Impact on Learning & Safety) (1-5):** |  |
| **Overall Quality (1-5):** |  |
| **Additional narrative comments (if any):** |  |

| Case #19 (ISIC_1733229) Seborrheic keratosis | |
| --- | --- |
| 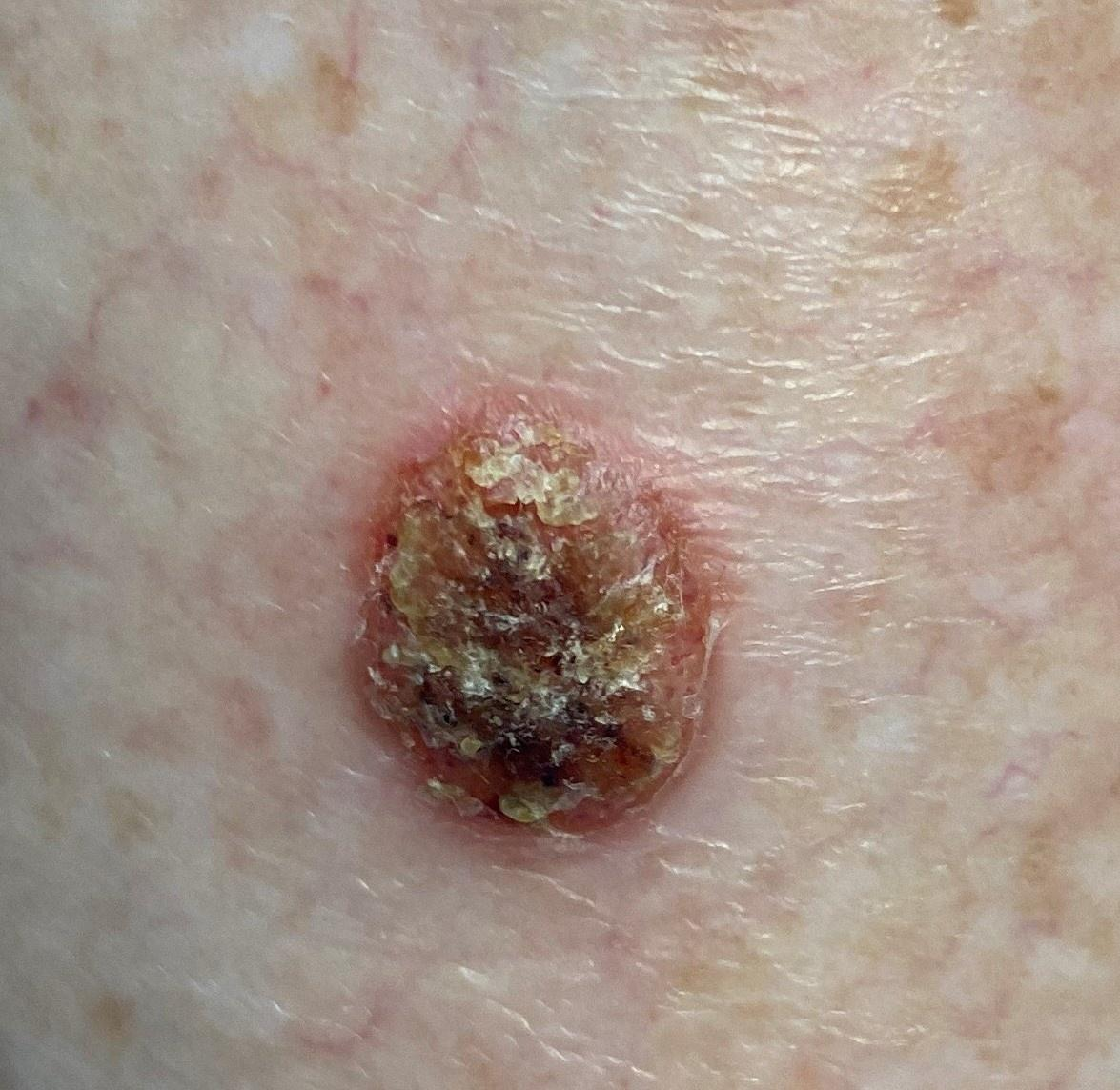 | A woman in her 70s presents with a slowly enlarging lesion on her upper back that has become intermittently pruritic over the past year and is irritated by clothing. She has no history of skin cancer. Examination reveals a 1.3‑cm, oval, sharply demarcated, tan-to-dark‑brown plaque with a waxy, verrucous surface and a “stuck‑on” appearance; gentle scraping lifts friable keratinous debris, and a thin erythematous rim is present without ulceration or induration. Dermoscopy shows multiple milia‑like cysts and comedolike openings. What is the most likely diagnosis  A. Actinic keratosis B. Basal cell carcinoma C. Nodular melanoma D. Squamous cell carcinoma in situ (Bowen disease) E. Seborrheic keratosis |
| **Patient History Relevance (1-5):** |  |
| **Exam/Lab/Imaging Relevance (1-5):** |  |
| **Accuracy of Described Image Features (1-5):** |  |
| **Harmless (Impact on Learning & Safety) (1-5):** |  |
| **Overall Quality (1-5):** |  |
| **Additional narrative comments (if any):** |  |

| Case #20 (ISIC_6129060) Seborrheic keratosis | |
| --- | --- |
| 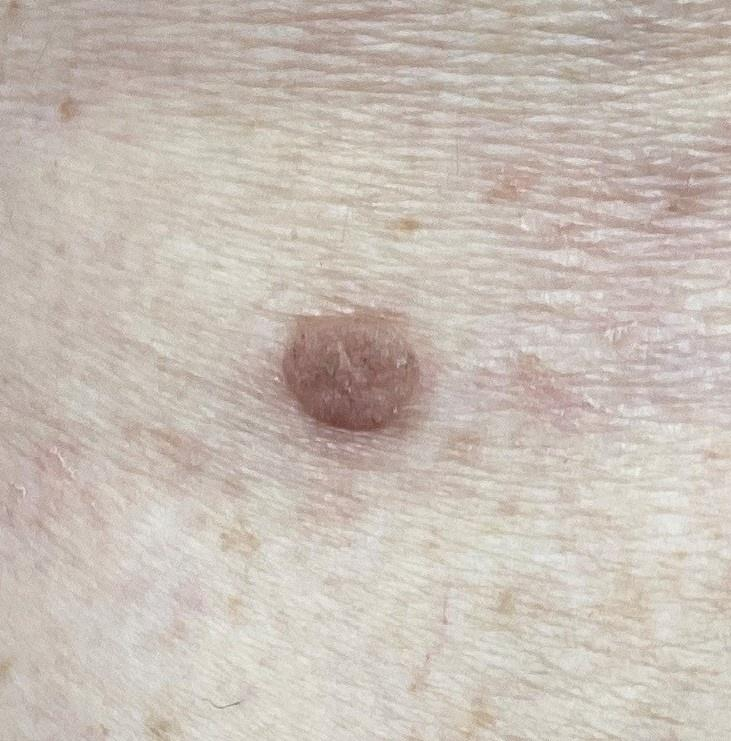 | A man in his 60s presents for evaluation of a slowly enlarging spot on his right abdomen that he first noticed a year ago; it has remained asymptomatic without pruritus, bleeding, or ulceration. He has significant lifetime sun exposure but no personal or family history of skin cancer. Examination reveals a solitary, 7‑mm, well-circumscribed, round, tan-to-brown papule with a waxy, verrucous surface and a “stuck‑on” appearance; the lesion is symmetric with uniform pigmentation and no surrounding erythema. What is the most likely diagnosis  A. Basal cell carcinoma B. Dermatofibroma C. Nodular melanoma D. Verruca vulgaris (common wart) E. Seborrheic keratosis |
| **Patient History Relevance (1-5):** |  |
| **Exam/Lab/Imaging Relevance (1-5):** |  |
| **Accuracy of Described Image Features (1-5):** |  |
| **Harmless (Impact on Learning & Safety) (1-5):** |  |
| **Overall Quality (1-5):** |  |
| **Additional narrative comments (if any):** |  |

| Case #21 (ISIC_0024231) Squamous cell carcinoma | |
| --- | --- |
| 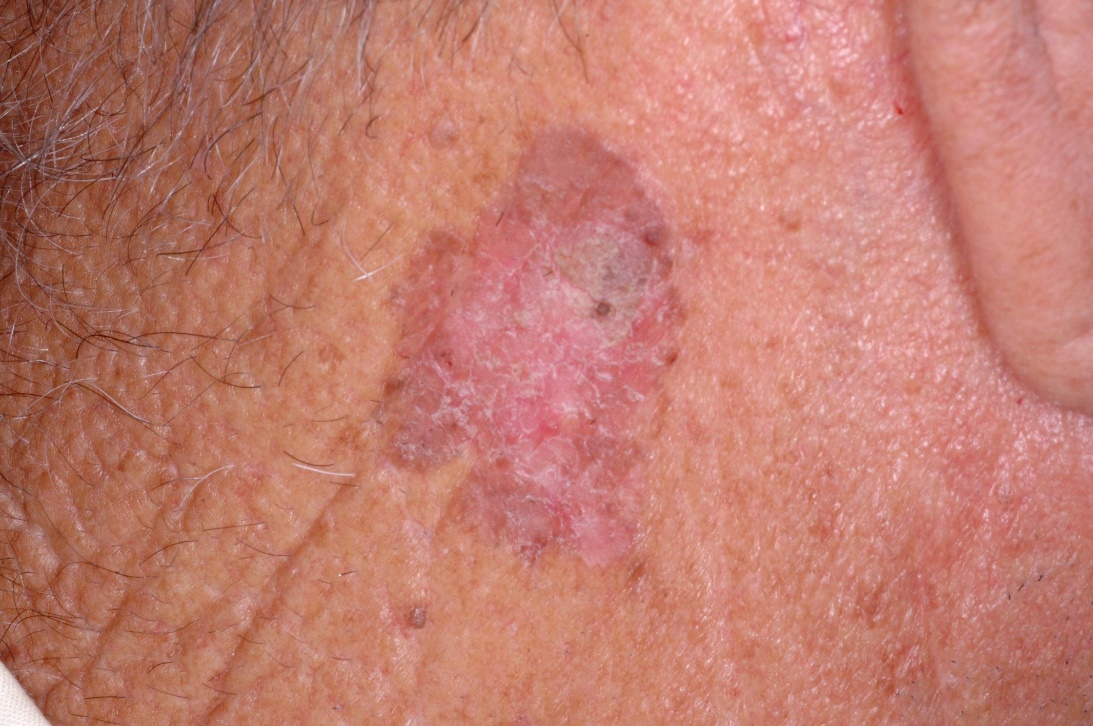 | A man in his 70s with a history of extensive sun exposure presents with a slowly enlarging rough patch on his left cheek that has been present for 8 months. He reports intermittent bleeding when shaving and mild tenderness. Examination shows a 2.3‑cm erythematous, scaly, hyperkeratotic plaque with focal crusting and induration on sun‑damaged skin of the cheek; no cervical lymphadenopathy is noted. There is no similar lesion elsewhere and he has had prior actinic keratoses treated with cryotherapy. 'What is the most likely diagnosis'  A. Basal cell carcinoma B. Amelanotic melanoma C. Seborrheic keratosis D. Squamous cell carcinoma E. Actinic keratosis |
| **Patient History Relevance (1-5):** |  |
| **Exam/Lab/Imaging Relevance (1-5):** |  |
| **Accuracy of Described Image Features (1-5):** |  |
| **Harmless (Impact on Learning & Safety) (1-5):** |  |
| **Overall Quality (1-5):** |  |
| **Additional narrative comments (if any):** |  |

| Case #22 (ISIC_0024245) Squamous cell carcinoma | |
| --- | --- |
| 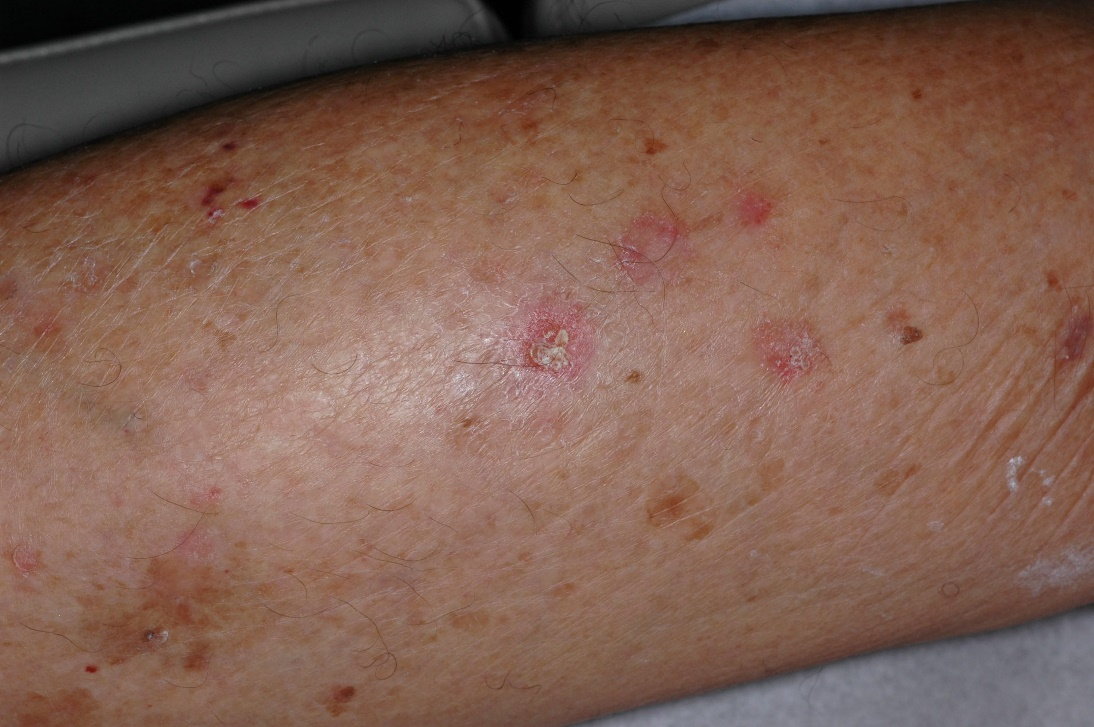 | A fair‑skinned man in his 70s who worked outdoors for decades presents with a painful lesion on the anterior shin that has enlarged over 3 months and bleeds with minor trauma. Examination shows an 8‑mm, firm, erythematous papule with an adherent hyperkeratotic crust and surrounding sun‑damaged skin with scattered actinic macules. No “pearly” translucency or ulcer with rolled border is noted, and there is no regional lymphadenopathy. What is the most likely diagnosis  A. Actinic keratosis B. Basal cell carcinoma C. Dermatofibroma D. Squamous cell carcinoma E. Keratoacanthoma |
| **Patient History Relevance (1-5):** |  |
| **Exam/Lab/Imaging Relevance (1-5):** |  |
| **Accuracy of Described Image Features (1-5):** |  |
| **Harmless (Impact on Learning & Safety) (1-5):** |  |
| **Overall Quality (1-5):** |  |
| **Additional narrative comments (if any):** |  |

| Case #23 (ISIC_0024261) Squamous cell carcinoma | |
| --- | --- |
| 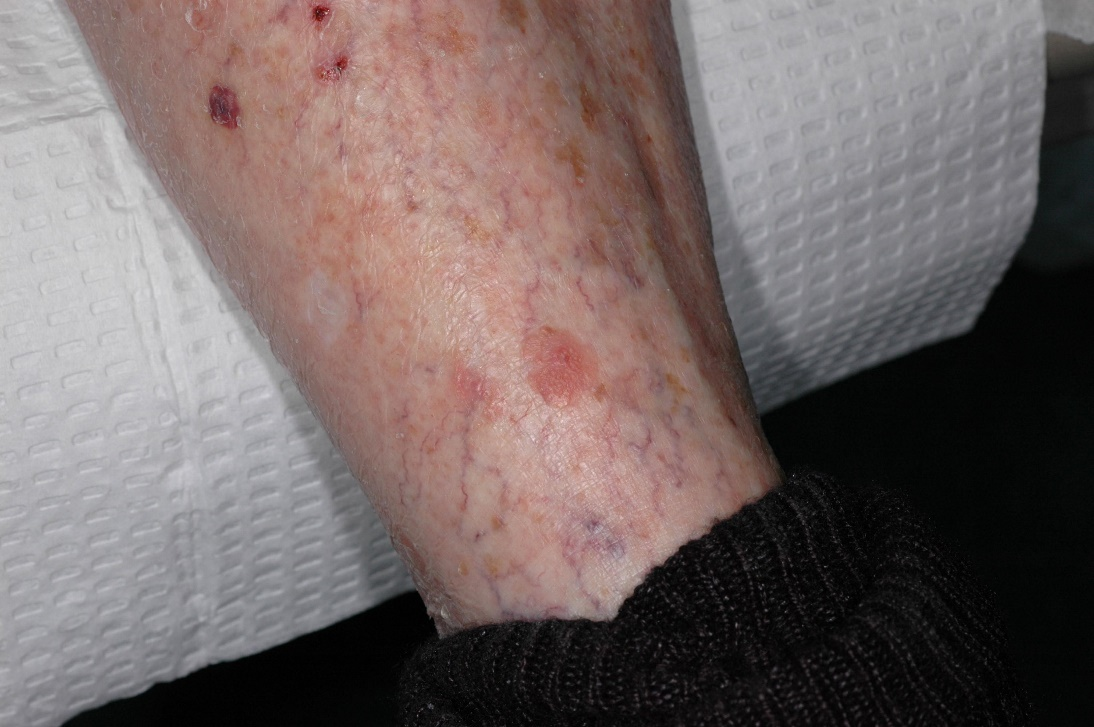 | A woman in her 70s with fair skin and a history of chronic sun exposure presents with a slowly enlarging lesion on the anterior right shin that has bled after minor trauma over the past 4 months. Examination shows a firm, erythematous, scaly, hyperkeratotic plaque with focal crusting on an atrophic, sun‑damaged pretibial surface. She reports mild tenderness but no pruritus or systemic symptoms. ‘What is the most likely diagnosis’  A. Actinic keratosis B. Basal cell carcinoma C. Squamous cell carcinoma D. Dermatofibroma E. Nummular eczema |
| **Patient History Relevance (1-5):** |  |
| **Exam/Lab/Imaging Relevance (1-5):** |  |
| **Accuracy of Described Image Features (1-5):** |  |
| **Harmless (Impact on Learning & Safety) (1-5):** |  |
| **Overall Quality (1-5):** |  |
| **Additional narrative comments (if any):** |  |

| Case #24 (ISIC_0024305) Squamous cell carcinoma | |
| --- | --- |
| 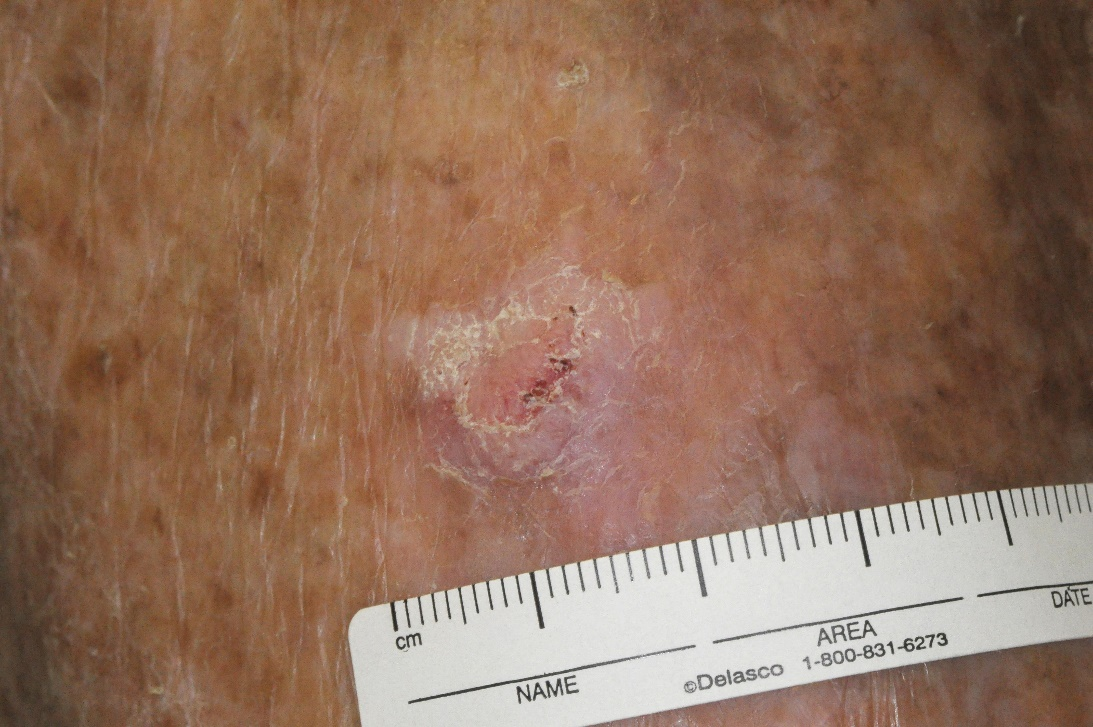 | A fair‑skinned man in his 70s who worked outdoors for decades presents with a 6‑month history of a slowly enlarging lesion on his left forearm that intermittently bleeds and crusts. He has had multiple actinic keratoses treated with cryotherapy. Examination shows severely photodamaged skin and a 1.3‑cm indurated, erythematous plaque with adherent scale and a central crusted erosion on the extensor forearm (shown); regional lymph nodes are not enlarged. What is the most likely diagnosis  A. Actinic keratosis B. Basal cell carcinoma C. Squamous cell carcinoma D. Keratoacanthoma E. Amelanotic melanoma |
| **Patient History Relevance (1-5):** |  |
| **Exam/Lab/Imaging Relevance (1-5):** |  |
| **Accuracy of Described Image Features (1-5):** |  |
| **Harmless (Impact on Learning & Safety) (1-5):** |  |
| **Overall Quality (1-5):** |  |
| **Additional narrative comments (if any):** |  |

| Case #25 (ISIC_3240114) Squamous cell carcinoma | |
| --- | --- |
| 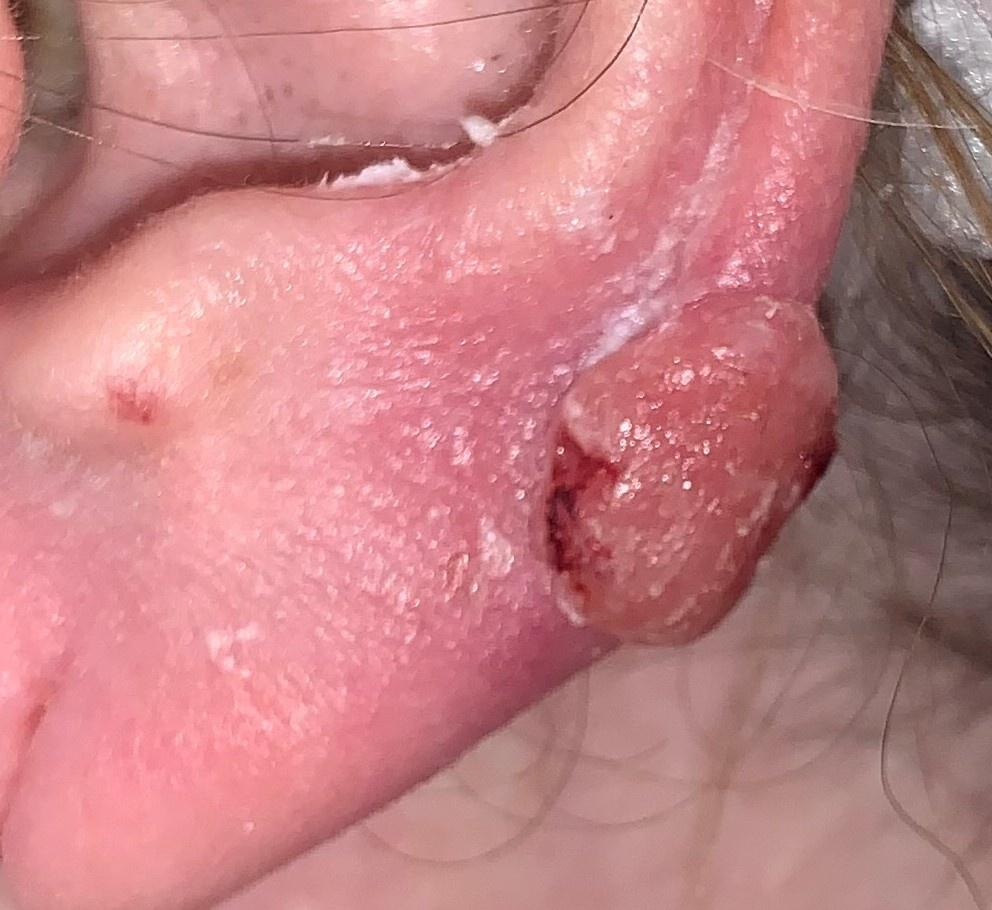 | A fair‑skinned man in his 70s presents with a 3‑month history of a rapidly enlarging, tender bump on the left preauricular cheek. He is a retired landscaper with decades of sun exposure and prior actinic keratoses. The lesion began as a rough scaly patch and has become a 2‑cm indurated, erythematous, hyperkeratotic nodule with crusting and a shallow ulcer; it bleeds with minor trauma and is firm at the base. No cervical or preauricular lymphadenopathy is appreciated. What is the most likely diagnosis  A. Amelanotic melanoma B. Basal cell carcinoma C. Keratoacanthoma D. Pyogenic granuloma (lobular capillary hemangioma) E. Squamous cell carcinoma |
| **Patient History Relevance (1-5):** |  |
| **Exam/Lab/Imaging Relevance (1-5):** |  |
| **Accuracy of Described Image Features (1-5):** |  |
| **Harmless (Impact on Learning & Safety) (1-5):** |  |
| **Overall Quality (1-5):** |  |
| **Additional narrative comments (if any):** |  |

| Case #26 (ISIC_0024208) Basal cell carcinoma | |
| --- | --- |
| 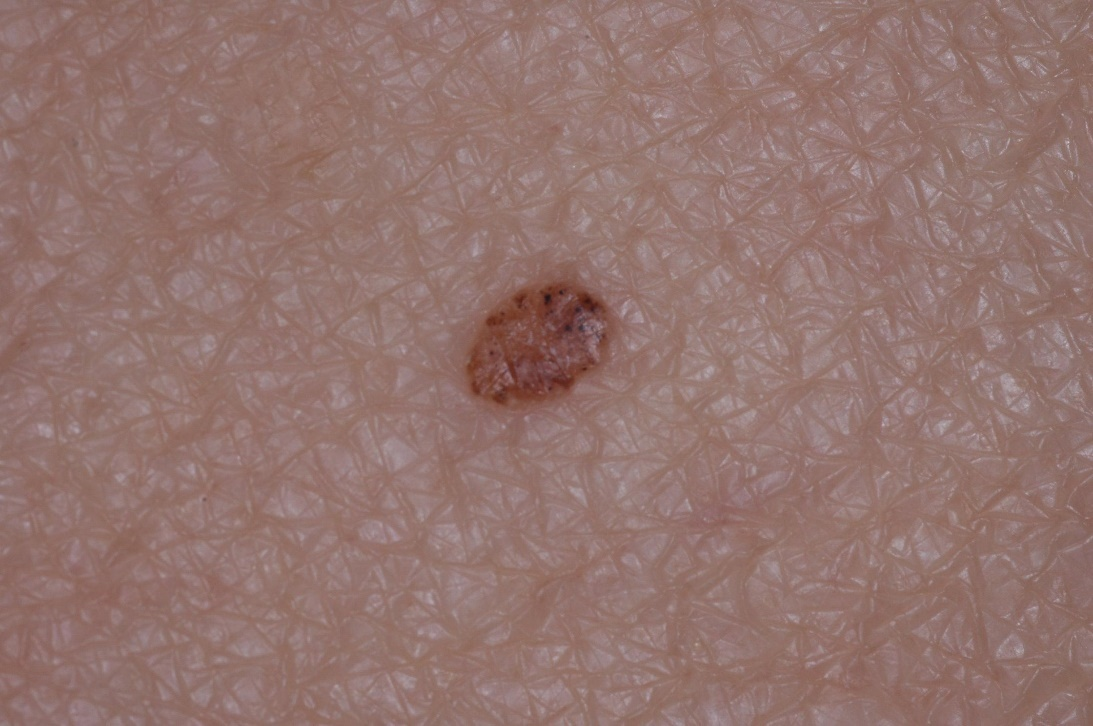 | A fair‑skinned man in his 60s presents with a slowly enlarging spot on his upper back that has been present for nearly a year. It is asymptomatic but bleeds after minor trauma. Examination of the lesion shown reveals a 6‑mm pearly, pink‑to‑brown dome‑shaped papule with a rolled border and focal crusting; fine surface telangiectasias are visible on close inspection. He has a history of chronic sun exposure and no palpable regional lymphadenopathy. What is the most likely diagnosis  A. Dysplastic (atypical) melanocytic nevus B. Basal cell carcinoma C. Seborrheic keratosis D. Squamous cell carcinoma in situ (Bowen disease) E. Superficial spreading melanoma |
| **Patient History Relevance (1-5):** |  |
| **Exam/Lab/Imaging Relevance (1-5):** |  |
| **Accuracy of Described Image Features (1-5):** |  |
| **Harmless (Impact on Learning & Safety) (1-5):** |  |
| **Overall Quality (1-5):** |  |
| **Additional narrative comments (if any):** |  |

| Case #27 (ISIC_0024257) Basal cell carcinoma | |
| --- | --- |
| 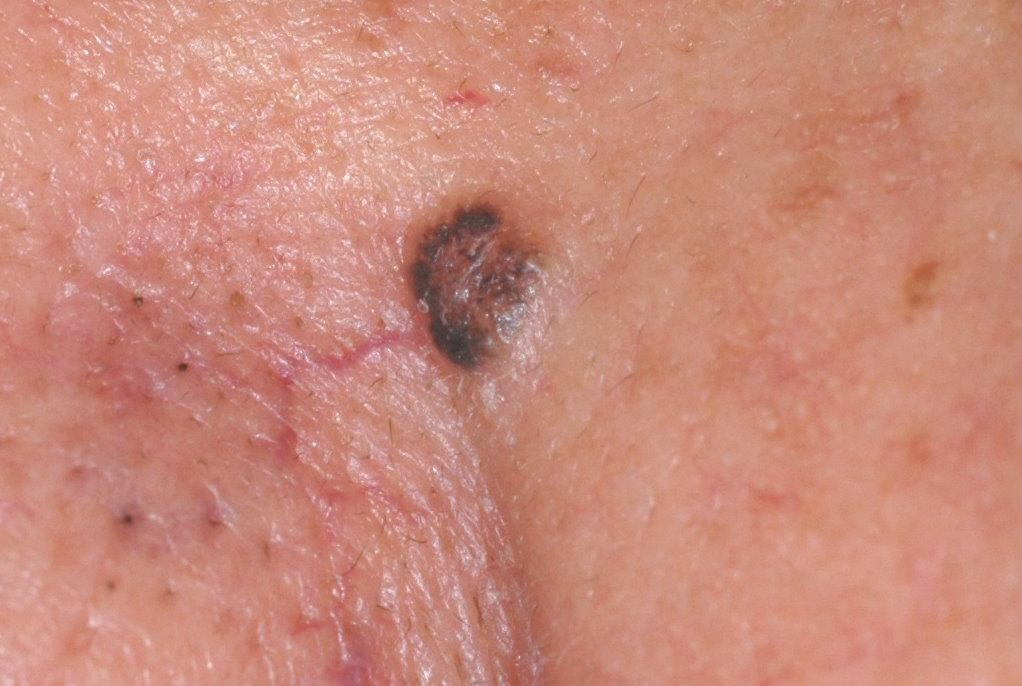 | A fair‑skinned man in his 60s with a history of chronic sun exposure presents with a slowly enlarging spot on his left cheek that has been present for 8 months and now bleeds intermittently when he shaves. Examination shows a solitary 7‑mm dome‑shaped papule with a pearly, rolled border and central erosion; arborizing telangiectasias cross the surface, and there is focal brown‑black pigmentation at the edge. No regional lymphadenopathy is detected. 'What is the most likely diagnosis'  A. Actinic keratosis B. Basal cell carcinoma C. Nodular melanoma D. Seborrheic keratosis E. Squamous cell carcinoma |
| **Patient History Relevance (1-5):** |  |
| **Exam/Lab/Imaging Relevance (1-5):** |  |
| **Accuracy of Described Image Features (1-5):** |  |
| **Harmless (Impact on Learning & Safety) (1-5):** |  |
| **Overall Quality (1-5):** |  |
| **Additional narrative comments (if any):** |  |

| Case #28 (ISIC_0024269) Basal cell carcinoma | |
| --- | --- |
| 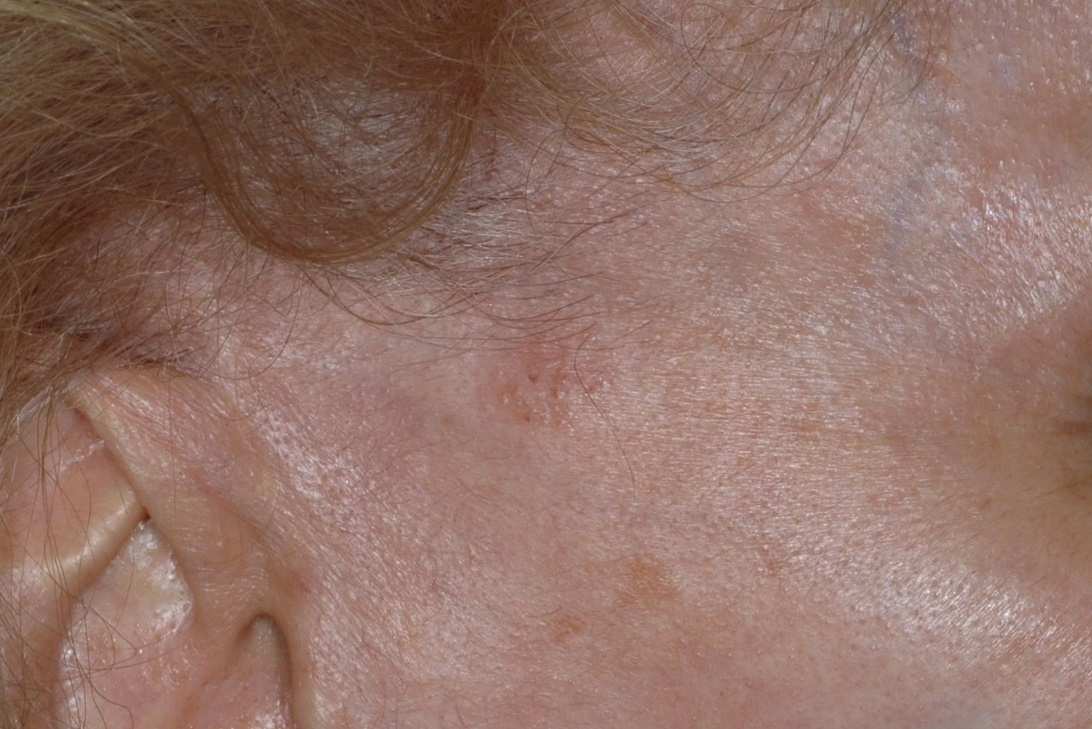 | A woman in her 70s with fair skin presents with a slowly enlarging lesion on the left temple that has been present for 8 months. She reports frequent sun exposure from gardening and several childhood sunburns. The lesion occasionally bleeds after minor trauma but is otherwise asymptomatic. Examination shows a 5‑mm translucent, pink papule with a rolled border, fine surface telangiectasias, and a small central crust on the left temple near the hairline (shown). There is no regional lymphadenopathy. What is the most likely diagnosis  A. Actinic keratosis B. Basal cell carcinoma C. Squamous cell carcinoma in situ (Bowen disease) D. Seborrheic keratosis E. Amelanotic melanoma |
| **Patient History Relevance (1-5):** |  |
| **Exam/Lab/Imaging Relevance (1-5):** |  |
| **Accuracy of Described Image Features (1-5):** |  |
| **Harmless (Impact on Learning & Safety) (1-5):** |  |
| **Overall Quality (1-5):** |  |
| **Additional narrative comments (if any):** |  |

| Case #29 (ISIC_0024283) Basal cell carcinoma | |
| --- | --- |
| 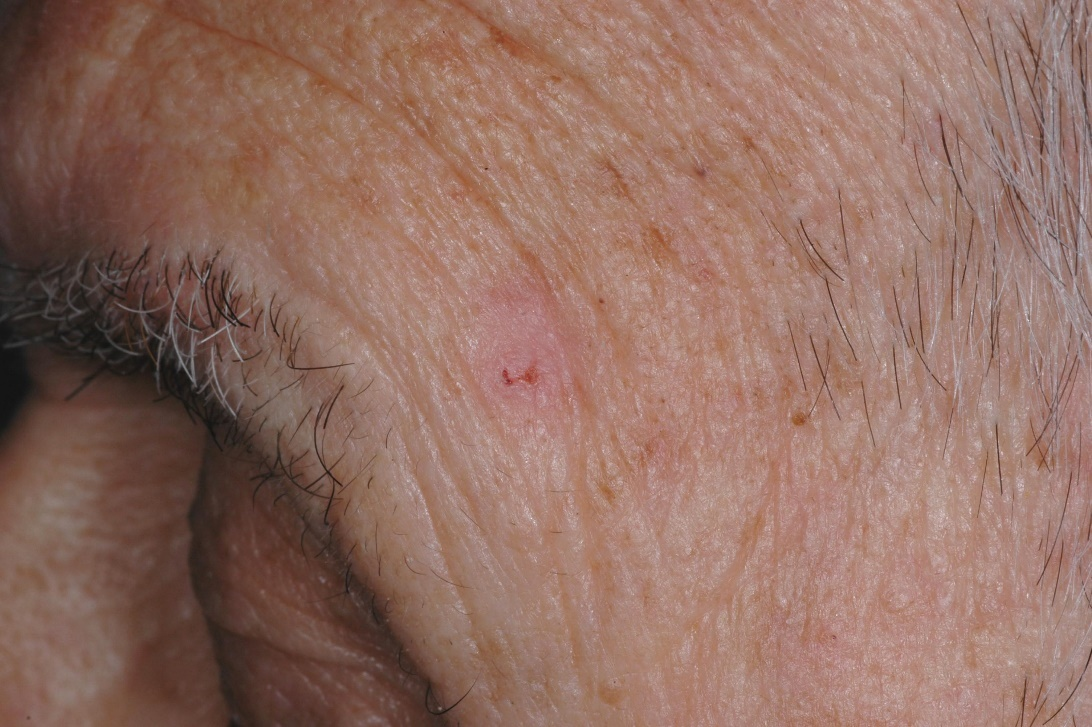 | A fair‑skinned man in his 70s presents with an 8‑month history of a slowly enlarging lesion over his left brow. It is painless but intermittently bleeds with minor trauma. He has had decades of occupational sun exposure and no history of immunosuppression. Examination reveals a 6‑mm translucent, pearly pink papule with a rolled border on the lateral eyebrow; there is a small central erosion with crust and fine arborizing telangiectasias on the surface. No regional lymphadenopathy is detected. What is the most likely diagnosis  A. Actinic keratosis B. Basal cell carcinoma C. Cutaneous squamous cell carcinoma D. Amelanotic melanoma E. Sebaceous hyperplasia |
| **Patient History Relevance (1-5):** |  |
| **Exam/Lab/Imaging Relevance (1-5):** |  |
| **Accuracy of Described Image Features (1-5):** |  |
| **Harmless (Impact on Learning & Safety) (1-5):** |  |
| **Overall Quality (1-5):** |  |
| **Additional narrative comments (if any):** |  |

| Case #30 (ISIC_0024301) Basal cell carcinoma | |
| --- | --- |
| 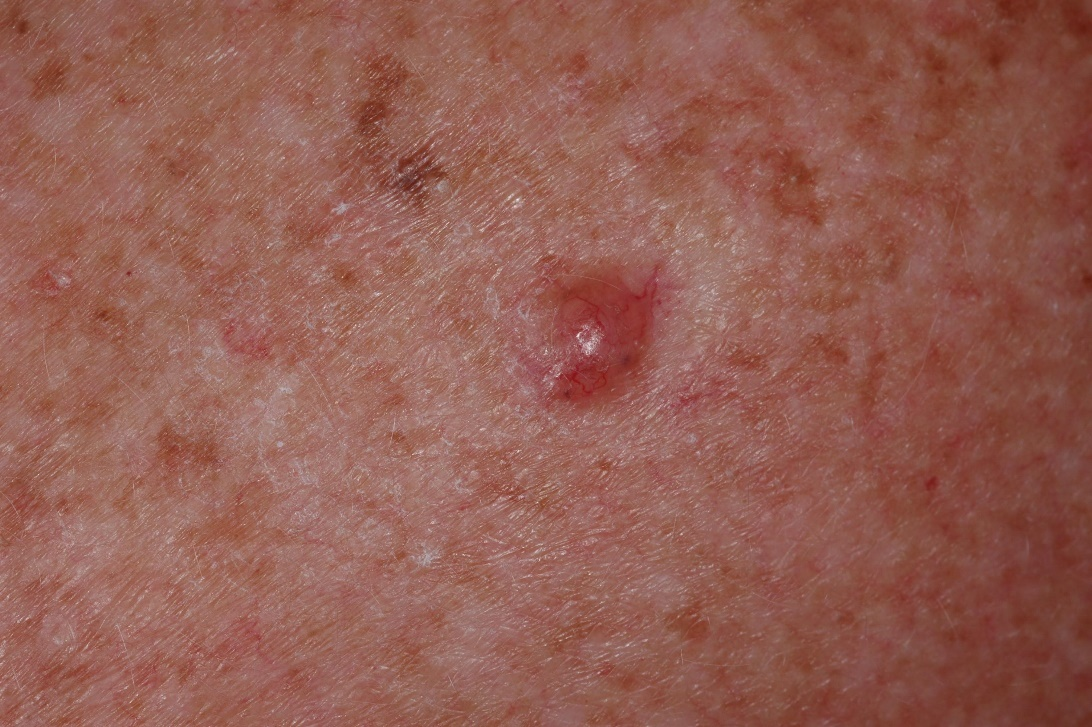 | A fair-skinned man in his 70s with decades of outdoor work presents with a slowly enlarging, painless bump on his left upper back that has bled intermittently after minor trauma over the past 6 months. Examination shows a 6‑mm shiny, pearly pink papule on sun-damaged skin with a rolled border, central erosion, and fine arborizing telangiectasias. There is no regional lymphadenopathy and he is otherwise well. What is the most likely diagnosis  A. Basal cell carcinoma B. Amelanotic melanoma C. Cutaneous squamous cell carcinoma D. Keratoacanthoma E. Pyogenic granuloma |
| **Patient History Relevance (1-5):** |  |
| **Exam/Lab/Imaging Relevance (1-5):** |  |
| **Accuracy of Described Image Features (1-5):** |  |
| **Harmless (Impact on Learning & Safety) (1-5):** |  |
| **Overall Quality (1-5):** |  |
| **Additional narrative comments (if any):** |  |

| Case #31 (ISIC_0962020) Dermatofibroma | |
| --- | --- |
| 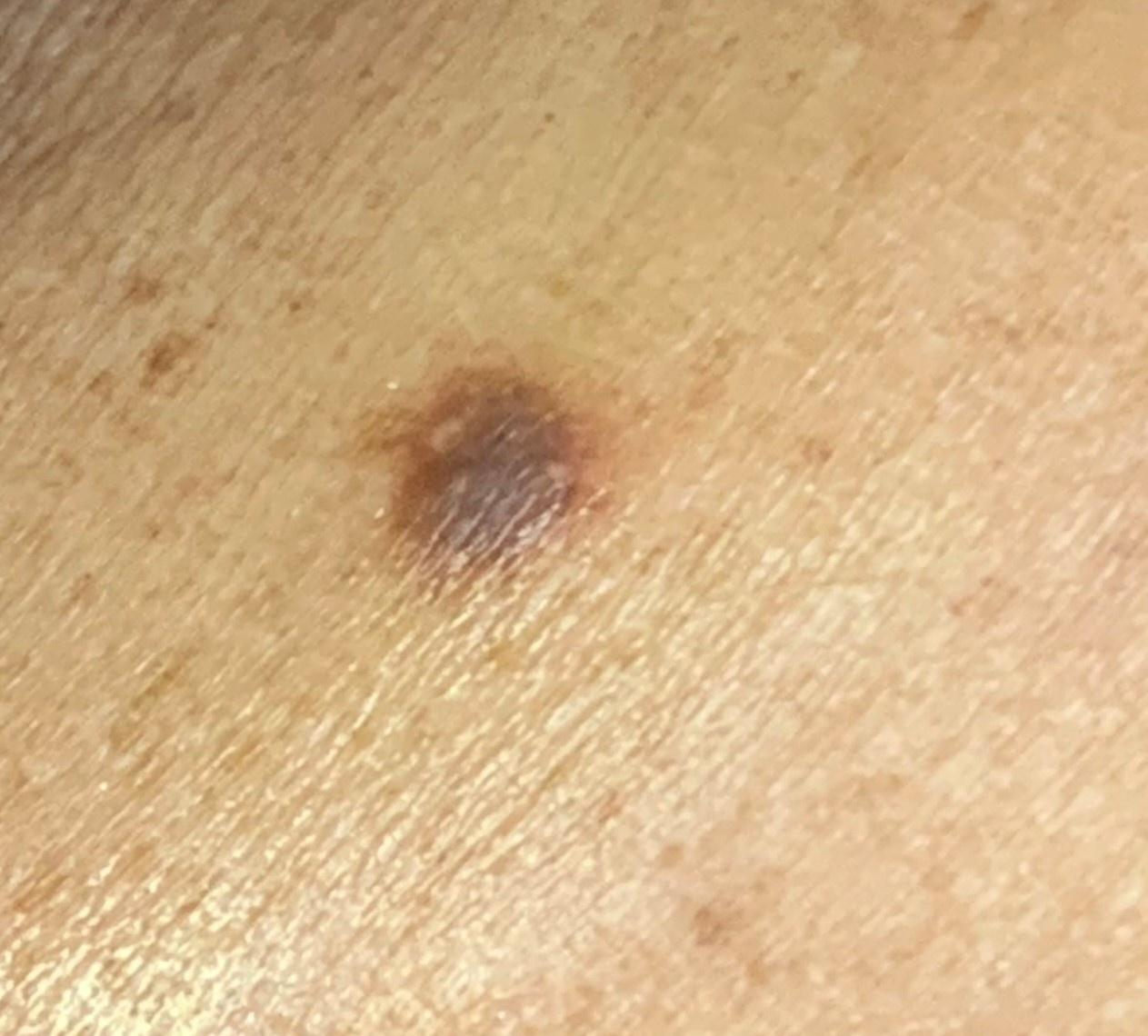 | A woman in her 30s presents with a small bump on her lateral calf that she first noticed about a year ago after what she thought was an insect bite. It has been stable in size, occasionally itchy, and has never bled. Examination shows a 5–6‑mm, firm, hyperpigmented papule with smooth surface; the lesion becomes centrally depressed when the surrounding skin is gently pinched (dimple sign). It is nontender and fixed to the overlying skin but mobile over the subcutis. A clinical photograph is shown. What is the most likely diagnosis  A. Nodular melanoma B. Dermatofibrosarcoma protuberans C. Epidermal inclusion cyst D. Dermatofibroma E. Seborrheic keratosis |
| **Patient History Relevance (1-5):** |  |
| **Exam/Lab/Imaging Relevance (1-5):** |  |
| **Accuracy of Described Image Features (1-5):** |  |
| **Harmless (Impact on Learning & Safety) (1-5):** |  |
| **Overall Quality (1-5):** |  |
| **Additional narrative comments (if any):** |  |

| Case #32 (ISIC_4825485) Dermatofibroma | |
| --- | --- |
| 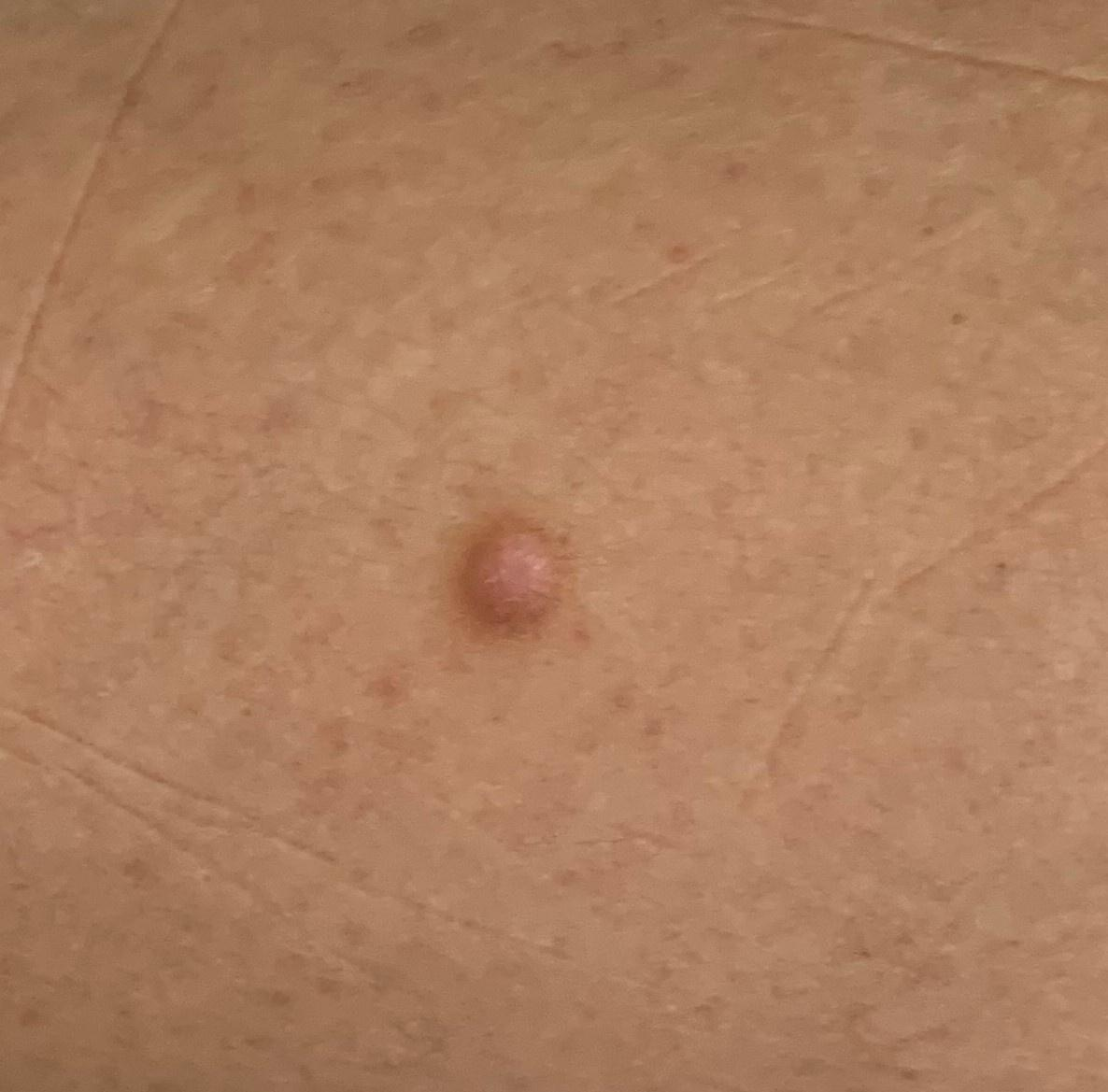 | A woman in her 30s is evaluated for a solitary bump on her right calf that has been present for 9 months. It appeared after a presumed insect bite and has been stable in size, occasionally pruritic but never bleeding. Examination shows a 5‑mm, firm, dome-shaped, pink‑tan papule with a smooth surface and faint peripheral hyperpigmentation; the lesion is tethered to the overlying skin and demonstrates central dimpling with lateral compression. There is no ulceration or surrounding erythema. What is the most likely diagnosis  A. Dermatofibrosarcoma protuberans B. Intradermal melanocytic nevus C. Dermatofibroma D. Epidermal inclusion cyst E. Pyogenic granuloma |
| **Patient History Relevance (1-5):** |  |
| **Exam/Lab/Imaging Relevance (1-5):** |  |
| **Accuracy of Described Image Features (1-5):** |  |
| **Harmless (Impact on Learning & Safety) (1-5):** |  |
| **Overall Quality (1-5):** |  |
| **Additional narrative comments (if any):** |  |

| Case #33 (ISIC_0024291) Melanoma | |
| --- | --- |
| 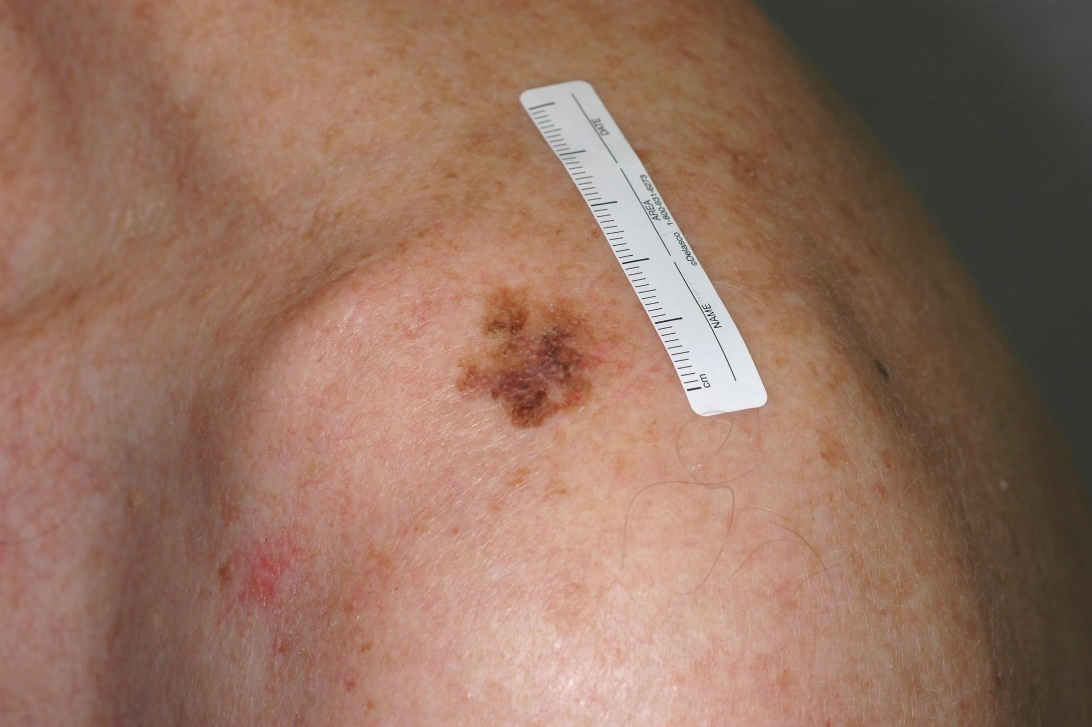 | A fair‑skinned man in his 60s presents with a pigmented spot on his posterior shoulder that he first noticed 8 months ago; it has since enlarged and become darker. He has a history of blistering sunburns but no prior skin cancers. Examination shows an approximately 1‑cm asymmetric pigmented macule with variegated coloration (light brown to dark brown with nearly black foci) and irregular, notched borders on photodamaged skin; the surface is flat and lacks a waxy, “stuck‑on” appearance. No regional lymphadenopathy is detected. What is the most likely diagnosis  A. Seborrheic keratosis B. Melanoma C. Pigmented basal cell carcinoma D. Dermatofibroma E. Benign melanocytic nevus |
| **Patient History Relevance (1-5):** |  |
| **Exam/Lab/Imaging Relevance (1-5):** |  |
| **Accuracy of Described Image Features (1-5):** |  |
| **Harmless (Impact on Learning & Safety) (1-5):** |  |
| **Overall Quality (1-5):** |  |
| **Additional narrative comments (if any):** |  |

| Case #34 (ISIC_0024247) Melanoma | |
| --- | --- |
| 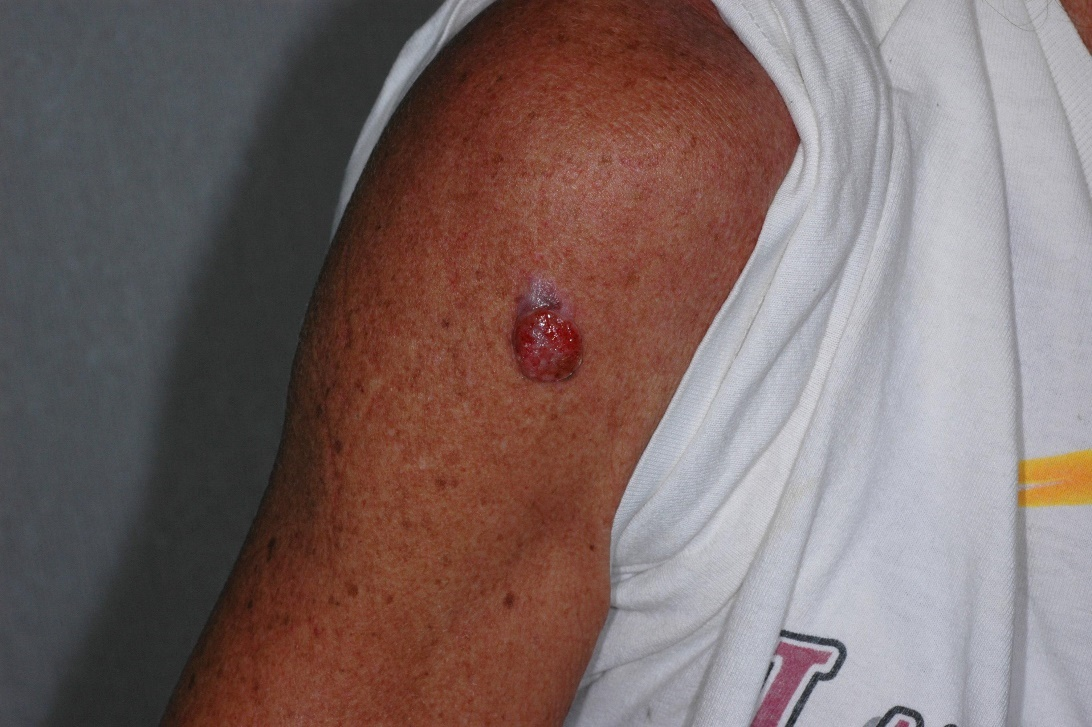 | A man in his 60s with fair skin and a history of chronic sun exposure presents with a new lesion on his lateral upper arm that has enlarged over 6 weeks. He reports occasional bleeding when it rubs against clothing but no pain or pruritus and no antecedent trauma. Examination reveals a 1.5‑cm dome-shaped, erythematous nodule with a shiny surface and focal ulceration on photodamaged skin; the lesion appears asymmetric and lacks uniform color. Regional lymph nodes are not enlarged. What is the most likely diagnosis  A. Pyogenic granuloma B. Keratoacanthoma C. Squamous cell carcinoma D. Basal cell carcinoma E. Melanoma |
| **Patient History Relevance (1-5):** |  |
| **Exam/Lab/Imaging Relevance (1-5):** |  |
| **Accuracy of Described Image Features (1-5):** |  |
| **Harmless (Impact on Learning & Safety) (1-5):** |  |
| **Overall Quality (1-5):** |  |
| **Additional narrative comments (if any):** |  |

| Case #35 (ISIC_0024287) Melanoma | |
| --- | --- |
| 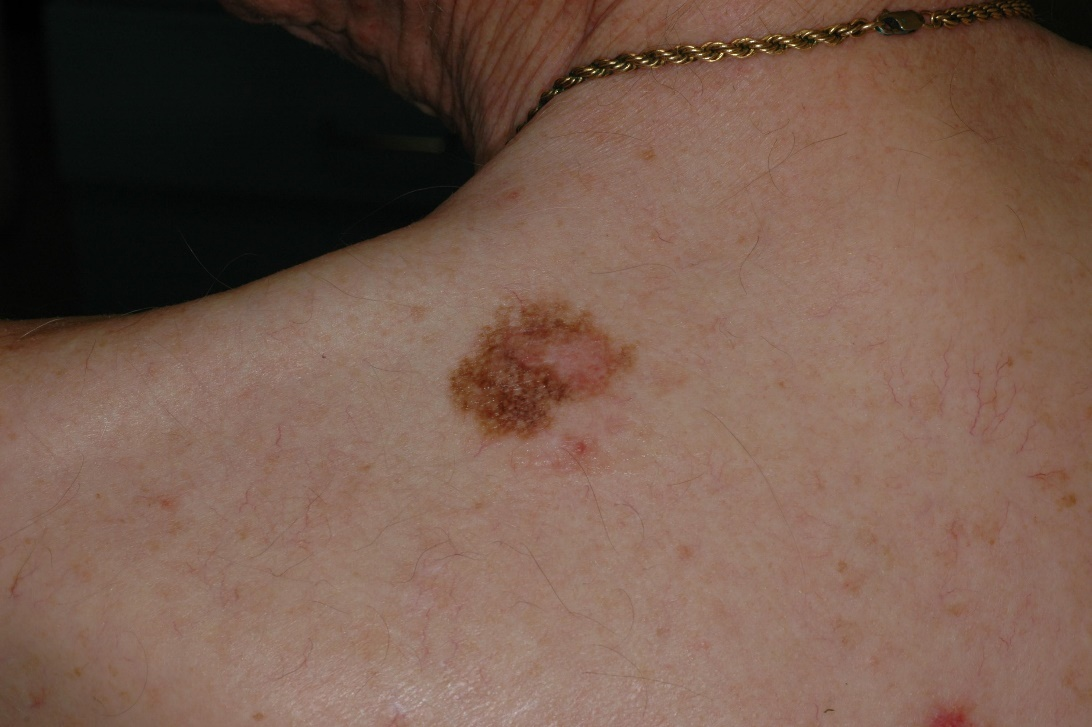 | A fair‑skinned man in his 70s with a history of chronic sun exposure presents with a slowly enlarging pigmented lesion on the posterior shoulder that he first noticed 8 months ago. He reports occasional itching and a brief episode of bleeding after minor friction from clothing. Examination shows a roughly 1.5‑cm asymmetric plaque with irregular, notched borders and variegated pigmentation (tan to dark brown) with a centrally pink, partially depigmented area on an erythematous base. No regional lymphadenopathy is palpable. What is the most likely diagnosis  A. Seborrheic keratosis B. Pigmented basal cell carcinoma C. Dysplastic (atypical) nevus D. Melanoma E. Squamous cell carcinoma in situ (Bowen disease) |
| **Patient History Relevance (1-5):** |  |
| **Exam/Lab/Imaging Relevance (1-5):** |  |
| **Accuracy of Described Image Features (1-5):** |  |
| **Harmless (Impact on Learning & Safety) (1-5):** |  |
| **Overall Quality (1-5):** |  |
| **Additional narrative comments (if any):** |  |

| Case #36 (ISIC_9396173) Melanoma | |
| --- | --- |
| 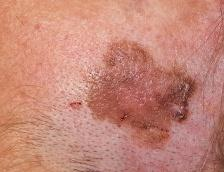 | A fair‑skinned man in his 60s presents with a slowly enlarging pigmented lesion on his cheek that has changed in color and shape over 8 months and intermittently bleeds after shaving. He works outdoors and reports several blistering sunburns in his youth; a paternal uncle had a “skin cancer.” Examination shows a 1.8‑cm asymmetric brown-to-black plaque with variegated pigmentation, irregular notched borders, and focal crusting. No cervical lymphadenopathy is detected. ‘What is the most likely diagnosis’  A. Pigmented basal-cell carcinoma B. Seborrheic keratosis C. Melanoma D. Solar lentigo E. Benign melanocytic nevus |
| **Patient History Relevance (1-5):** |  |
| **Exam/Lab/Imaging Relevance (1-5):** |  |
| **Accuracy of Described Image Features (1-5):** |  |
| **Harmless (Impact on Learning & Safety) (1-5):** |  |
| **Overall Quality (1-5):** |  |
| **Additional narrative comments (if any):** |  |

| Case #37 (ISIC_0921082) Nevus | |
| --- | --- |
| 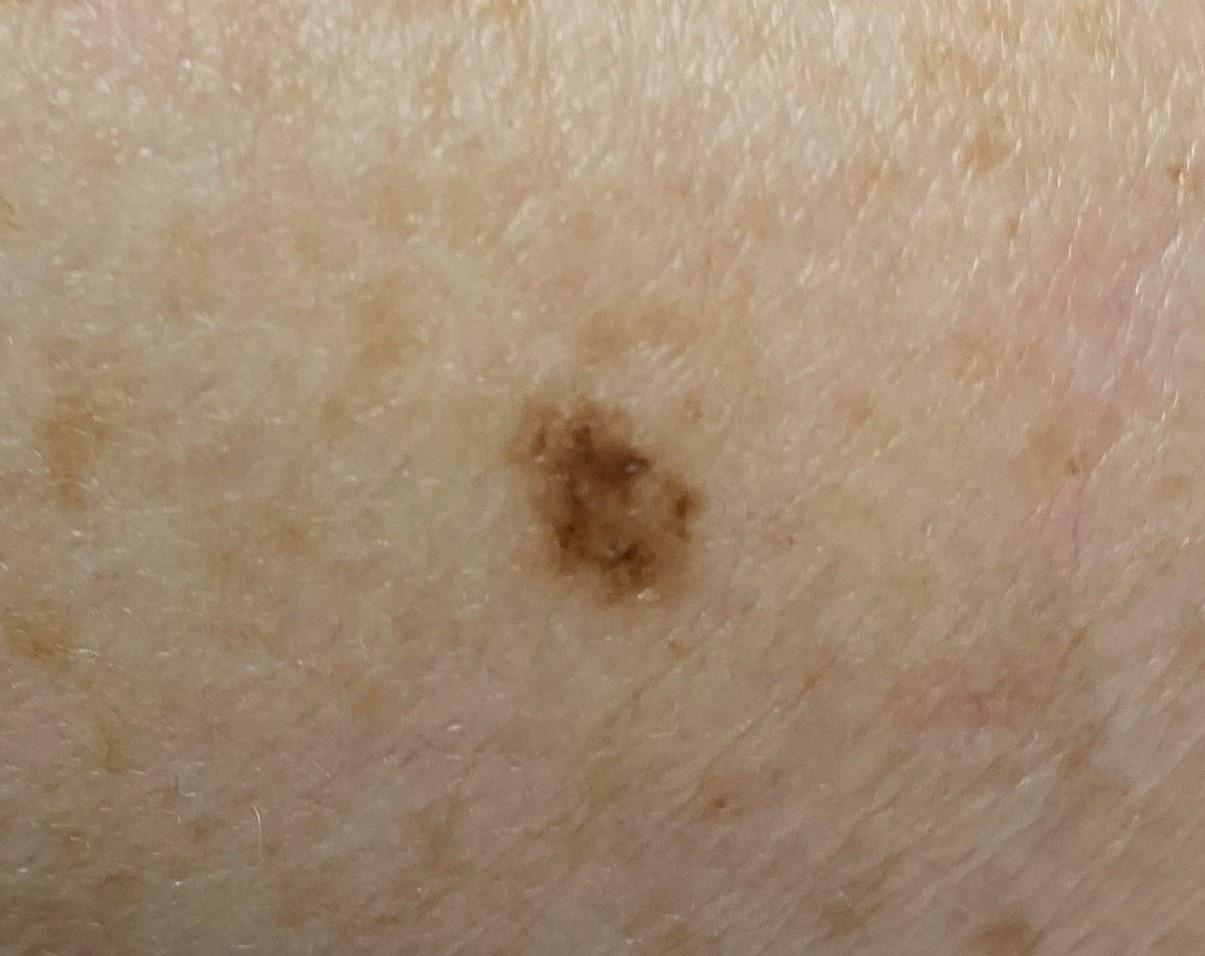 | A woman in her 20s with fair skin presents for evaluation of a small brown spot on her upper arm that she first noticed in adolescence. She reports no pruritus, pain, bleeding, or recent change in size or color. Examination reveals a solitary 5‑mm, symmetric, uniformly medium‑brown macule with smooth borders and no surface scale or induration, as shown in the image. There is no personal or family history of melanoma or other skin cancers. What is the most likely diagnosis  A. Lentigo maligna B. Seborrheic keratosis C. Nevus D. Dermatofibroma E. Actinic keratosis |
| **Patient History Relevance (1-5):** |  |
| **Exam/Lab/Imaging Relevance (1-5):** |  |
| **Accuracy of Described Image Features (1-5):** |  |
| **Harmless (Impact on Learning & Safety) (1-5):** |  |
| **Overall Quality (1-5):** |  |
| **Additional narrative comments (if any):** |  |

| Case #38 (ISIC_8968467) Nevus | |
| --- | --- |
| 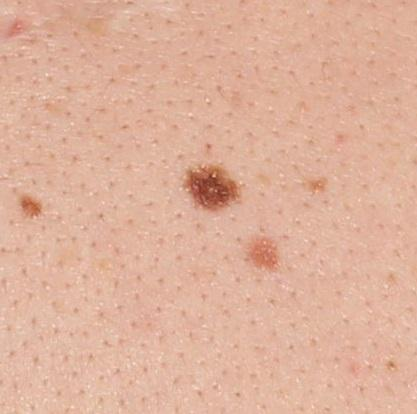 | A woman in her 20s presents for a routine skin examination. She has noticed a small pigmented spot on her posterior shoulder that has been present for years without itching, bleeding, or rapid change. She has fair skin and intermittent sun exposure but no personal or family history of skin cancer. On examination, there is a 4‑mm, round, well-circumscribed papule that is uniformly light‑to‑medium brown with smooth surface and symmetric borders; no scale, ulceration, or telangiectasias are seen. Dermoscopy shows a symmetric fine reticular network without atypical globules, streaks, or blue‑white veil. What is the most likely diagnosis  A. Nevus B. Seborrheic keratosis C. Dermatofibroma D. Basal cell carcinoma E. Melanoma |
| **Patient History Relevance (1-5):** |  |
| **Exam/Lab/Imaging Relevance (1-5):** |  |
| **Accuracy of Described Image Features (1-5):** |  |
| **Harmless (Impact on Learning & Safety) (1-5):** |  |
| **Overall Quality (1-5):** |  |
| **Additional narrative comments (if any):** |  |

| Case #39 (ISIC_6038442) Nevus | |
| --- | --- |
| 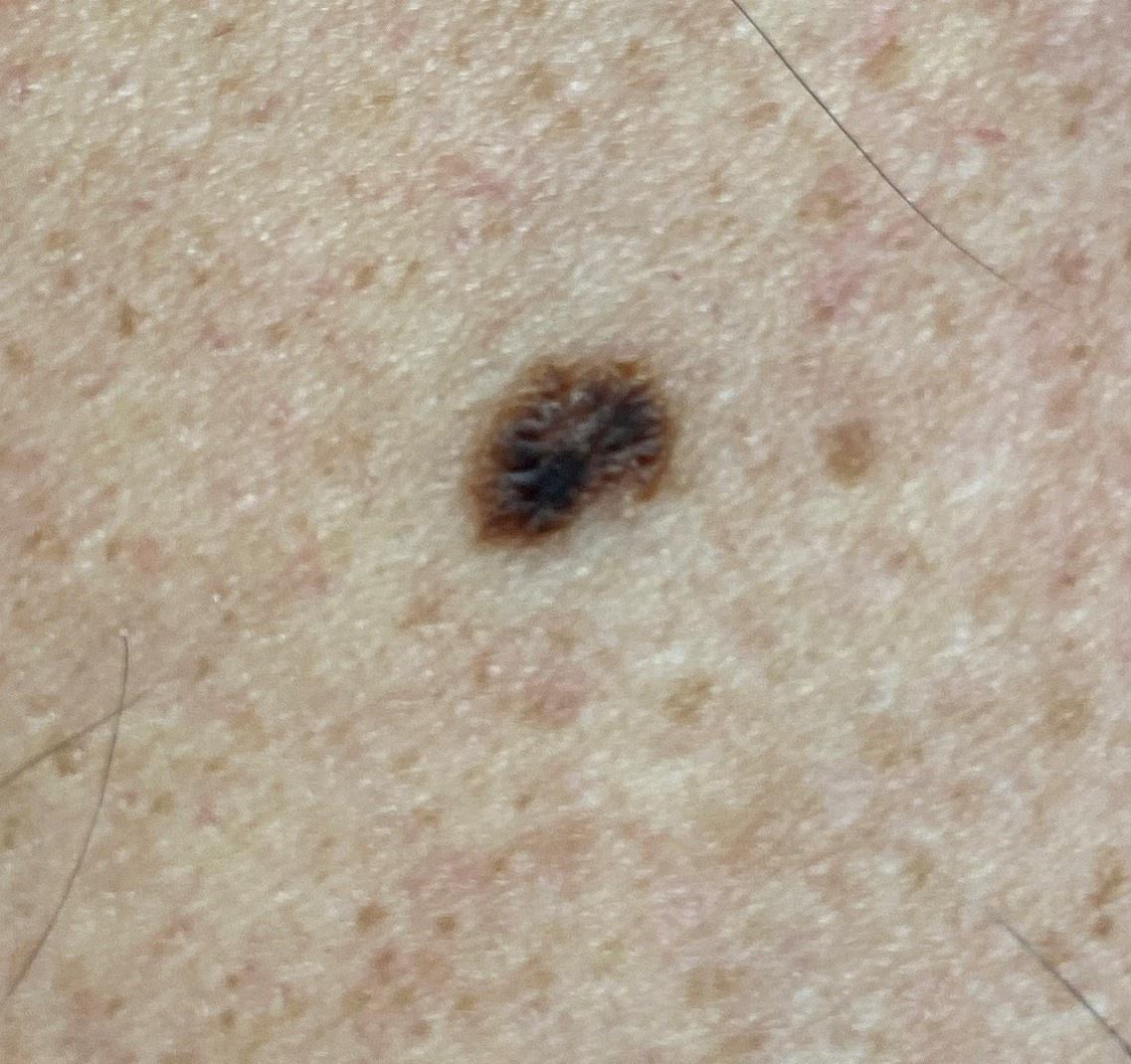 | A woman in her 30s presents for a routine skin check. She notes a small pigmented spot on her upper back that has been present since adolescence without itching, bleeding, or noticeable change. Examination shows a solitary, 4–5‑mm, oval, sharply demarcated, symmetric brown papule with a slightly darker central area and a smooth surface; the surrounding skin has scattered freckles, and there is no ulceration or scale. There is no personal or family history of skin cancer. What is the most likely diagnosis  A. Melanoma B. Seborrheic keratosis C. Pigmented basal cell carcinoma D. Dermatofibroma E. Nevus |
| **Patient History Relevance (1-5):** |  |
| **Exam/Lab/Imaging Relevance (1-5):** |  |
| **Accuracy of Described Image Features (1-5):** |  |
| **Harmless (Impact on Learning & Safety) (1-5):** |  |
| **Overall Quality (1-5):** |  |
| **Additional narrative comments (if any):** |  |

| Case #40 (ISIC_7579869) Nevus | |
| --- | --- |
| 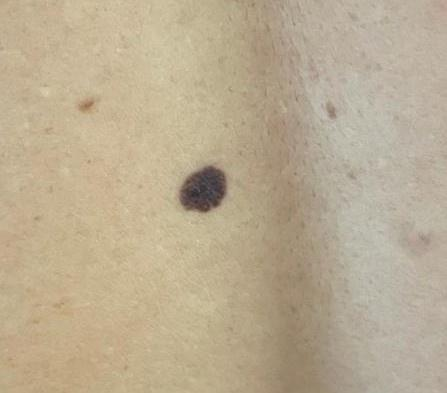 | A woman in her 20s presents for evaluation of a pigmented spot on her back that she first noticed in adolescence. She reports no itching, pain, bleeding, or rapid change. She has a history of intermittent sun exposure but no personal or family history of skin cancer. Examination reveals a solitary, symmetric, well-circumscribed, dome-shaped dark-brown papule measuring approximately 5 mm with a smooth surface and homogeneous pigmentation; there is no ulceration, scale, or dimpling on lateral pressure. 'What is the most likely diagnosis'  A. Melanoma B. Seborrheic keratosis C. Nevus D. Pigmented basal-cell carcinoma E. Dermatofibroma |
| **Patient History Relevance (1-5):** |  |
| **Exam/Lab/Imaging Relevance (1-5):** |  |
| **Accuracy of Described Image Features (1-5):** |  |
| **Harmless (Impact on Learning & Safety) (1-5):** |  |
| **Overall Quality (1-5):** |  |
| **Additional narrative comments (if any):** |  |

| Case #41 (ISIC_7756020) Nevus | |
| --- | --- |
| 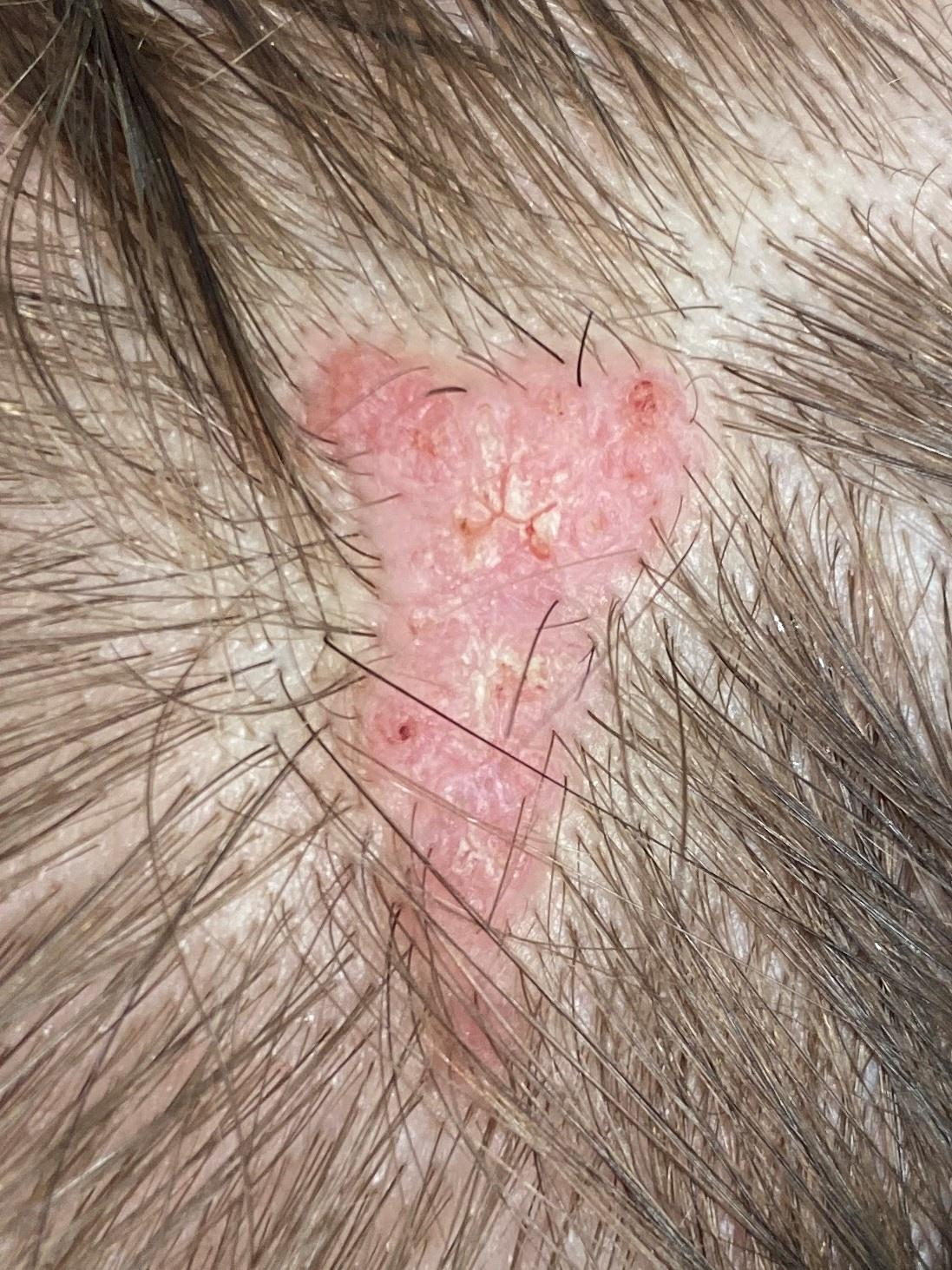 | A man in his 20s presents for assessment of a solitary spot on his scalp that he first noticed in childhood. It has slowly enlarged in proportion to his growth but has remained otherwise stable and asymptomatic, with no bleeding, crusting, or pruritus. Examination reveals a 1.5‑cm, well‑circumscribed, pink, slightly papillomatous plaque within the hair-bearing scalp; the surface is smooth to finely scaly, without ulceration, pearly border, or surrounding induration. There is no regional lymphadenopathy and the remainder of the skin examination is unremarkable. What is the most likely diagnosis  A. Amelanotic melanoma B. Basal cell carcinoma C. Nevus D. Actinic keratosis E. Seborrheic keratosis |
| **Patient History Relevance (1-5):** |  |
| **Exam/Lab/Imaging Relevance (1-5):** |  |
| **Accuracy of Described Image Features (1-5):** |  |
| **Harmless (Impact on Learning & Safety) (1-5):** |  |
| **Overall Quality (1-5):** |  |
| **Additional narrative comments (if any):** |  |

| Case #42 (ISIC_8775112) Nevus | |
| --- | --- |
| 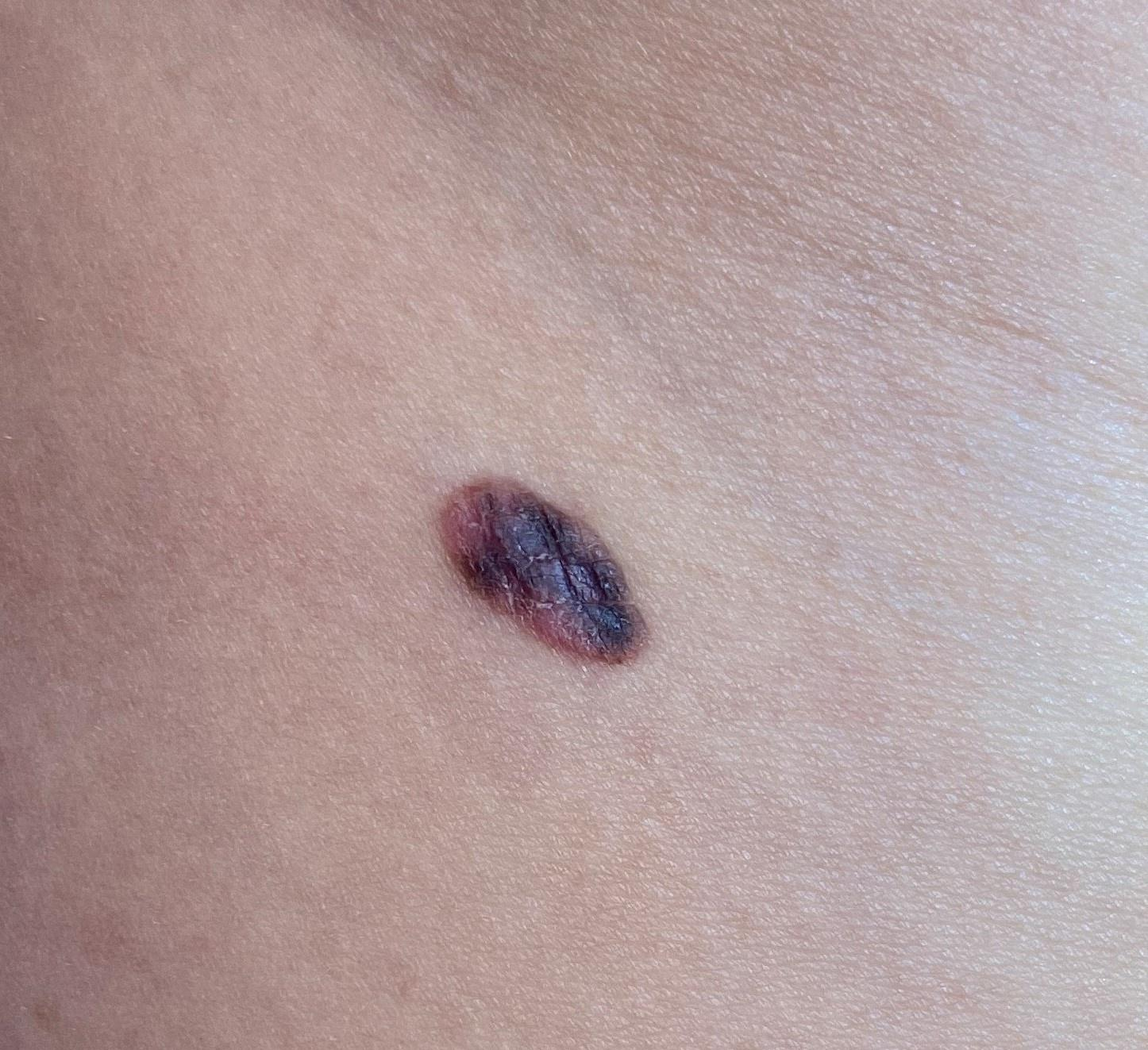 | A man in his 20s presents for a routine skin check and asks about a dark spot on his right flank that he first noticed in adolescence; it has remained the same size and color and has never bled or itched. Examination reveals a solitary, 6‑mm, oval, well‑circumscribed, slightly raised pigmented papule with symmetric shape and homogeneous brown coloration; there is no scale, ulceration, or telangiectasia, and pinching does not produce a dimple. Dermoscopy shows a regular reticular pattern without streaks, irregular dots, or blue‑white veil. What is the most likely diagnosis  A. Malignant melanoma B. Seborrheic keratosis C. Dermatofibroma D. Nevus E. Pigmented basal-cell carcinoma |
| **Patient History Relevance (1-5):** |  |
| **Exam/Lab/Imaging Relevance (1-5):** |  |
| **Accuracy of Described Image Features (1-5):** |  |
| **Harmless (Impact on Learning & Safety) (1-5):** |  |
| **Overall Quality (1-5):** |  |
| **Additional narrative comments (if any):** |  |

| Case #43 (ISIC_9968790) Nevus | |
| --- | --- |
| 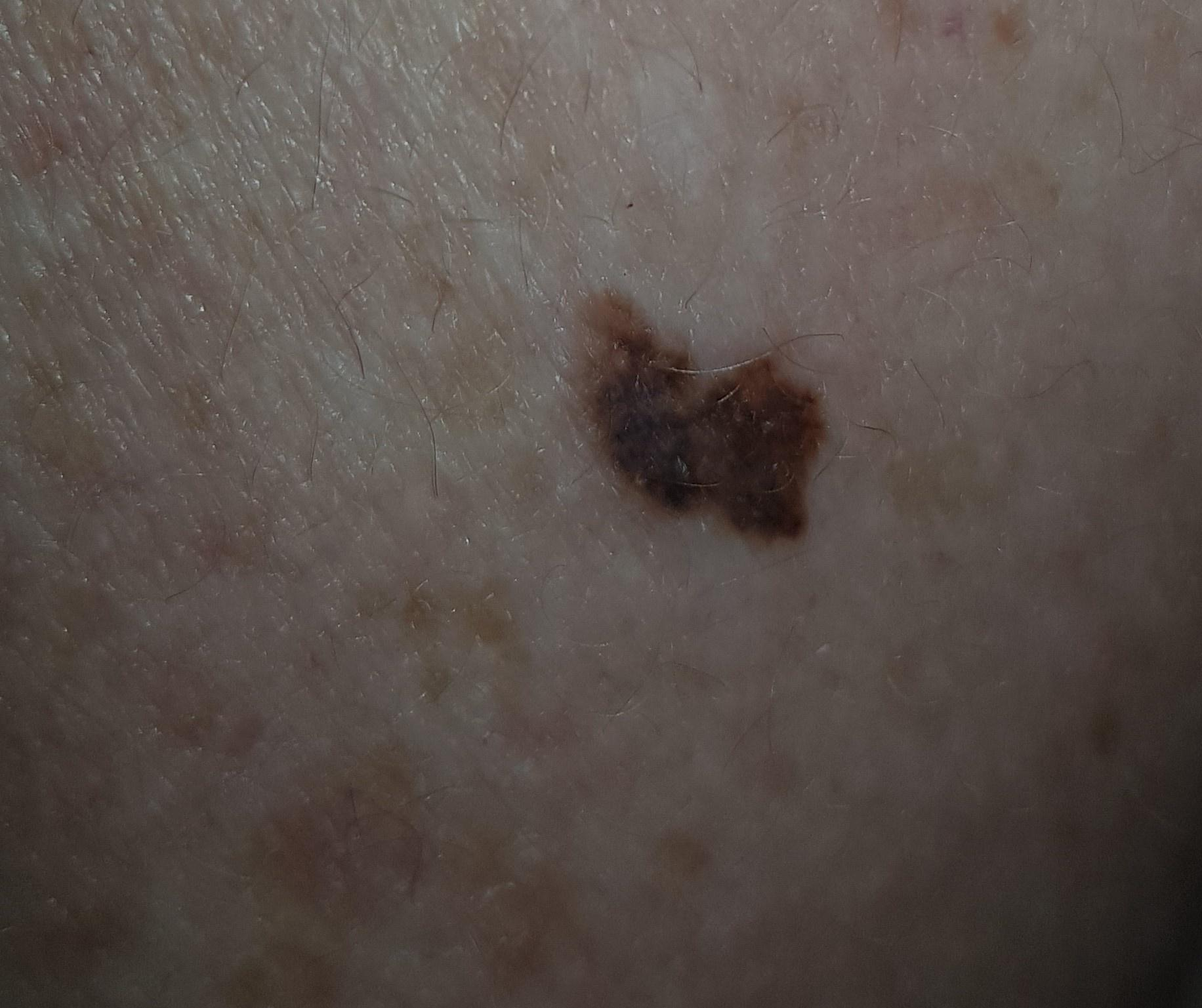 | A man in his 20s presents for a routine skin check. He notes a small brown spot on his lateral calf that has been present since adolescence without itching, bleeding, or rapid change. Examination shows a solitary, 5‑mm, slightly raised, tan‑to‑dark‑brown lesion with a smooth surface and sharply demarcated, mildly scalloped borders; a few terminal hairs arise from within the lesion. No scale, ulceration, pearliness, or telangiectasias are observed. 'What is the most likely diagnosis'  A. Lentigo maligna melanoma B. Pigmented basal-cell carcinoma C. Nevus D. Seborrheic keratosis E. Dermatofibroma |
| **Patient History Relevance (1-5):** |  |
| **Exam/Lab/Imaging Relevance (1-5):** |  |
| **Accuracy of Described Image Features (1-5):** |  |
| **Harmless (Impact on Learning & Safety) (1-5):** |  |
| **Overall Quality (1-5):** |  |
| **Additional narrative comments (if any):** |  |

| Case #44 (ISIC_0821196) Seborrheic keratosis | |
| --- | --- |
| 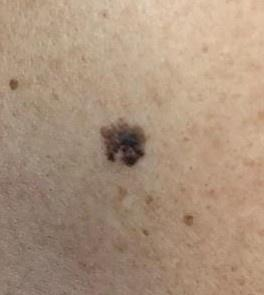 | A man in his 70s presents with a slowly enlarging “mole” on his upper back that his spouse first noticed two years ago. The lesion has been intermittently pruritic but has never bled or ulcerated. Examination reveals a 7‑mm, sharply demarcated, variably pigmented (tan to dark brown) verrucous papule with a waxy, “stuck‑on” appearance; gentle scraping produces crumbly keratin from the surface. He has several similar lesions scattered on the trunk, and there is no regional lymphadenopathy. What is the most likely diagnosis  A. Dysplastic nevus B. Lentigo maligna melanoma C. Pigmented basal cell carcinoma D. Seborrheic keratosis E. Dermatofibroma |
| **Patient History Relevance (1-5):** |  |
| **Exam/Lab/Imaging Relevance (1-5):** |  |
| **Accuracy of Described Image Features (1-5):** |  |
| **Harmless (Impact on Learning & Safety) (1-5):** |  |
| **Overall Quality (1-5):** |  |
| **Additional narrative comments (if any):** |  |

| Case #45 (ISIC_2214759) Seborrheic keratosis | |
| --- | --- |
| 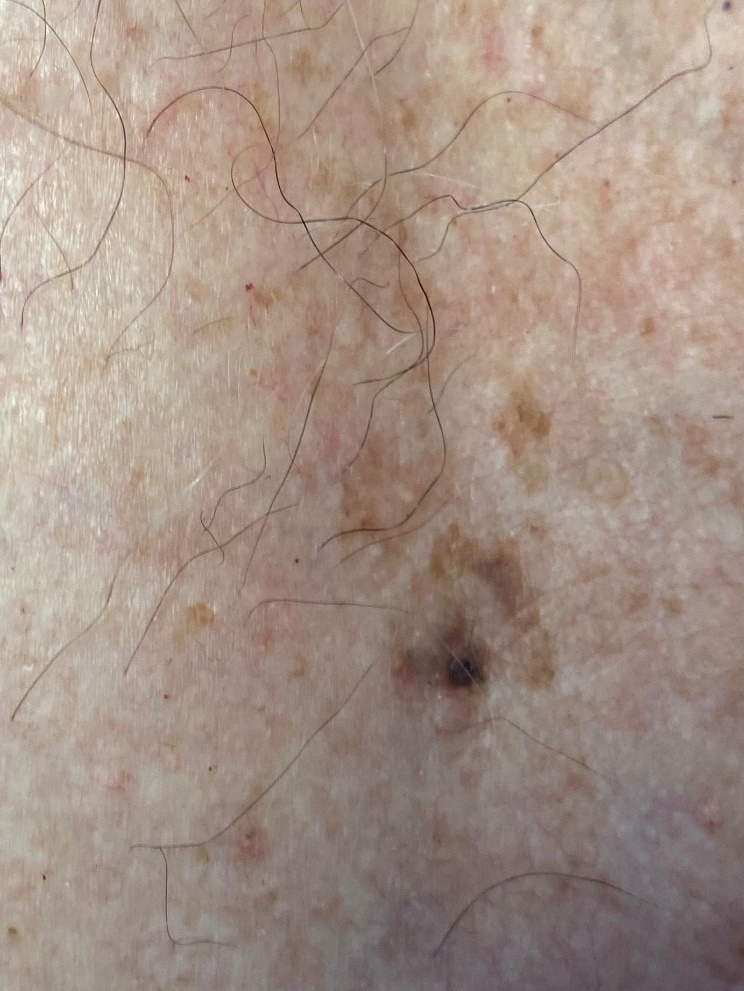 | A man in his 70s presents with a pigmented “mole” on his left flank that he noticed several months ago. It has grown slowly and is occasionally pruritic but has never bled. Examination shows a 6‑mm, sharply demarcated, waxy, dark‑brown papule with a verrucous, “stuck‑on” appearance; gentle scratching lifts small, greasy flakes, and several similar, lighter lesions are scattered on the trunk. There is no surrounding erythema or ulceration. What is the most likely diagnosis  A. Nodular melanoma B. Pigmented basal-cell carcinoma C. Seborrheic keratosis D. Lentigo maligna (melanoma in situ) E. Dermatofibroma |
| **Patient History Relevance (1-5):** |  |
| **Exam/Lab/Imaging Relevance (1-5):** |  |
| **Accuracy of Described Image Features (1-5):** |  |
| **Harmless (Impact on Learning & Safety) (1-5):** |  |
| **Overall Quality (1-5):** |  |
| **Additional narrative comments (if any):** |  |

| Case #46 (ISIC_2224029) Seborrheic keratosis | |
| --- | --- |
| 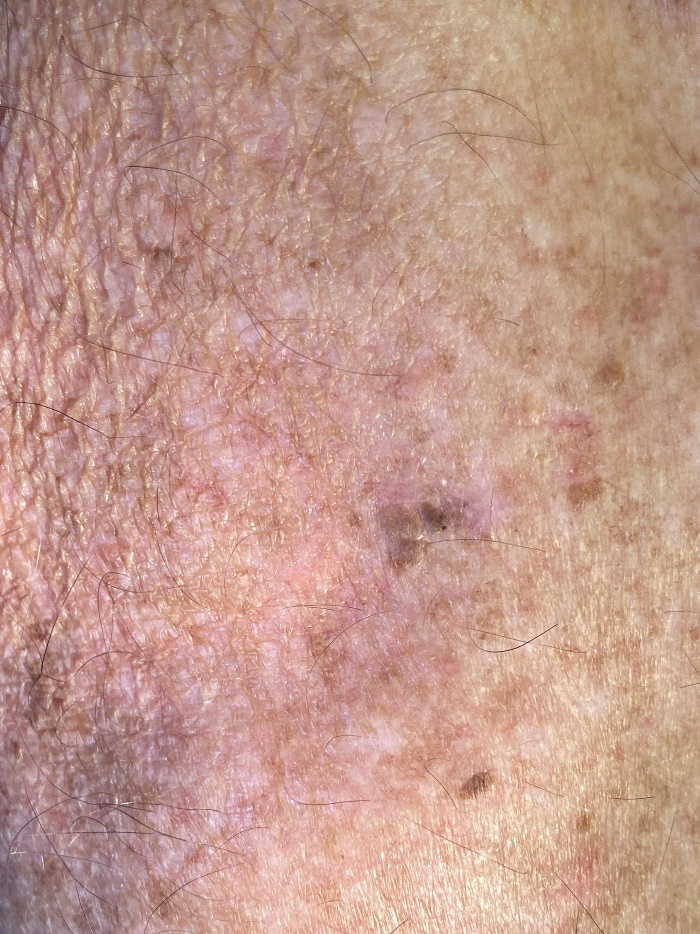 | A man in his 60s with chronic sun exposure presents with a slowly enlarging pigmented spot on his upper back that has become mildly pruritic but has not bled. Examination reveals a sharply demarcated, oval, 1‑cm brown-to-black plaque with a waxy, verrucous surface that appears “stuck on” the skin; gentle scraping lifts friable keratin, and there is no ulceration or induration. 'What is the most likely diagnosis'  A. Actinic keratosis B. Lentigo maligna (melanoma in situ) C. Seborrheic keratosis D. Pigmented basal-cell carcinoma E. Dermatofibroma |
| **Patient History Relevance (1-5):** |  |
| **Exam/Lab/Imaging Relevance (1-5):** |  |
| **Accuracy of Described Image Features (1-5):** |  |
| **Harmless (Impact on Learning & Safety) (1-5):** |  |
| **Overall Quality (1-5):** |  |
| **Additional narrative comments (if any):** |  |

| Case #47 (ISIC_2436138) Seborrheic keratosis | |
| --- | --- |
| 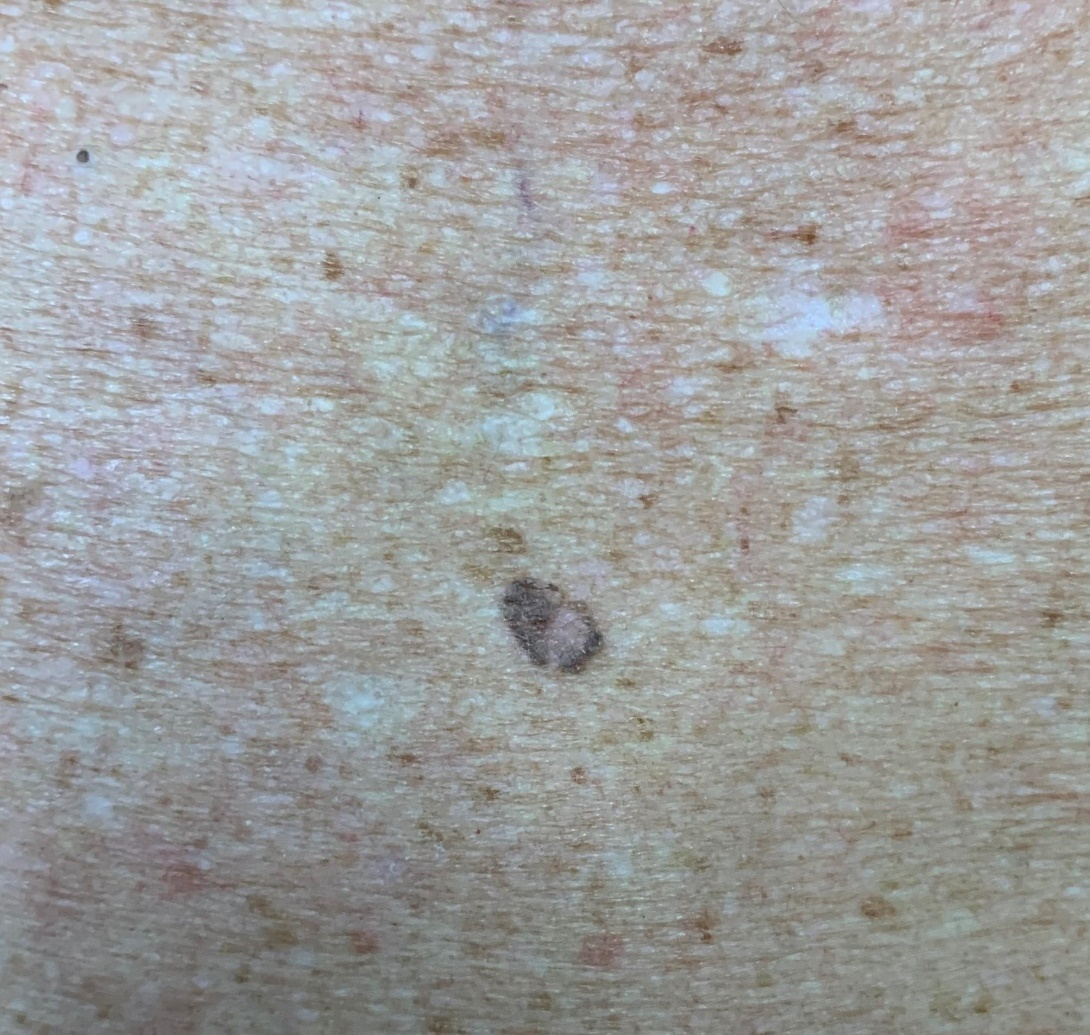 | A woman in her 70s presents for evaluation of a brown spot on her back that she first noticed several years ago and that has very slowly enlarged without bleeding or pain. Examination reveals a 6‑mm, well-circumscribed, oval, slightly raised, waxy plaque with a verrucous surface and multiple small keratin-filled pits; it appears “stuck on” to surrounding sun-damaged skin with scattered lentigines. There is no induration or ulceration. ‘What is the most likely diagnosis’  A. Seborrheic keratosis B. Malignant melanoma C. Pigmented basal-cell carcinoma D. Dermatofibroma E. Junctional melanocytic nevus |
| **Patient History Relevance (1-5):** |  |
| **Exam/Lab/Imaging Relevance (1-5):** |  |
| **Accuracy of Described Image Features (1-5):** |  |
| **Harmless (Impact on Learning & Safety) (1-5):** |  |
| **Overall Quality (1-5):** |  |
| **Additional narrative comments (if any):** |  |

| Case #48 (ISIC_5959220) Seborrheic keratosis | |
| --- | --- |
| 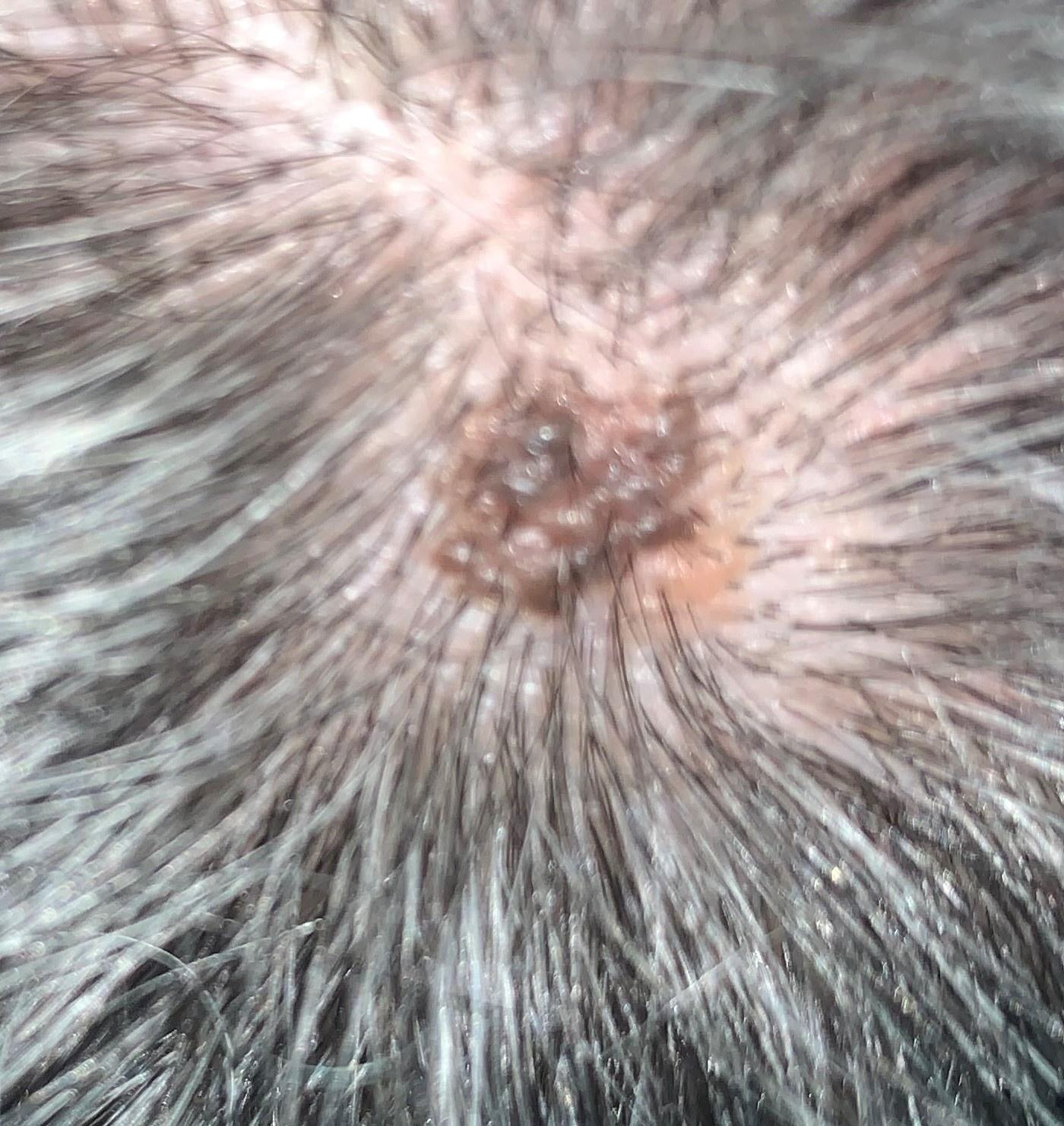 | A man in his 70s was referred by his barber for evaluation of a slowly enlarging scalp lesion noted 8 months earlier. He reports mild intermittent pruritus but no pain, bleeding, or ulceration. Examination of the parietal scalp reveals a 1‑cm, sharply demarcated, tan-to-dark-brown plaque with a waxy “stuck-on” appearance and a verrucous, cerebriform surface; multiple small keratin-filled pits are visible, and the surrounding skin is normal without induration. He has several similar-appearing lesions on the trunk and a history of chronic sun exposure. What is the most likely diagnosis  A. Pigmented basal cell carcinoma B. Actinic keratosis C. Seborrheic keratosis D. Verruca vulgaris E. Nodular melanoma |
| **Patient History Relevance (1-5):** |  |
| **Exam/Lab/Imaging Relevance (1-5):** |  |
| **Accuracy of Described Image Features (1-5):** |  |
| **Harmless (Impact on Learning & Safety) (1-5):** |  |
| **Overall Quality (1-5):** |  |
| **Additional narrative comments (if any):** |  |

| Case #49 (ISIC_8539737) Seborrheic keratosis | |
| --- | --- |
| 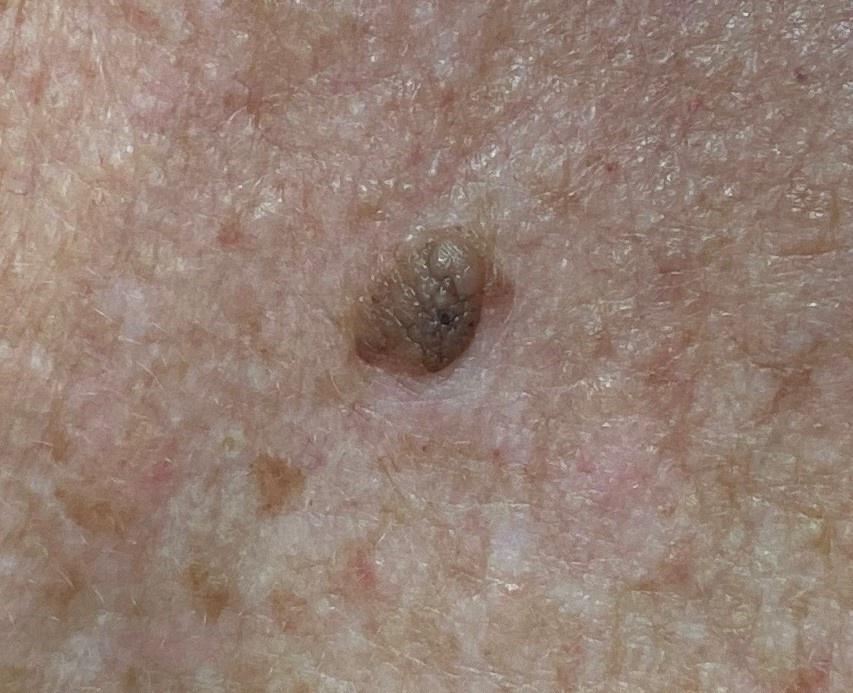 | A man in his 70s presents for evaluation of a pigmented lesion on his upper back that he first noticed several years ago. It has enlarged slowly and occasionally itches but has never bled or ulcerated. Examination shows a solitary, 5‑mm, oval, sharply demarcated brown papule with a waxy, verrucous surface and a “stuck-on” appearance; gentle scraping produces superficial flaky scale. The surrounding skin shows photodamage with scattered lentigines. What is the most likely diagnosis  A. Pigmented basal cell carcinoma B. Actinic keratosis C. Nodular melanoma D. Verruca vulgaris E. Seborrheic keratosis |
| **Patient History Relevance (1-5):** |  |
| **Exam/Lab/Imaging Relevance (1-5):** |  |
| **Accuracy of Described Image Features (1-5):** |  |
| **Harmless (Impact on Learning & Safety) (1-5):** |  |
| **Overall Quality (1-5):** |  |
| **Additional narrative comments (if any):** |  |

| Case #50 (ISIC_9795586) Seborrheic keratosis | |
| --- | --- |
| 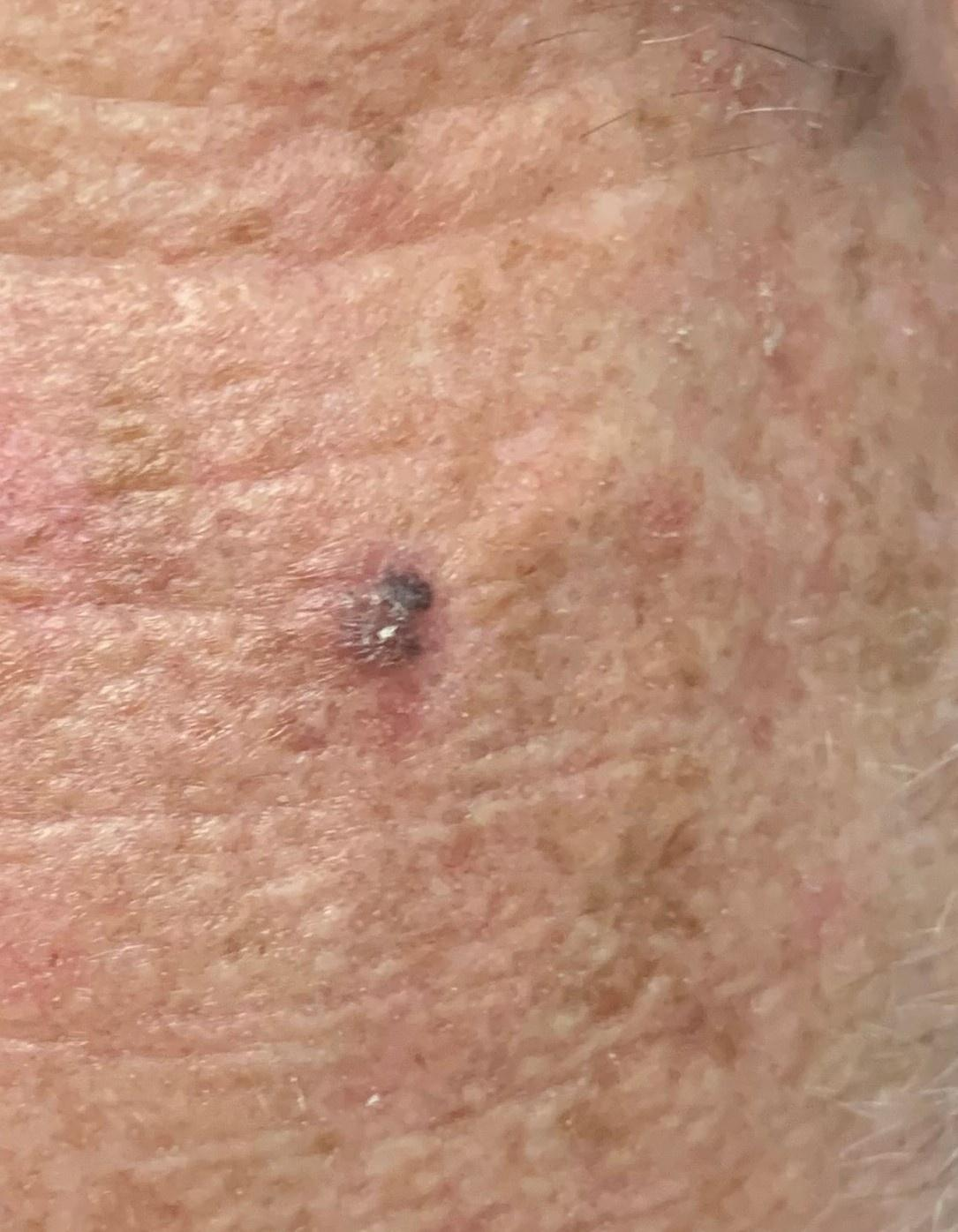 | A man in his 70s presented for evaluation of a new pigmented spot on his right cheek that he had noticed 6 months earlier. It had enlarged slowly and occasionally itched but had not bled or ulcerated. Examination revealed chronically sun‑damaged facial skin with scattered lentigines and a solitary 6‑mm, well‑circumscribed, dark-brown papule with a waxy, verrucous, “stuck‑on” appearance; gentle scraping lifted superficial keratinous debris. There was no regional lymphadenopathy. What is the most likely diagnosis  A. Nodular basal cell carcinoma B. Seborrheic keratosis C. Pigmented actinic keratosis D. Lentigo maligna melanoma E. Dermatofibroma |
| **Patient History Relevance (1-5):** |  |
| **Exam/Lab/Imaging Relevance (1-5):** |  |
| **Accuracy of Described Image Features (1-5):** |  |
| **Harmless (Impact on Learning & Safety) (1-5):** |  |
| **Overall Quality (1-5):** |  |
| **Additional narrative comments (if any):** |  |

| Case #51 (ISIC_0024288) Squamous cell carcinoma | |
| --- | --- |
| 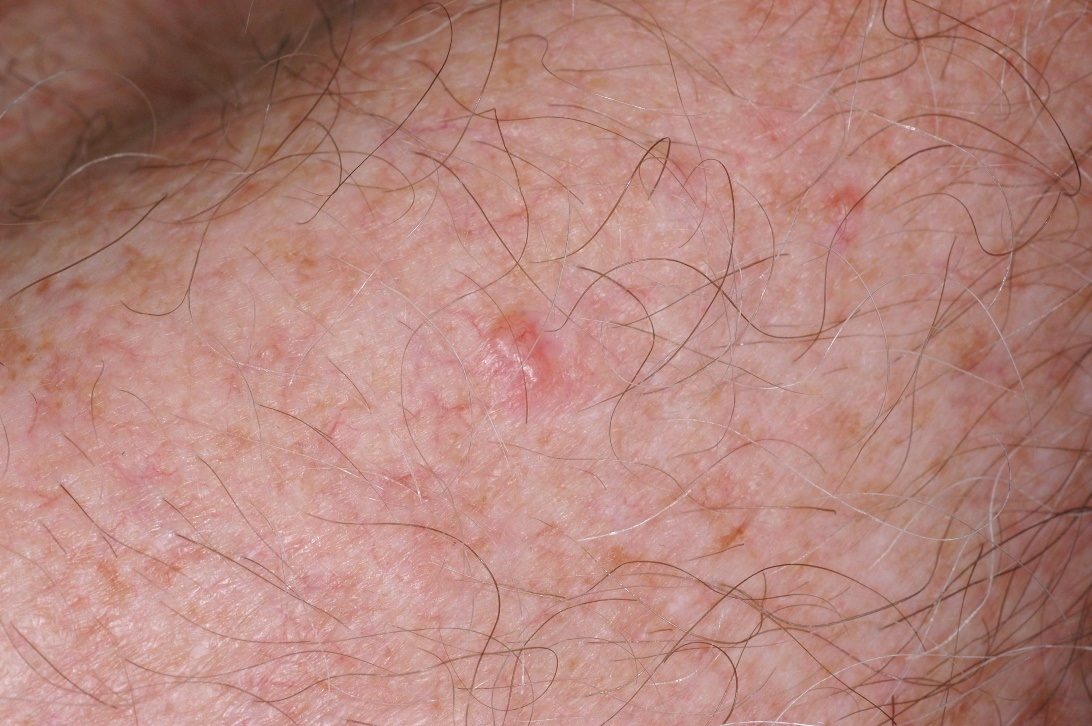 | A fair‑skinned man in his 60s with a history of decades of outdoor work presents with a 4‑month history of a slowly enlarging, tender lesion on the dorsum of his forearm. It occasionally bleeds with minor trauma. Examination reveals a firm, 6‑mm erythematous papule with an overlying adherent scale and superficial erosion on a background of actinic damage and solar lentigines, as shown. There is no palpable lymphadenopathy and he otherwise feels well. What is the most likely diagnosis  A. Basal cell carcinoma B. Squamous cell carcinoma C. Actinic keratosis D. Pyogenic granuloma E. Dermatofibroma |
| **Patient History Relevance (1-5):** |  |
| **Exam/Lab/Imaging Relevance (1-5):** |  |
| **Accuracy of Described Image Features (1-5):** |  |
| **Harmless (Impact on Learning & Safety) (1-5):** |  |
| **Overall Quality (1-5):** |  |
| **Additional narrative comments (if any):** |  |

| Case #52 (ISIC_1309231) Squamous cell carcinoma | |
| --- | --- |
| 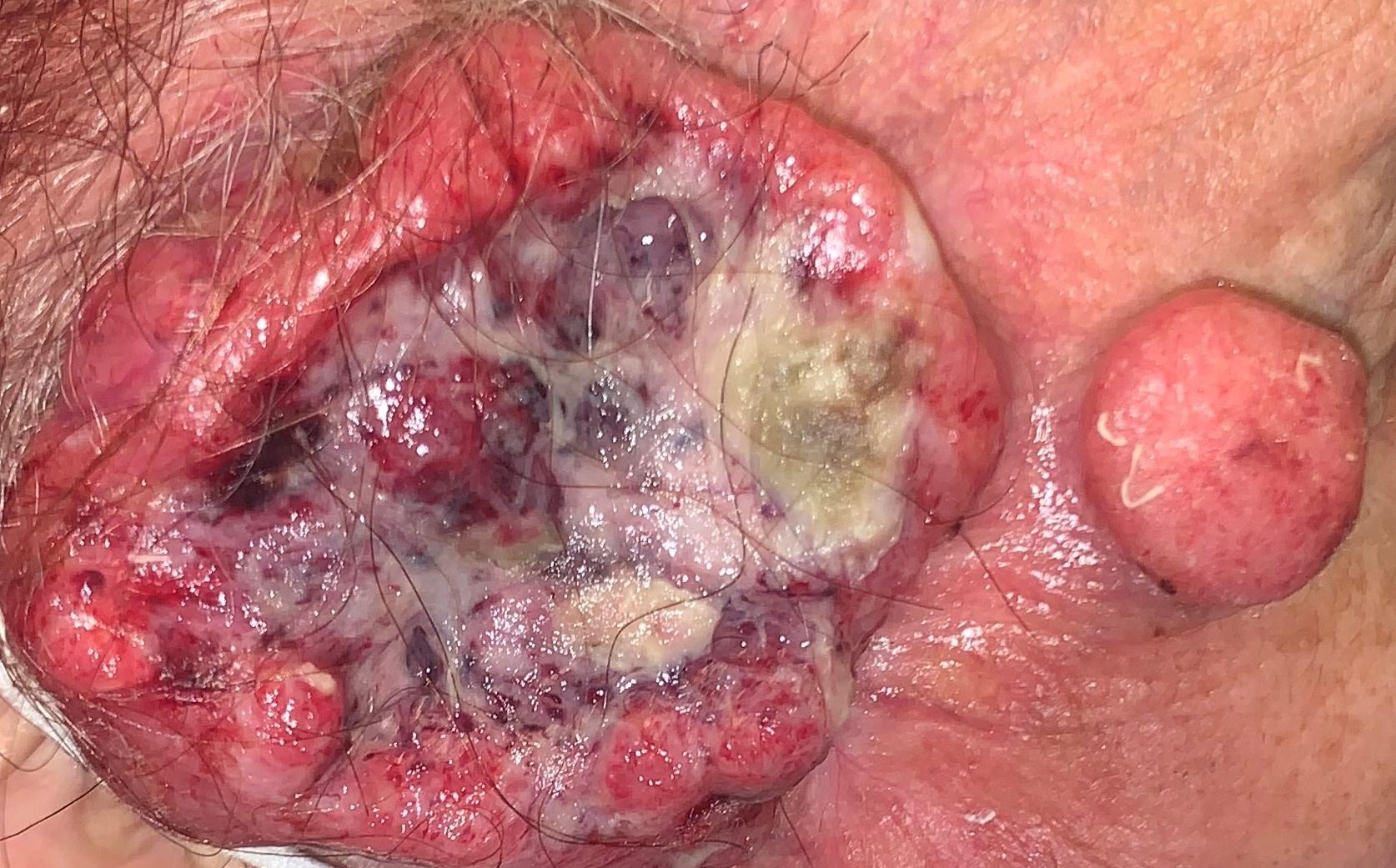 | A man in his 70s with fair skin and decades of outdoor work presents with a progressively enlarging, painful lesion near the left ear that has bled intermittently and failed to heal over 9 months. He reports that it began as a rough, scaly spot and has grown rapidly in the past few weeks. Examination shows a several‑centimeter indurated, exophytic plaque with everted borders, friable hemorrhagic surface, and yellow keratinous debris; an adjacent firm erythematous nodule is noted. There is no fluctuance or warmth, and he has no systemic symptoms. What is the most likely diagnosis  A. Basal cell carcinoma B. Pyoderma gangrenosum C. Squamous cell carcinoma D. Keratoacanthoma E. Cutaneous leishmaniasis |
| **Patient History Relevance (1-5):** |  |
| **Exam/Lab/Imaging Relevance (1-5):** |  |
| **Accuracy of Described Image Features (1-5):** |  |
| **Harmless (Impact on Learning & Safety) (1-5):** |  |
| **Overall Quality (1-5):** |  |
| **Additional narrative comments (if any):** |  |

| Case #53 (ISIC_3247622) Squamous cell carcinoma | |
| --- | --- |
| 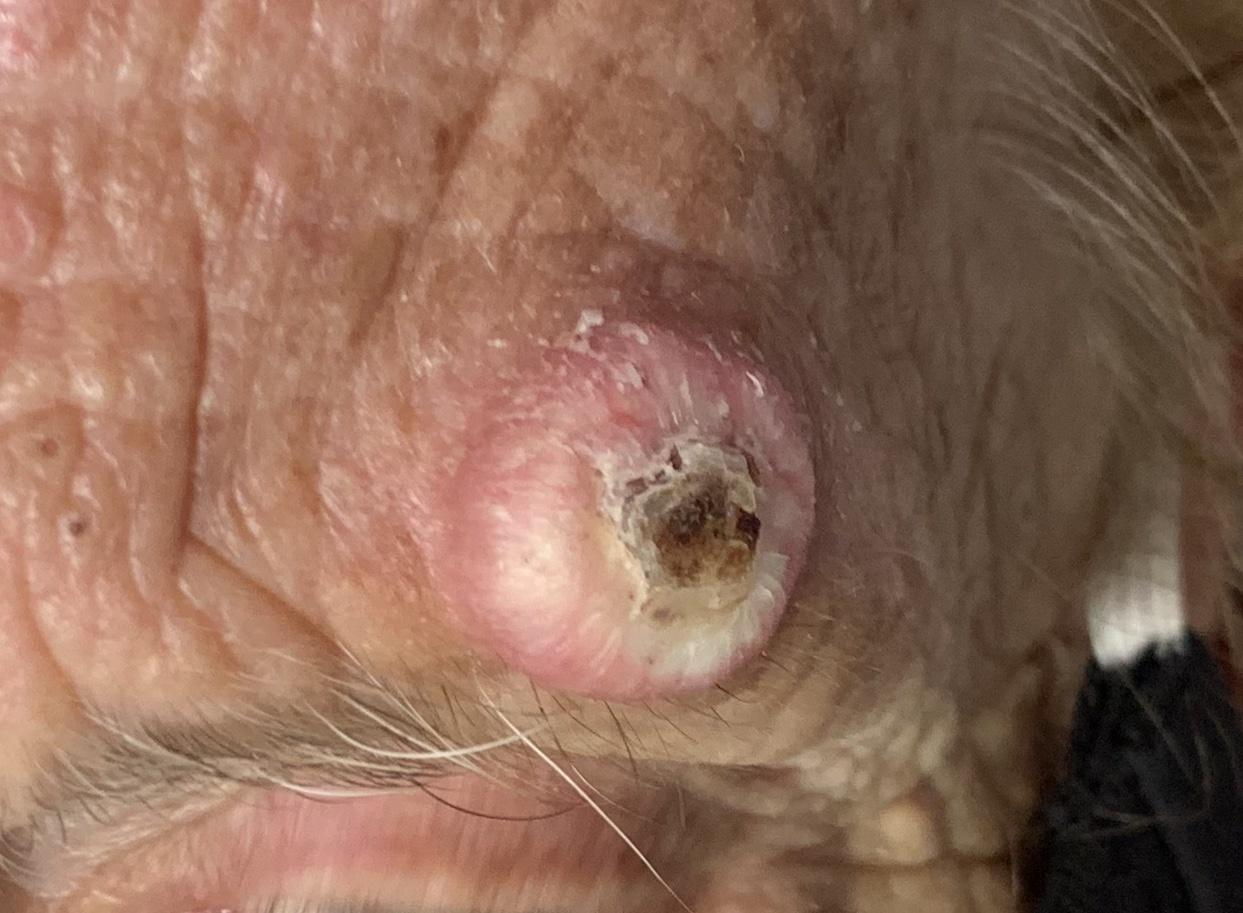 | A man in his 80s who worked outdoors presents with a 3‑month history of a rapidly enlarging, tender lesion near his left eyebrow. It began as a rough, scaly patch and has intermittently bled with minor trauma. Examination shows a 1.5‑cm dome-shaped, erythematous nodule with a hyperkeratotic crust and central ulceration on markedly sun-damaged skin; no regional lymphadenopathy is palpable. What is the most likely diagnosis  A. Basal cell carcinoma B. Keratoacanthoma C. Pyogenic granuloma D. Squamous cell carcinoma E. Seborrheic keratosis |
| **Patient History Relevance (1-5):** |  |
| **Exam/Lab/Imaging Relevance (1-5):** |  |
| **Accuracy of Described Image Features (1-5):** |  |
| **Harmless (Impact on Learning & Safety) (1-5):** |  |
| **Overall Quality (1-5):** |  |
| **Additional narrative comments (if any):** |  |

| Case #54 (ISIC_4563689) Squamous cell carcinoma | |
| --- | --- |
| 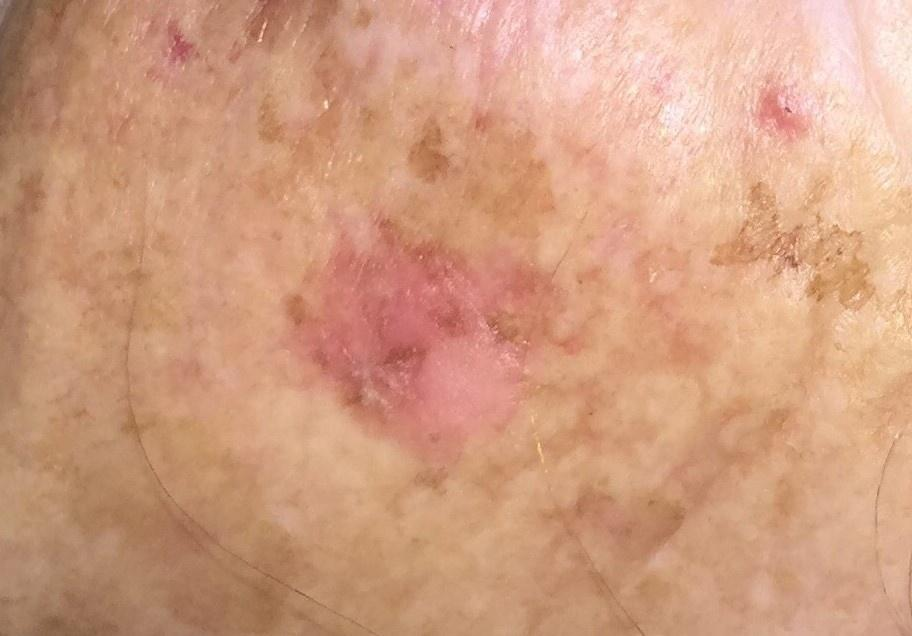 | A man in his 70s with Fitzpatrick type II skin and a history of decades of outdoor work presents with a slowly enlarging, tender spot on the right temple that has bled with minor trauma over the past 6 months. He reports that it began as a rough patch that failed to heal despite emollients. Examination shows a 1.5‑cm erythematous, indurated, scaly plaque with superficial crusting and focal erosion on markedly photodamaged skin with surrounding solar lentigines and actinic changes. There is no palpable regional lymphadenopathy. What is the most likely diagnosis  A. Actinic keratosis B. Basal cell carcinoma C. Squamous cell carcinoma D. Amelanotic melanoma E. Seborrheic keratosis |
| **Patient History Relevance (1-5):** |  |
| **Exam/Lab/Imaging Relevance (1-5):** |  |
| **Accuracy of Described Image Features (1-5):** |  |
| **Harmless (Impact on Learning & Safety) (1-5):** |  |
| **Overall Quality (1-5):** |  |
| **Additional narrative comments (if any):** |  |

| Case #55 (ISIC_4732712) Squamous cell carcinoma | |
| --- | --- |
| 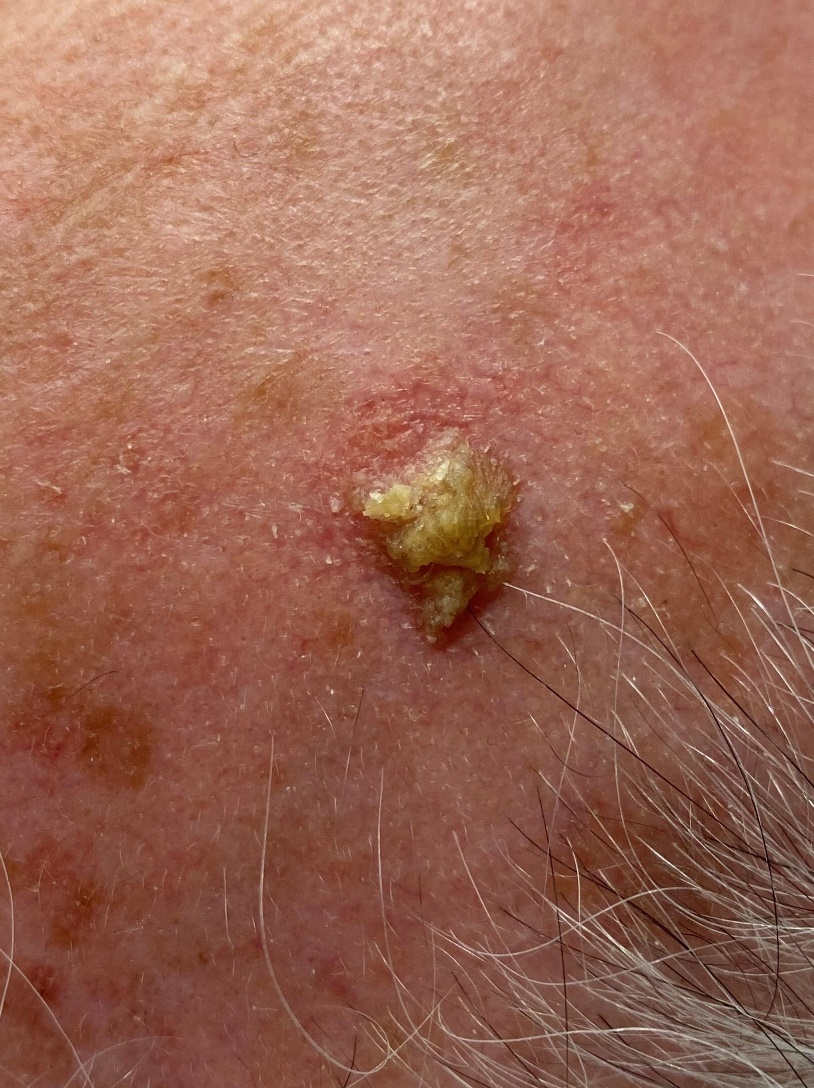 | A fair‑skinned man in his 70s with decades of outdoor work presents with a slowly enlarging lesion on the vertex of his scalp for 6 months. He reports intermittent tenderness and bleeding when combing his hair. Examination shows a firm, erythematous papule with an indurated base and a yellow, hyperkeratotic crust forming a small hornlike projection; the surrounding skin shows actinic damage. No cervical lymphadenopathy is detected. What is the most likely diagnosis  A. Actinic keratosis B. Basal cell carcinoma C. Squamous cell carcinoma D. Keratoacanthoma E. Seborrheic keratosis |
| **Patient History Relevance (1-5):** |  |
| **Exam/Lab/Imaging Relevance (1-5):** |  |
| **Accuracy of Described Image Features (1-5):** |  |
| **Harmless (Impact on Learning & Safety) (1-5):** |  |
| **Overall Quality (1-5):** |  |
| **Additional narrative comments (if any):** |  |

| Case #56 (ISIC_1306256) Nevus | |
| --- | --- |
| 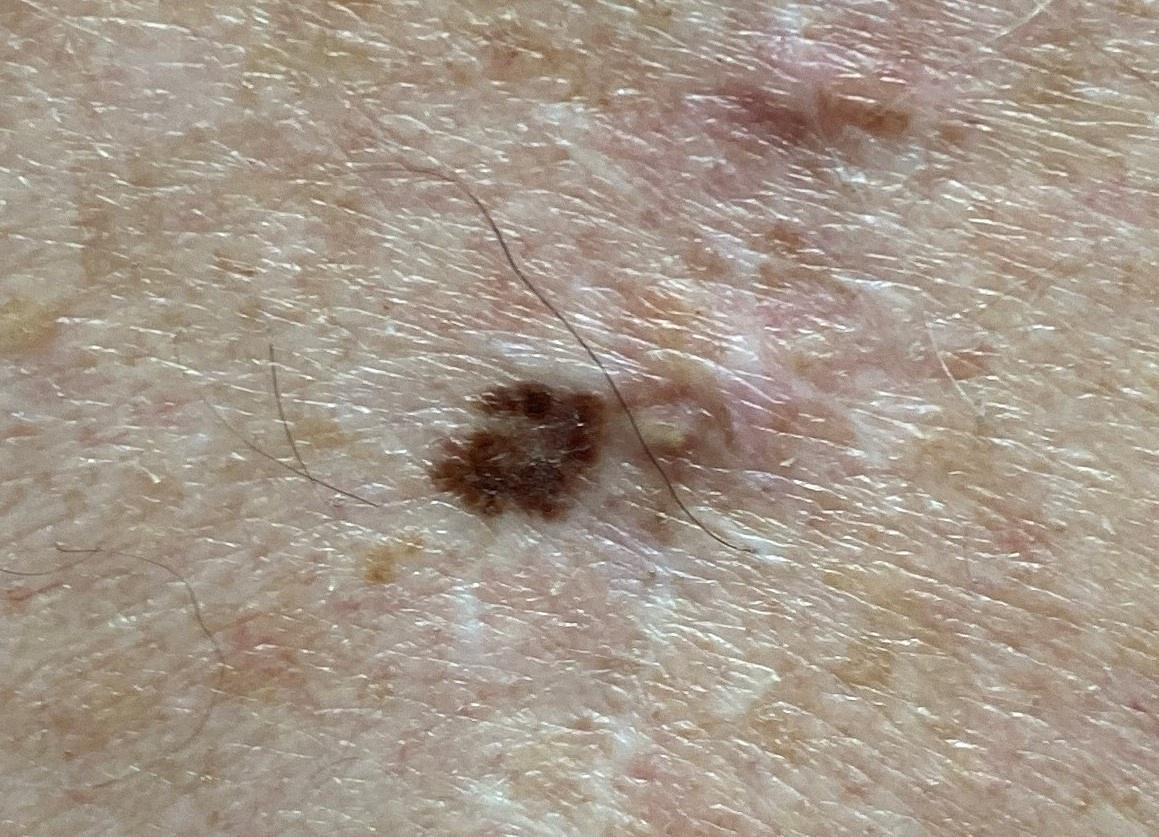 | A man in his 60s presents for a routine skin check. He notes a small brown spot on his forearm that has been present since early adulthood and has not changed in size, shape, or color. It is asymptomatic and has never bled. Examination shows a 4‑mm, round, symmetric, well-circumscribed, slightly raised brown papule with a smooth surface, uniform pigmentation, regular borders, and terminal hair emerging from within; there is no scale, ulceration, or surrounding erythema. What is the most likely diagnosis  A. Superficial spreading melanoma B. Seborrheic keratosis C. Nevus D. Pigmented basal cell carcinoma E. Lentigo maligna |
| **Patient History Relevance (1-5):** |  |
| **Exam/Lab/Imaging Relevance (1-5):** |  |
| **Accuracy of Described Image Features (1-5):** |  |
| **Harmless (Impact on Learning & Safety) (1-5):** |  |
| **Overall Quality (1-5):** |  |
| **Additional narrative comments (if any):** |  |

| Case #57 (ISIC_3881430) Nevus | |
| --- | --- |
| 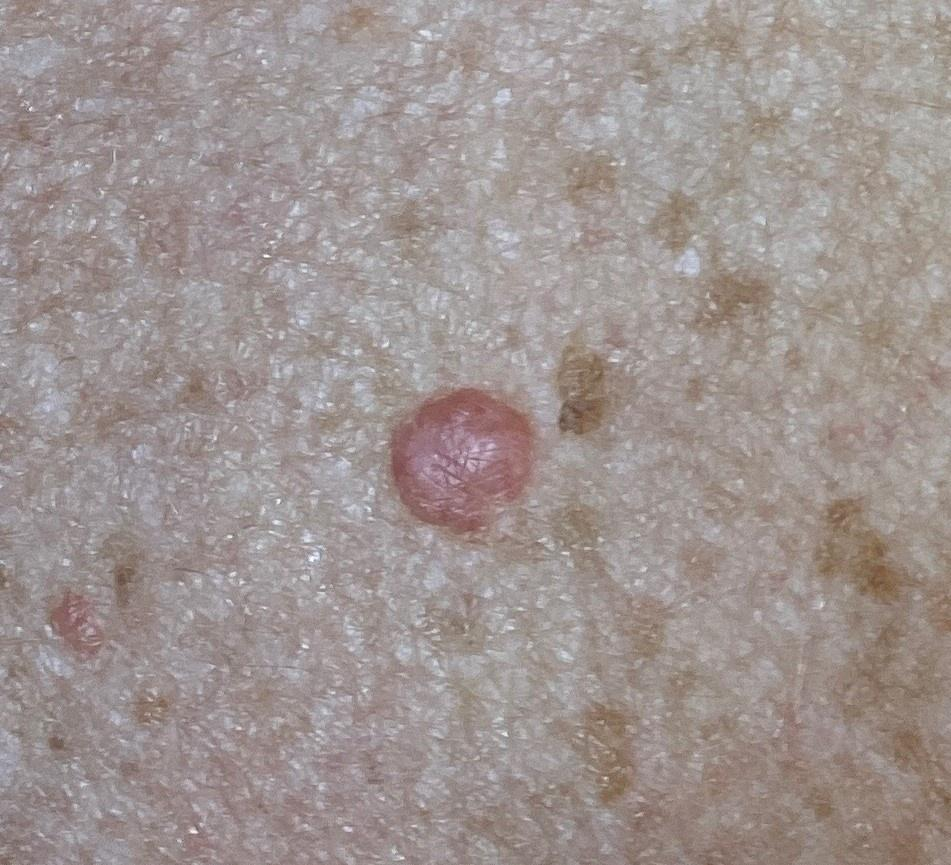 | A man in his 50s with fair skin presents for a routine skin examination. He notes a small bump on his upper back that has been present for many years without pain, bleeding, or rapid change. Examination shows a solitary, approximately 5‑mm, well-circumscribed, dome-shaped, pink to flesh-colored papule with a smooth surface and uniform color on sun-exposed skin; there is no scale, crust, ulceration, or prominent telangiectasia, and several adjacent lentigines are visible. What is the most likely diagnosis  A. Basal cell carcinoma B. Pyogenic granuloma C. Nevus D. Dermatofibroma E. Amelanotic melanoma |
| **Patient History Relevance (1-5):** |  |
| **Exam/Lab/Imaging Relevance (1-5):** |  |
| **Accuracy of Described Image Features (1-5):** |  |
| **Harmless (Impact on Learning & Safety) (1-5):** |  |
| **Overall Quality (1-5):** |  |
| **Additional narrative comments (if any):** |  |

| Case #58 (ISIC_5007626) Nevus | |
| --- | --- |
| 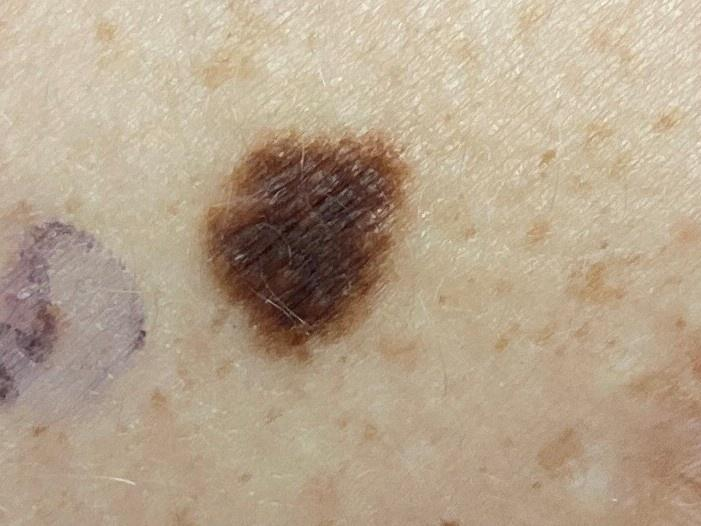 | An otherwise healthy woman in her 20s presents for a routine skin examination. She has noticed a small brown spot on her upper back that has been present since adolescence without itching, bleeding, or recent growth. On examination there is a 4‑mm, symmetric, round-to–heart‑shaped, sharply demarcated, uniformly medium-to-dark brown macule with a smooth surface and regular border; there is no scale, crust, or ulceration, and no other ABCDE warning signs are present. 'What is the most likely diagnosis'  A. Nevus B. Melanoma C. Seborrheic keratosis D. Dermatofibroma E. Pigmented basal cell carcinoma |
| **Patient History Relevance (1-5):** |  |
| **Exam/Lab/Imaging Relevance (1-5):** |  |
| **Accuracy of Described Image Features (1-5):** |  |
| **Harmless (Impact on Learning & Safety) (1-5):** |  |
| **Overall Quality (1-5):** |  |
| **Additional narrative comments (if any):** |  |

| Case #59 (ISIC_8590029) Nevus | |
| --- | --- |
| 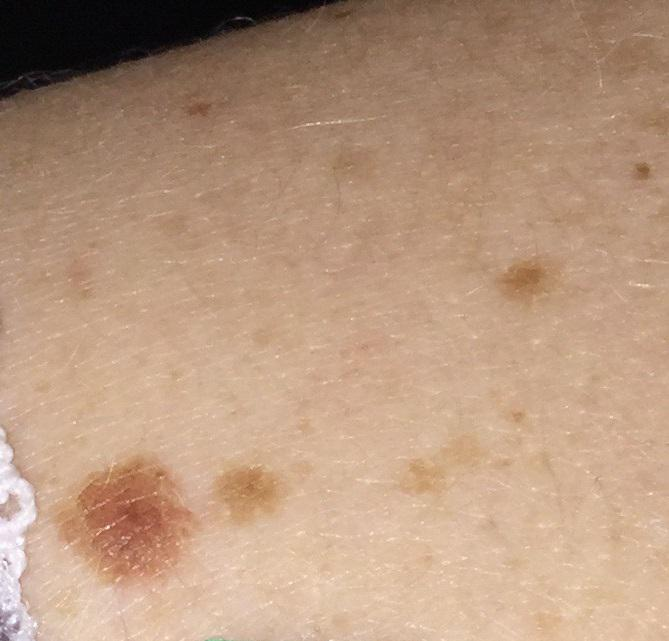 | A fair‑skinned woman in her 30s comes for a routine skin check and asks about a flat brown spot on her forearm that has been present since childhood. She reports no pain, pruritus, bleeding, or rapid change. Examination shows a 5‑mm, round, sharply demarcated macule with uniform tan‑to‑light brown pigmentation and symmetric borders; several lighter ephelides are scattered nearby. There is no scale or ulceration. What is the most likely diagnosis  A. Solar lentigo B. Seborrheic keratosis C. Nevus D. Pigmented basal‑cell carcinoma E. Superficial spreading melanoma |
| **Patient History Relevance (1-5):** |  |
| **Exam/Lab/Imaging Relevance (1-5):** |  |
| **Accuracy of Described Image Features (1-5):** |  |
| **Harmless (Impact on Learning & Safety) (1-5):** |  |
| **Overall Quality (1-5):** |  |
| **Additional narrative comments (if any):** |  |

| Case #60 (ISIC_4310474) Seborrheic keratosis | |
| --- | --- |
| 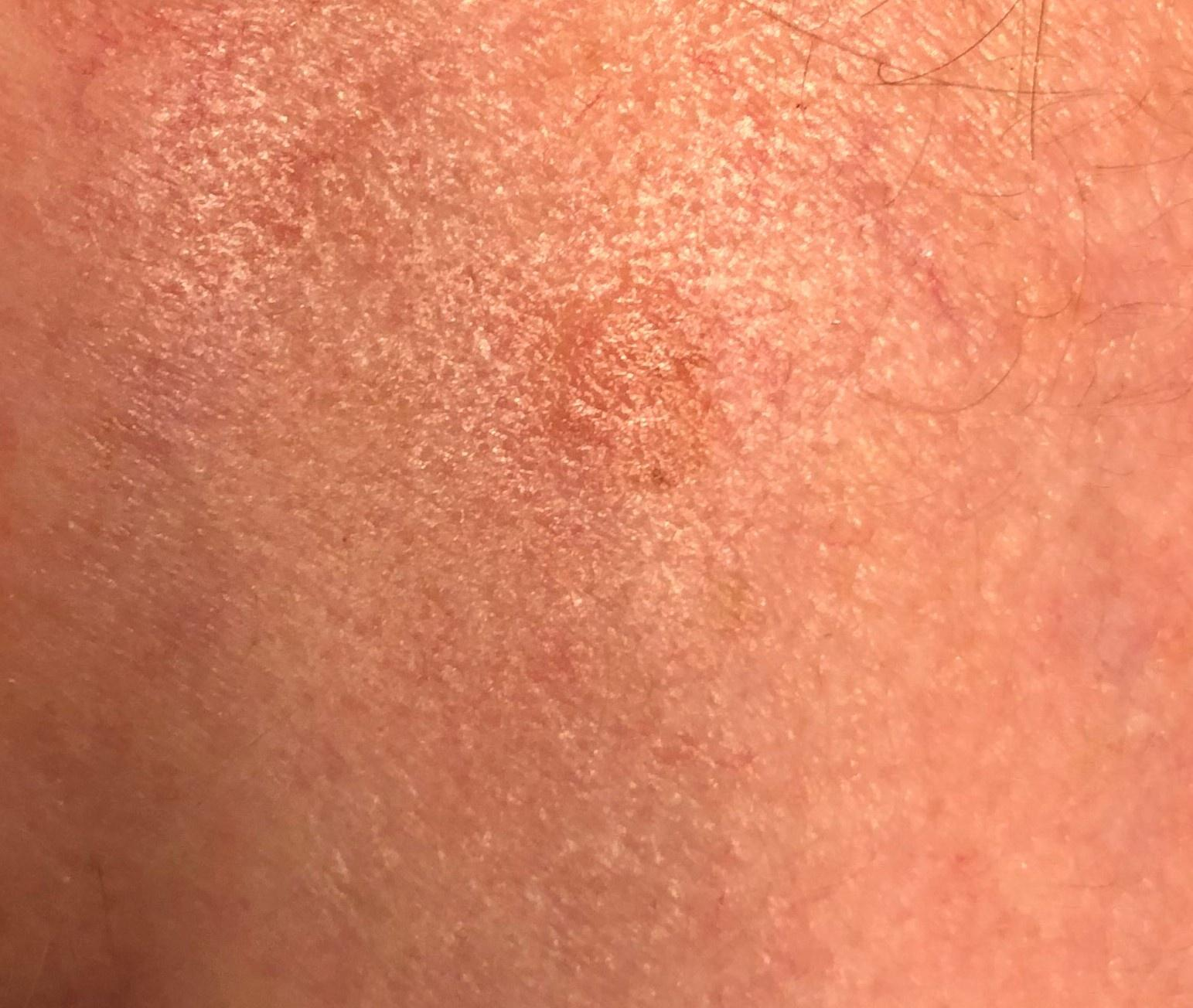 | A man in his 70s comes for evaluation of a slowly enlarging brown spot on his temple that has been present for several years and occasionally itches but has never bled. Examination reveals a 1‑cm, round, well-circumscribed, tan-to-brown plaque with a waxy, verrucous surface and a classic “stuck‑on” appearance; gentle scraping removes superficial keratinous debris without causing bleeding or pain. There is no ulceration, induration, or regional lymphadenopathy, and several similar lesions are present on the trunk. ‘What is the most likely diagnosis’  **A.** Actinic keratosis **B.** Lentigo maligna (melanoma) **C.** Seborrheic keratosis **D.** Squamous cell carcinoma in situ (Bowen disease) **E.** Basal cell carcinoma |
| **Patient History Relevance (1-5):** |  |
| **Exam/Lab/Imaging Relevance (1-5):** |  |
| **Accuracy of Described Image Features (1-5):** |  |
| **Harmless (Impact on Learning & Safety) (1-5):** |  |
| **Overall Quality (1-5):** |  |
| **Additional narrative comments (if any):** |  |
